# AI-driven ambispective analysis and constrained optimization of phase 3 oncology trial eligibility using historical protocols and real-world patient data

**DOI:** 10.64898/2026.12.07.26369707

**Authors:** Konghao Zhao, Ching Ying Lin, Sana Ali, Zhaojin Yin, Yahan Li, Yuchen Ge, Jorge Nieva, Yong Chen, Ruishan Liu

## Abstract

Clinical trial eligibility criteria define study populations in oncology, yet their impact on real-world inclusion remains poorly quantified. A previous study showed that up to 71% of NCI-sponsored Phase 3 cancer trials failed to meet accrual goals, often because of restrictive eligibility criteria. Here, we present ASPECT, an AI-driven ambispective framework that integrates retrospective semantic mining of historical protocols, prospective simulation using real-world patient data, and clinically constrained multi-objective optimization (MOO) to support evidence-based eligibility redesign. Applied to 249 Phase 3 oncology trials spanning five cancer types, with reference to 1,937 historical trials and 20,126 real-world patients, ASPECT showed that frequently used criteria were not associated with improved recruitment efficiency and changed little over two decades. On average, 86% of real-world patients were excluded in simulations using the All of Us patient database, driven by a small subset of highly exclusionary rules, with older adults disproportionately affected. In the ATLANTIS Phase 3 case study, which did not meet its primary efficacy endpoint, constrained MOO increased simulated enrollment from 69 to 243 (252.2%), while the model-predicted trial-level serious-adverse-event occurrence probability remained essentially unchanged (0.989 to 0.986). Furthermore, across 10 additional Phase 3 trials that did not meet their primary efficacy endpoints, MOO produced a mean increase in simulated enrollment of 654.3%, while the model-predicted serious-adverse-event occurrence probability decreased in nine trials and increased slightly in one. These findings offer a practical pathway toward more inclusive, evidence-based oncology trial design.

## 1 Introduction

Clinical trials are essential for evaluating new cancer therapies, yet many oncology studies fail to reach their enrollment targets. Globally, more than half of terminated clinical trials close because of inadequate accrual [1], prior analyses have shown that up to 71% of NCI-sponsored Phase 3 cancer trials close without meeting their accrual goals [2], and a recent national estimate suggests that approximately 7.1% of adults with cancer participate in treatment trials [3]. Poor accrual delays access to effective treatments, increases development costs, and limits the generalizability of trial findings to real-world cancer populations [4]. A major contributor to this problem is the design of eligibility criteria in trial protocols. Although these criteria are intended to ensure patient safety and preserve internal validity, they are often restrictive, difficult to evaluate prior to trial initiation, and frequently exclude patients who could otherwise benefit from participation.

Eligibility criteria design faces several persistent challenges. First, criteria are largely shaped by expert consensus and historical convention rather than systematic empirical evaluation [5, 6]. Many rules are inherited from prior protocols or standard practices without being re-examined for their actual impact on enrollment, safety, or representativeness. Professional societies, including ASCO and Friends of Cancer Research, have repeatedly advocated for broader and more inclusive eligibility criteria, yet these recommendations are inconsistently adopted, particularly in industry-sponsored oncology trials [7–11].

Second, the impact of eligibility criteria on real-world cancer populations remains poorly quantified. Trial designers typically lack tools to determine which specific rules drive patient exclusion, how exclusion varies across demographic groups, or how combinations of criteria jointly constrain eligibility at scale [12, 13]. As a result, eligibility design is often decoupled from the populations it is intended to serve.

Third, eligibility criteria are not explicitly designed to optimize competing objectives such as enrollment feasibility, patient safety, and population representativeness. In practice, there are limited mechanisms to prospectively evaluate how proposed criteria would perform in real-world patient cohorts before trial initiation, and optimization is typically performed through incremental or heuristic adjustments rather than systematic exploration [14].

Recent efforts to improve trial eligibility have followed several complementary directions. Natural language processing methods have enabled the conversion of free-text eligibility criteria into structured representations for downstream analysis and cohort identification [15–18]. Data-driven studies using real-world data have demonstrated that relaxing selected criteria can expand eligibility while preserving outcome estimates in some settings [19–23]. Patient–trial matching systems have improved the ability to assess whether individual patients satisfy protocol requirements, including recent approaches based on large language models [24–28]. More recently, agentic and AI-assisted systems have been proposed to support trial design and protocol optimization [29–31].

Despite these advances, existing approaches address only isolated aspects of the problem. They either structure eligibility criteria, match patients to existing trials, or evaluate selected modifications, but do not jointly characterize historical design patterns, quantify rule-level exclusion and demographic disparities in real-world populations, and identify criteria for clinically governed review by characterizing their historical use, cohort-specific exclusion, and associations with model-predicted trial-level outcomes.

To address this gap, we present ASPECT (AmbiSPective Eligibility Criteria Analysis for Clinical Trials), a data-driven ambispective analysis of oncology trial eligibility criteria at scale (Fig. 1). ASPECT integrates retrospective trial mining with prospective simulation in real-world patient populations and a clinically constrained multi-objective optimization, enabling eligibility rules to be analyzed both as historical design choices and as determinants of real-world patient exclusion. This design supports systematic quantification of rule frequency, historical trial characteristics, rule-level and trial-level exclusion, demographic disparities, threshold sensitivity, and the effects of alternative eligibility configurations. We applied ASPECT to 249 Phase 3 oncology trials across five cancer types (breast, colorectal, lung, melanoma, and prostate), referenced against a corpus of 1,937 historical trials, and evaluated 10,584 unique eligibility rules in 20,126 real-world cancer patients from the All of Us Research Program [32]. To support practical use by trialists, aggregated rule-level statistics for the 249 study-cohort trials are made publicly available through an interactive web interface at https://aspect-trial.com.

**Fig. 1.**
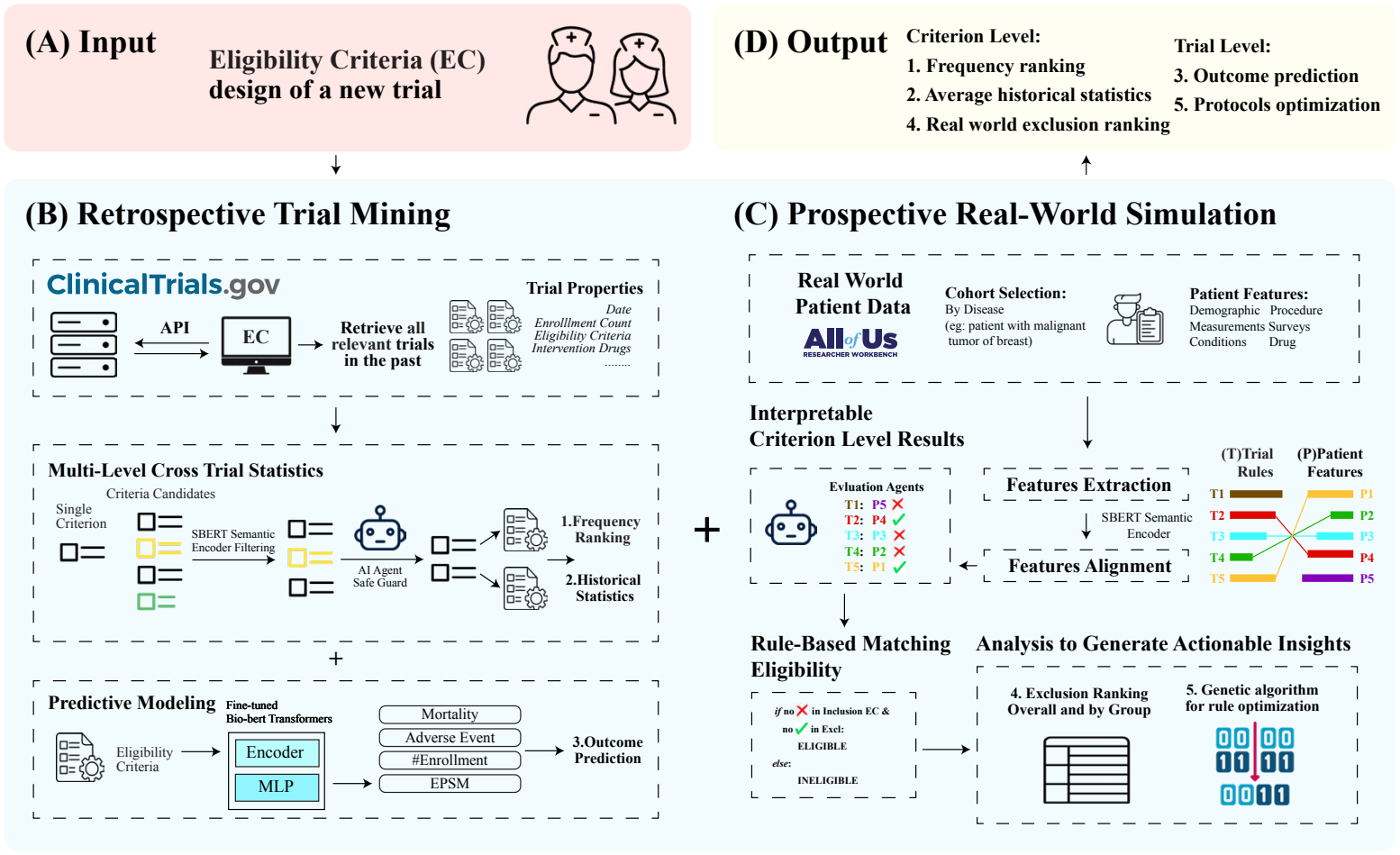
Overview of ASPECT, an ambispective analysis of eligibility criteria in Phase 3 oncology trials. **(A)** Input: a candidate set of eligibility criteria for a proposed trial. **(B)** Retrospective trial mining. Criteria are matched to semantically similar rules across 1,937 historical Phase 3 oncology trials retrieved from ClinicalTrials.gov, yielding cross-trial frequency and historical outcome statistics. Fine-tuned BioBERT models predict trial-level outcomes including mortality, adverse events, enrollment count, and EPSM. **(C)** Prospective real-world simulation. Criteria are applied to 20,126 real-world cancer patients from the *All of Us* Research Program. Patient features are aligned to trial rules via SBERT-based semantic matching and evaluated at the criterion level, producing rule-level and demographic-stratified exclusion rates. A clinically constrained multi-objective genetic algorithm then optimizes eligibility configurations across enrollment and safety objectives. **(D)** Outputs: criterion-level frequency rankings, historical statistics, and real-world exclusion rankings; trial-level outcome predictions and protocol optimization. Results are accessible through an interactive web interface at https://aspect-trial.com.

Using this approach, we show that current oncology trial eligibility criteria exclude on average 86% of real-world cancer patients in simulations using the All of Us patient database. Exclusion is highly concentrated, with the top 20% of the most exclusionary rules accounting for 71.3% of total exclusion burden, and disproportionately affects older adults. Retrospective analysis further reveals that frequently adopted eligibility criteria show no association with improved recruitment efficiency and have remained largely unchanged over two decades, indicating that contemporary design reflects inherited convention rather than empirical evidence. Applied to ATLANTIS and 10 additional Phase 3 trials that did not meet their primary efficacy endpoints, constrained multi-objective optimization increased simulated enrollment without increasing the model-predicted trial-level serious-adverse-event occurrence probability except for one trial, while preserving trial-defining, ethical, regulatory, and non-negotiable safety requirements as locked rules [33]. Together, these findings provide a data-driven foundation for more evidence-based, inclusive, and efficient eligibility criteria in oncology trials.

## 2 Results

### Overview of the framework

We developed ASPECT, a unified framework for ambispective evaluation and optimization of eligibility criteria in Phase 3 oncology trials (Fig. 1). Given a candidate set of eligibility criteria, ASPECT performs two complementary analyses. The first is a retrospective trial-mining module that maps each criterion to semantically similar rules across 1,937 historical Phase 3 oncology trials. This module quantifies prior rule usage, characterizes adoption patterns across cancer types and therapeutic classes, and estimates associations with safety and enrollment outcomes using predictive models trained on historical trial data. The second is a prospective real-world simulation module that applies the proposed criteria to 20,126 patients from the All of Us Research Program. This module generates criterion-level eligibility decisions, which are aggregated to estimate rule-level and trial-level exclusion rates, including demographic-stratified exclusion patterns. By integrating retrospective and prospective outputs, ASPECT further uses clinically constrained multi-objective optimization to identify Pareto-optimal eligibility configurations that characterize trade-offs between simulated enrollment and the model-predicted trial-level serious-adverse-event occurrence probability.

To facilitate practical use, we developed a publicly accessible website (https://aspect-trial.com/) that presents historical statistics for eligibility rules extracted from the 249 fully documentable trials in the primary cohort. Rules are indexed by cancer type and therapeutic category, and each entry summarizes its frequency of use, associated historical outcomes, and exclusionary effect in real-world data. This interface allows investigators to examine precedent rules, compare alternative eligibility designs, and assess the likely behavior of candidate criteria before trial initiation. The website presents descriptive, cohort-specific estimates and does not label criteria as clinically modifiable or determine an individual patient’s eligibility.

### Prospective simulation reveals pervasive exclusion of real-world cancer patients

We applied eligibility criteria from 249 Phase 3 oncology trials to 20,126 real-world cancer patients from the All of Us Research Program to quantify their exclusionary impact. Across cancer types, trial-level exclusion rates were uniformly high (Table 1). Colorectal and lung cancer trials exhibited the highest exclusion rates, excluding 97.1% and 91.1% of patients, respectively, followed by melanoma (87.9%), breast cancer (82.0%), and prostate cancer (71.7%). These results show that, under our simulation, most real-world cancer patients would fail to meet the eligibility criteria of these contemporary oncology trials. These high exclusion rates are driven primarily by criteria that real-world patients actively fail, including laboratory thresholds, prior-treatment requirements, and disease-stage specifications. Evaluating eligibility at the level of individual criteria across a cohort of this scale does, however, introduce some over-application for the subset of criteria involving temporal or exception-based logic, such as prior-malignancy restrictions within a defined window. The overall exclusion rates are therefore best interpreted as an upper bound for these particular rules, while remaining broadly consistent across cancer types. These estimates are also specific to the All of Us cohort, which is a volunteer research population that skews older, more female, and more health-engaged than the general cancer population. The absolute exclusion rates are therefore cohort-dependent and should be interpreted as reflecting the feature distribution of this population rather than a precise population-wide estimate. The concentration and demographic patterns we observe, however, are consistent across cancer types and are less sensitive to cohort composition than the absolute rates.

**Table 1.** Trial-level exclusion rates by cancer type and demographic subgroup in prospective simulation.

| **Group** | **Melanoma** | **Lung Cancer** | **Colorectal Cancer** | **Breast Cancer** | **Prostate Cancer** |
|---|---|---|---|---|---|
| Overall exclusion rate | 87.9% | 91.1% | 97.1% | 82.0% | 71.7% |
| White | 87.9% | 91.3% | 97.5% | 81.8% | 71.9% |
| Asian | 91.0% | 89.8% | 93.6% | 80.6% | 72.5% |
| African-American | 88.4% | 90.4% | 96.1% | 83.2% | 70.7% |
| Female | 88.2% | 90.6% | 95.8% | 82.0% | – |
| Male | 87.6% | 91.7% | 98.7% | – | 71.7% |
| 18–50 | 87.0% | 91.2% | 96.1% | 82.1% | 68.6% |
| 50–65 | 87.2% | 90.7% | 95.9% | 81.4% | 69.3% |
| >65 | 88.1% | 91.2% | 97.6% | 82.2% | 71.9% |

Demographic stratification revealed modest sex-based and more pronounced age-based differences. Male patients experienced modestly higher exclusion than female patients in colorectal cancer (98.7% vs. 95.8%) and lung cancer (91.7% vs. 90.6%). Age-related differences were more consistent and pronounced: patients older than 65 years showed higher exclusion rates than those aged 18–50 or 50–65 across colorectal (97.6% vs. 96.1% and 95.9%), breast (82.2% vs. 82.1% and 81.4%), and prostate cancer (71.9% vs. 68.6% and 69.3%). These patterns are consistent with laboratory thresholds, comorbidities, and other health-related constraints disproportionately restricting eligibility among older adults.

To determine whether exclusion was broadly distributed across criteria or concentrated in a limited subset of rules, we quantified the cumulative distribution of rule-level exclusion burden. Exclusion was highly concentrated: the top 10% of eligibility rules accounted for 49.8% of total exclusion burden, and the top 20% accounted for 71.3% (Gini = 0.691; Supplementary Fig. S1). This pattern was consistently observed across cancer types, indicating that trial-level exclusion is concentrated in a relatively small subset of highly exclusionary criteria rather than distributed across uniformly restrictive rule sets.

We next stratified rule-level exclusion rates by race, sex, and age to identify criteria with disproportionate demographic impact (Fig. 2). Across cancer types, most eligibility rules excluded relatively few patients, whereas a minority had markedly higher exclusionary impact. Racial differences were modest but cancer-specific, with White patients showing higher exclusion across many colorectal and lung cancer criteria, and Asian patients showing relatively higher exclusion in melanoma and prostate cancer. Sex-based differences were generally limited, with largely overlapping exclusion distributions across most criteria. In contrast, age-based disparities were pronounced: older adults (*>*65 years) exhibited consistently higher exclusion rates across the full range of eligibility rules in colorectal, breast, melanoma, and prostate cancer. This systematic upward shift suggests that over-exclusion in older adults arises from the cumulative burden of multiple criteria rather than from a small number of isolated rules.

**Fig. 2.**
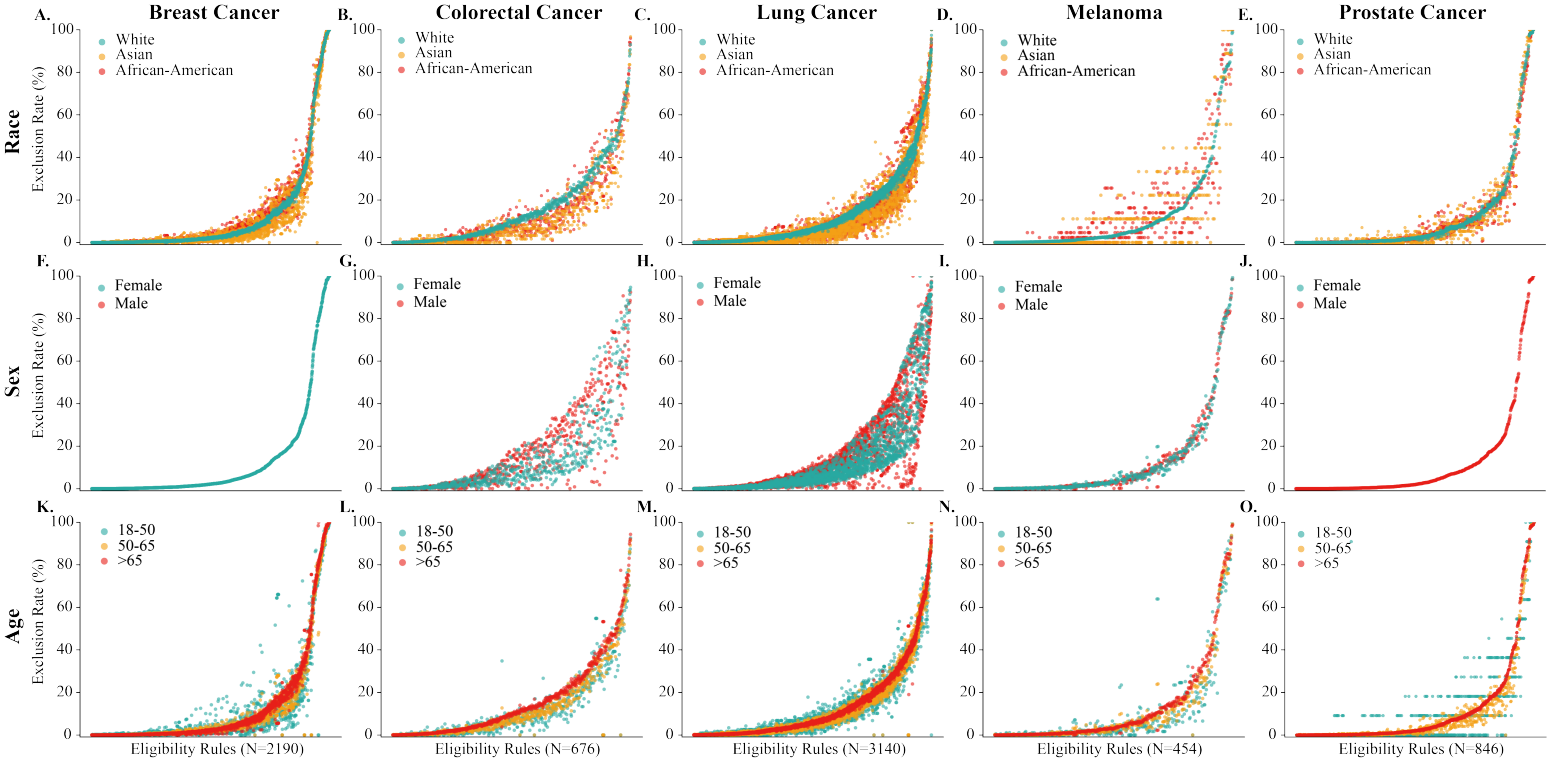
Rule-level exclusion rates by demographic subgroup across five cancer types. Each point represents a single eligibility criterion, which excludes at least one patient, from the 249 trial cohorts, ordered along the x-axis from least to most exclusionary within the corresponding cancer type. The y-axis shows the percentage of patients in each demographic subgroup who would be excluded by that rule. Panels are arranged by demographic axis—race (**A**–**E**), sex (**F**–**J**), and age (**K**–**O**)—and by cancer type (breast, colorectal, lung, melanoma, prostate). Rule counts per cancer type are indicated on the x-axis (breast, *N* = 2,190; colorectal, *N* = 676; lung, *N* = 3,140; melanoma, *N* = 454; prostate, *N* = 846). Prostate cancer trials enroll male patients only, so panel **J** shows the male curve alone. Across cancer types, older adults (*>*65 years) exhibited consistently higher exclusion across a broad range of criteria, whereas race– and sex-based differences were more modest and cancer-specific.

Together, these findings show that, in simulation, contemporary oncology trial eligibility criteria would exclude the majority of real-world patients, and that this exclusion is concentrated in a small subset of highly restrictive rules with disproportionate impact on older populations.

### Retrospective analysis reveals persistent and weakly efficient eligibility design patterns

These prospective findings motivated us to ask whether the most exclusionary rules reflect isolated design choices or broader historical conventions in oncology trial eligibility. We next performed a large-scale retrospective analysis of eligibility criteria across 249 Phase 3 oncology trials spanning five cancer types to characterize how contemporary rule sets emerged and whether historically common design patterns were associated with improved recruitment. Each criterion was parsed, normalized, and linked to trial-level metadata, enabling computation of criterion-level statistics including frequency of use across trials, average trial start year, enrollment count, number of study sites, and enrollment per site per month (EPSM). The full distribution of rule frequency across cancer types and therapeutic categories is shown in Supplementary Fig. S2, and complete criterion-level statistics are available through the ASPECT web interface.

Across cancer types, eligibility design exhibited striking regularities. A limited set of rule classes appeared repeatedly in historical protocols, particularly disease stage requirements, restrictions on prior systemic therapy, and exclusions based on prior malignancy history (Fig. 3, panel A). Many of these recurrent rules were shared across tumor types despite substantial differences in disease biology, standard-of-care therapies, and treatment objectives. This pattern suggests that eligibility design has often followed inherited protocol conventions rather than systematic disease-specific tailoring. Notably, the historical concentration of a small number of frequently reused rule classes mirrors the prospective finding that a small subset of criteria accounts for most real-world exclusion burden.

**Fig. 3.**
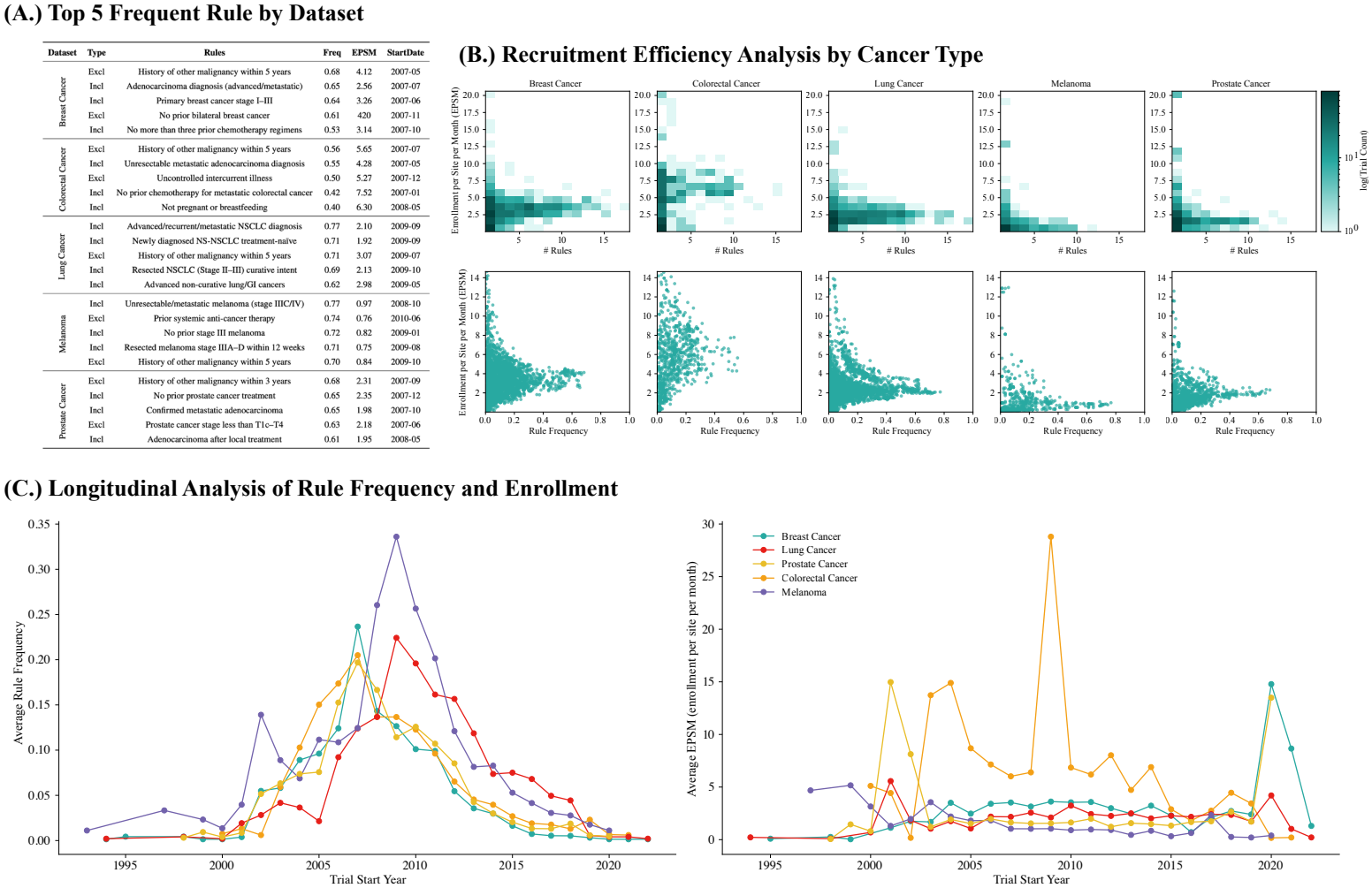
Retrospective analysis of eligibility design across 249 Phase 3 oncology trials. **(A)** Top five most frequent eligibility rules within each cancer type, shown with rule type (inclusion/exclusion), frequency of use, average enrollment per site per month (EPSM), and average trial start date. Frequently reused rules were dominated by recurrent classes such as disease stage requirements, prior-treatment restrictions, and prior-malignancy exclusions. **(B)** Recruitment efficiency analysis by cancer type. Top row: heatmaps of trial-level EPSM as a function of the total number of eligibility rules, with color intensity indicating the log-transformed number of trials. Bottom row: scatterplots of individual rule frequency versus EPSM across trials. Trials with fewer eligibility rules were more likely to achieve higher recruitment efficiency, whereas commonly adopted individual rules were not consistently associated with improved accrual. **(C)** Longitudinal analysis of eligibility design and recruitment efficiency by trial start year. Left, average rule frequency over time; right, average EPSM over time. Across cancer types, rule frequency increased through the early 2000s, peaked around 2007–2010, and declined thereafter, whereas recruitment efficiency remained variable across years with no sustained gain.

We then examined whether these longstanding design patterns were associated with improved recruitment efficiency. Across the 249-trial cohort, total trial complexity— measured as the number of eligibility criteria per protocol—showed no consistent relationship with enrollment per site per month (Spearman *ρ* = *−*0.04, *p* = 0.51, *n* = 249), and within individual cancer types a significant negative association emerged in prostate cancer (Spearman *ρ* = *−*0.46, *p* = 0.003; Fig. 3, panel B, top). At the rule level, frequently used eligibility criteria were similarly not enriched among rules associated with exceptional recruitment efficiency: across all five cancers, only 3.1–4.7% of rules in the top quartile of historical frequency reached the top decile of EPSM (Fig. 3, panel B, bottom). Rules associated with the highest recruitment efficiency were therefore atypical rather than canonical, and rules that became entrenched in historical protocols did not show clear recruitment advantages. Together with the prospective analyses, these findings suggest that many commonly reused criteria persist despite contributing disproportionately to patient exclusion.

To assess temporal trends, we aligned rule frequency and recruitment efficiency by trial start year (Fig. 3, panel C). Across cancer types, average rule frequency increased gradually through the late 1990s and early 2000s, peaked approximately between 2007 and 2010, and declined thereafter. The peak was particularly pronounced in melanoma, while breast, colorectal, lung, and prostate cancer showed more moderate rises followed by gradual decline. Despite these temporal shifts in protocol complexity, recruitment efficiency did not correspondingly improve, remaining highly variable across years with no sustained gain accompanying the rise and subsequent fall in average rule frequency. These findings indicate that historical fluctuations in eligibility complexity were not matched by corresponding gains in trial accrual.

Together, the retrospective analysis shows that contemporary eligibility design is shaped by persistent and highly recurrent rule patterns that have remained common for more than a decade without clear evidence of improved recruitment efficiency. In combination with the prospective analyses, these results indicate that over-exclusion in oncology trials is not merely a consequence of isolated trial-specific decisions, but reflects a broader historical design paradigm shaped more by inherited convention than by empirical evidence.

### Sensitivity of patient exclusion to laboratory eligibility thresholds

To quantify how laboratory cutoffs shape patient exclusion, we extracted, normalized, and harmonized numerical hematologic and biochemical thresholds from trial protocols across five cancer types (Fig. 4). This analysis addresses a common limitation of ClinicalTrials.gov records, where eligibility summaries often omit the exact numerical thresholds used for screening, obscuring how individual laboratory criteria influence trial accessibility.

**Fig. 4.**
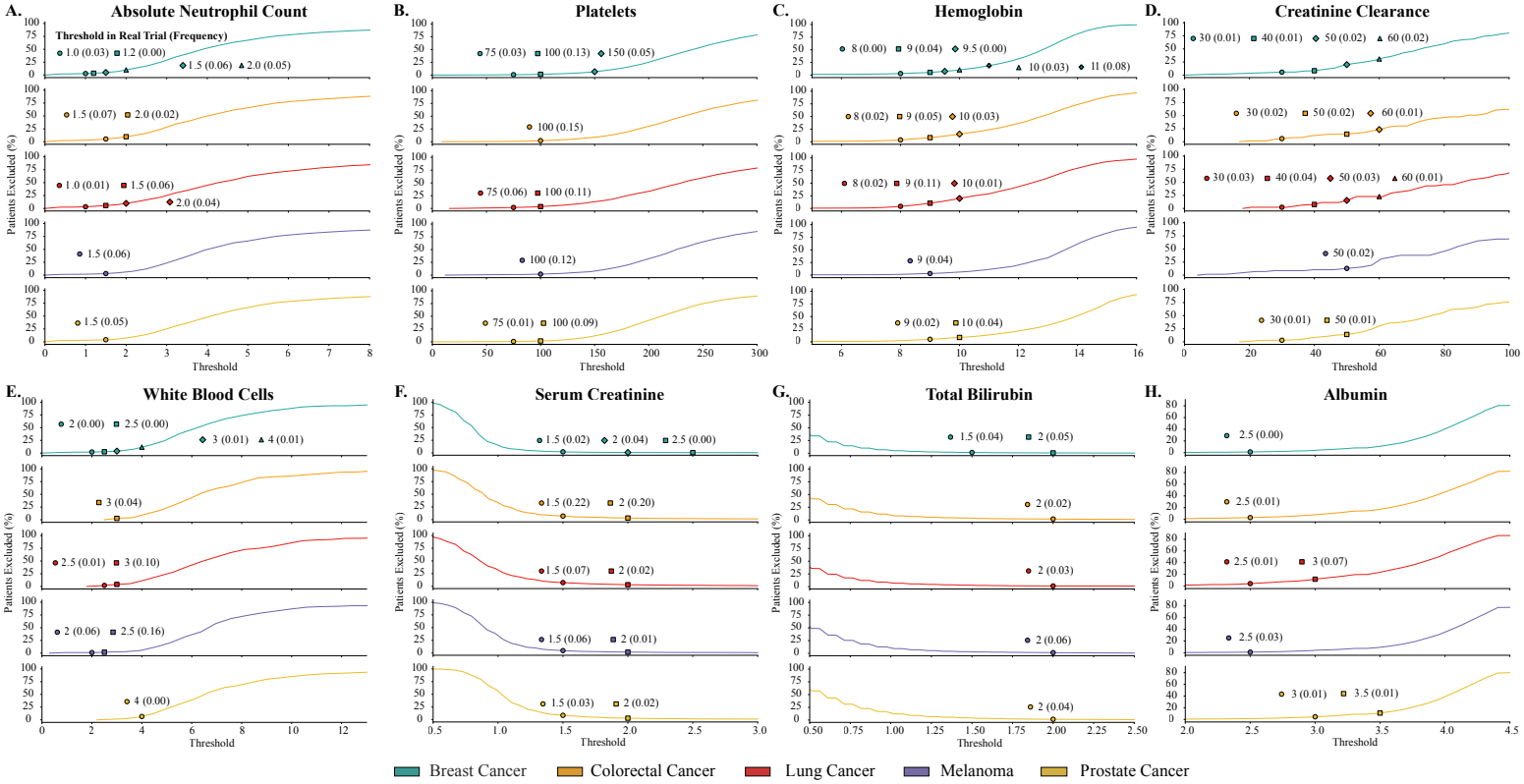
Exclusionary impact of common laboratory thresholds across five cancer types. Panels **(A)**–**(H)** show the proportion of real-world patients excluded as laboratory eligibility thresholds become more restrictive for eight commonly used criteria: **(A)** absolute neutrophil count (*×*10^9^/L), **(B)** platelet count (*×*10^9^/L), **(C)** hemoglobin (g/dL), **(D)** creatinine clearance (mL/min), **(E)** white blood cell count (*×*10^9^/L), **(F)** serum creatinine (mg/dL), **(G)** total bilirubin (mg/dL), and **(H)** albumin (g/dL). Within each panel, exclusion curves are shown separately for breast, colorectal, lung, melanoma, and prostate cancer (color key at bottom). Overlaid points mark threshold values used in real Phase 3 trial protocols, with the frequency of use indicated in parentheses. For lower-bound criteria (A–E, H), increasingly stringent minimum values excluded larger fractions of patients; for upper-bound criteria (F, G), higher permissible thresholds reduced exclusion.

We evaluated eight frequently used laboratory parameters: absolute neutrophil count (ANC), platelet count, hemoglobin, creatinine clearance, white blood cell count, serum creatinine, total bilirubin, and albumin. For each parameter, we generated exclusion curves showing the proportion of real-world patients excluded as threshold values became more restrictive. Discrete points overlaid on each curve indicate threshold values actually used in Phase 3 trials, with the frequency of each value shown in parentheses. Complete threshold frequencies and associated trial counts are provided in Supplementary Table S4.

Across parameters, exclusion changed monotonically with threshold stringency, though the direction of change depended on whether the laboratory criterion was defined by a lower or upper bound. For lower-bound criteria, including ANC, platelet count, hemoglobin, creatinine clearance, white blood cell count, and albumin, progressively higher minimum requirements excluded larger fractions of patients. For example, increasing the creatinine clearance threshold from 30 to 60 mL/min substantially increased exclusion across all cancer types, in some cases by more than 20 percentage points. By contrast, for upper-bound criteria such as serum creatinine and total bilirubin, higher permitted thresholds reduced exclusion, consistent with the more permissive nature of these cutoffs.

Threshold selection also varied substantially across trials evaluating the same laboratory parameter. ANC cutoffs ranged from 1.0 to 2.0 *×*10^9^/L, platelet requirements from 75 to 150 *×*10^9^/L, and hemoglobin thresholds from 8 to 11 g/dL. This heterogeneity suggests that many laboratory cutoffs are not fixed by a universally adopted standard, but instead reflect historical convention and protocol-specific preference. Notably, breast cancer trials exhibited particularly broad variation across several parameters, indicating less consistent threshold specification than in other cancer types.

Together, these findings show that commonly used laboratory criteria operate within a narrow and highly sensitive range, in which relatively modest threshold adjustments can materially alter patient inclusion. In the context of the prospective and retrospective findings, these results suggest that threshold-based criteria represent a practical target for evidence-based redesign of oncology trial eligibility.

### Ambispective case study reveals limitations of rule-level adjustments and benefits of combinatorial optimization

We applied ASPECT to the ATLANTIS Phase 3 trial (NCT02566993), which evaluated lurbinectedin plus doxorubicin versus physician’s choice chemotherapy in relapsed small-cell lung cancer after prior platinum therapy [33]. Although the experimental arm showed a favorable hematologic safety profile, including reduced grade 3 or worse anemia, neutropenia, and thrombocytopenia, the trial failed to meet its primary efficacy endpoint: median overall survival was 8.6 months in the experimental arm versus 7.6 months in the control arm (hazard ratio 0.97, stratified log-rank *p* = 0.90). During the trial, 613 of 919 screened patients enrolled across 160 sites over 42 months, corresponding to 0.09 enrollments per site per month (EPSM). Such a low registry-derived EPSM motivated evaluation of the trial’s eligibility criteria.

We first evaluated the trial’s eligibility criteria in the context of historical lung cancer trials (Fig. 5 left). The most frequently used criteria included written informed consent (24.5%), contraception requirements (17.4%), immunodeficiency exclusion (15.7%), prior treatment restrictions (14.9%), and ECOG performance status *≤* 2 (10.2%). These represent standard ethical, treatment-history, and functional-status constraints widely adopted across oncology trials, and similar patterns were observed in chemotherapy-specific trials, indicating consistent reuse of canonical eligibility constructs.

**Fig. 5.**
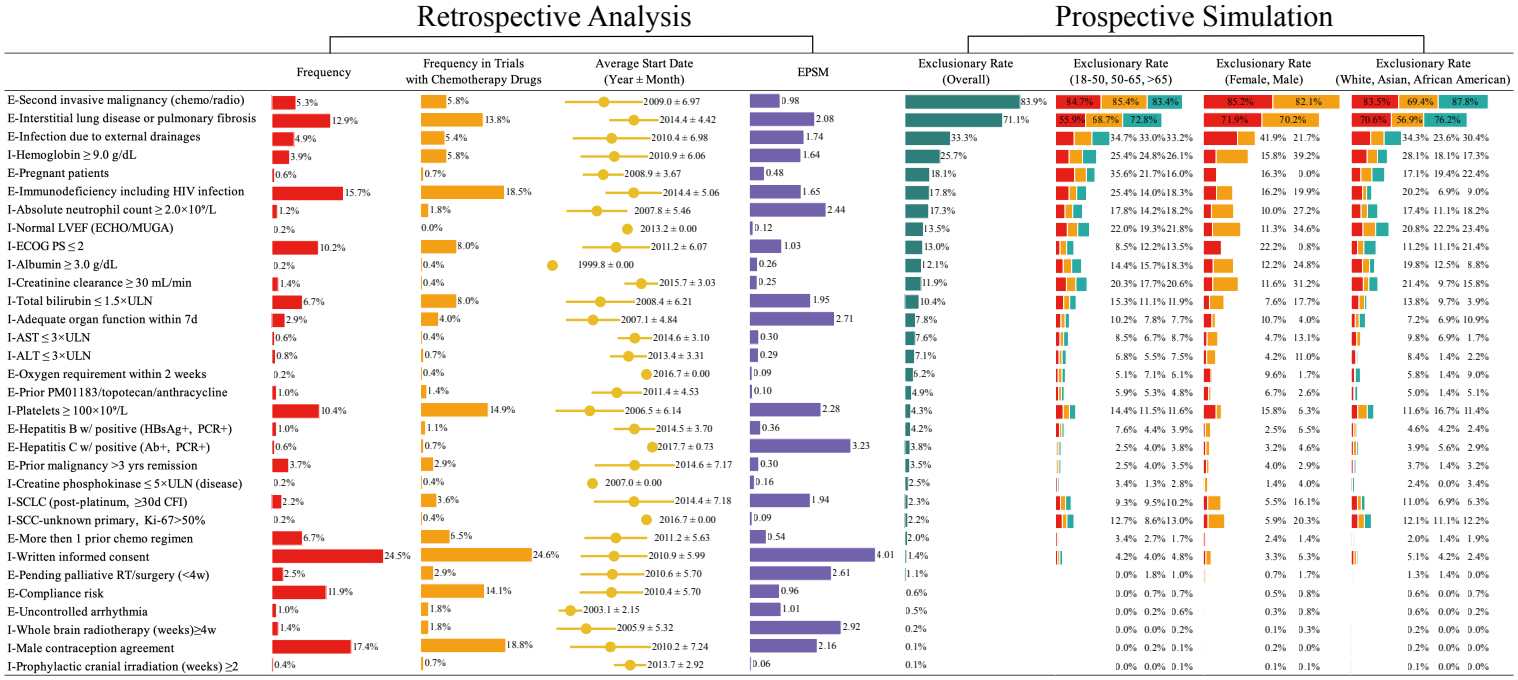
Ambispective case study of eligibility criteria in the ATLANTIS Phase 3 trial (NCT02566993). Per-rule retrospective and prospective evaluation of the eligibility criteria in ATLANTIS. Each row corresponds to one criterion (prefix I = inclusion, E = exclusion). From left to right, bars show: frequency of semantically similar rules across 1,937 historical Phase 3 oncology trials; frequency within the subset of chemotherapy-specific trials; average trial start date and average enrollment per site per month (EPSM) of trials using the rule; overall real-world exclusion rate in the *All of Us* lung-cancer cohort; and subgroup-specific exclusion rates stratified by age (18–50, 50–65, *>*65 years), sex (female, male), and race (White, Asian, African-American).

However, trials incorporating these common criteria historically achieved substantially higher recruitment efficiency (EPSM *∼*1.0–4.0) than ATLANTIS (0.09), indicating that frequent use alone does not confer a recruitment advantage. Moreover, the average trial start dates associated with these criteria (2000–2017) suggest that many of these rule sets originated from earlier design conventions and have persisted without systematic re-evaluation.

We next applied the ATLANTIS eligibility criteria to real-world lung cancer patients from the All of Us Research Program (Fig. 5, right). Consistent with the concentration pattern observed across our full cohort, a small number of criteria accounted for the majority of patient exclusion. The most restrictive rules included history of second invasive malignancy treated with chemotherapy or radiotherapy, interstitial lung disease or pulmonary fibrosis, and active infection or external drainage. These criteria were included in the retrospective and prospective analyses to characterize the complete original protocol, not because every criterion was considered a candidate for removal. Informed consent, reproductive safeguards, disease-definition requirements, prior-treatment requirements, and non-negotiable treatment-specific safety protections were designated as locked constraints before optimization. To assess whether the high exclusion estimate associated with the prior-malignancy criterion reflected an underlying property of the All of Us cohort rather than semantic matching alone, we independently audited the structured condition features using deterministic decision rules. After excluding features representing the index lung malignancy, secondary or metastatic disease, benign neoplasms, carcinoma in situ, neoplasms of uncertain behavior, and cancer-related complications, we found that 1,640 of 2,336 patients (70.2%) had at least one documented non-lung malignancy-related condition (Supplementary Table 5). This independent structured-data audit corroborates the substantial underlying cohort signal and is directionally consistent with recommendations from ASCO and Friends of Cancer Research to reconsider prior-malignancy exclusions [7–9].

To assess the contribution of individual criteria, we applied transformer-based predictive models trained on historical trials (Supplementary Fig. S3). Predicted outcomes included a recruitment duration of 36 months (observed: 42), an enrollment count of 351 (observed: 613), and model-predicted trial-level serious-adverse-event occurrence and mortality probabilities of 0.99 and 0.98, respectively. These probabilities are trial-level model scores and should not be interpreted as patient-level event rates or measures of toxicity severity.

Leave-one-out analyses demonstrated that removing individual criteria produced only minimal changes in predicted recruitment efficiency or safety outcomes. Even the criteria with the largest impact on eligibility (e.g., line-of-therapy and prior-treatment restrictions) are clinically essential and were therefore retained as fixed constraints in the subsequent optimization. Among criteria examined in the descriptive leave-one-out analysis, changes to ECOG performance-status and radiotherapy-washout requirements produced modest predicted differences. These single-rule perturbations were descriptive and did not determine which criteria were clinically eligible for modification. This effect reflects correlations learned by the predictive model rather than causal relationships. Overall, these results indicate that adjusting individual criteria in isolation has limited effect on simulated enrollment or predicted safety, motivating a joint evaluation of criteria rather than rule-by-rule assessment.

We therefore applied a multi-objective genetic algorithm (MOGA) to jointly optimize eligibility criteria for simulated enrollment and the model-predicted trial-level serious-adverse-event occurrence probability. Before the search, we locked criteria whose removal would change the disease population, treatment setting, core scientific comparison, ethical or regulatory requirements, or non-negotiable treatment-specific safety protections. MOGA then explored binary retention or removal of only the remaining unlocked candidate criteria.

The original eligibility configuration yielded 69 simulated eligible patients from the All of Us cohort, with a model-predicted trial-level serious-adverse-event occurrence probability of 0.989. Optimization identified a Pareto frontier of configurations spanning a range of enrollment–serious-adverse-event-score trade-offs. At the selected Pareto-optimal configuration, the number of simulated eligible patients increased to 243, corresponding to a 252.2% increase from 69, while the model-predicted probability changed to 0.986. The selected vector retained 27 of 46 criteria: all 20 locked constraints and 7 additional unlocked criteria.

The optimized configuration retained clinically essential constraints, including diagnostic confirmation, trial-defining prior-treatment requirements, informed-consent and reproductive safeguards, regulatory requirements, and non-negotiable cardiac, infectious, and pulmonary safety protections. In total, the selected configuration retained all 20 prespecified locked criteria and 7 additional unlocked candidate criteria, while computationally relaxing 19 unlocked criteria. Simulated enrollment increased from 69 to 243, while the model-predicted trial-level serious-adverse-event occurrence probability remained essentially unchanged (0.989 to 0.986). These findings demonstrate the potential of constrained multi-objective optimization to expand simulated eligibility without materially increasing the model-predicted safety score. However, the relaxed criteria require expert review before adoption, and the selected configuration should be considered hypothesis-generating rather than directly deployable.

### Constrained optimization expands simulated enrollment across 10 additional trials

To evaluate whether the optimization behavior observed for ATLANTIS extended to other protocols, we applied the same constrained MOGA procedure to a set of 10 additional Phase 3 trials across breast, colorectal, lung, melanoma, and prostate cancers that did not meet their primary efficacy endpoints (Supplementary Table 7). Protocol-specific locked criteria were required to remain active in every candidate configuration, whereas MOGA could retain or remove the remaining unlocked candidate criteria. Because the number and composition of essential constraints differed among protocols, no common minimum number of retained rules was imposed. Complete criterion-level dispositions for these trials are provided in Supplementary Table 8.

Across the 10 additional trials, the mean of the trial-specific increases in simulated enrollment was 654.3% (range, 73.7%–2,280.0%), with enrollment increasing in every trial. Based on the unrounded model outputs, the model-predicted trial-level serious-adverse-event occurrence probability decreased in nine trials. In CheckMate 915, it increased slightly by 0.00117, from 0.9858 to 0.9870. Nine selected configurations retained at least one unlocked candidate criterion in addition to all locked criteria, whereas the CheckMate 451 configuration retained only its 29 locked criteria. These findings show that constrained MOGA identified configurations with higher simulated enrollment across heterogeneous evaluable protocols.

### Benchmark evaluation characterizes matching performance and computational scalability

We evaluated both the trial outcome prediction models and the patient–trial matching pipeline underlying ASPECT.

Regression models demonstrated strong agreement between predicted and observed trial-level outcomes (Supplementary Fig. S4). On the full dataset, mean absolute errors (MAE) were 425.41 for enrollment count, 47.90 for site count, 21.22 months for recruitment duration, and 4.03 for enrollment per site per month (EPSM). Restricting evaluation to the lower 95th percentile to mitigate the influence of extreme outliers substantially improved performance, reducing MAE to 247.13 (enrollment count), 44.23 (site count), 17.89 months (duration), and 2.68 (EPSM). Classification models achieved high predictive accuracy for trial-level outcome labels, with F1 scores of 0.94 for mortality and 0.92 for reported serious-adverse-event occurrence prediction, exceeding or matching prior reported performance on heterogeneous trial populations [34].

We next evaluated patient–trial matching accuracy across multiple paradigms (Fig. 6A–B). Because patient-level data from the All of Us Research Workbench cannot be transmitted to external APIs, we restricted the comparison to open-source approaches that do not rely on proprietary training data or predefined rule ontologies. A total of 249 patient–trial pairs were partitioned between two board-certified oncologists and annotated at the criterion level, then aggregated into trial-level eligibility labels. Each pair was annotated once. Therefore, there were no overlapping pair-level labels or disagreements to adjudicate, and inter-annotator agreement could not be calculated. Across five cancer types, our NLI-based approach achieved F1 scores ranging from 0.43 to 0.69, consistently matching or outperforming general-purpose large language models (LLaMA-3.1-8B-IT, Qwen2.5-7B-IT, Mistral-7B-IT, and Gemma-7B-IT) as well as Panacea-7B, a domain-specific model fine-tuned on clinical trial data (Fig. 6B) [35–39]. These moderate F1 values support comparative feasibility but also limit the precision of downstream exclusion estimates. Exact rule-level percentages should therefore be interpreted as approximate.

**Fig. 6.**
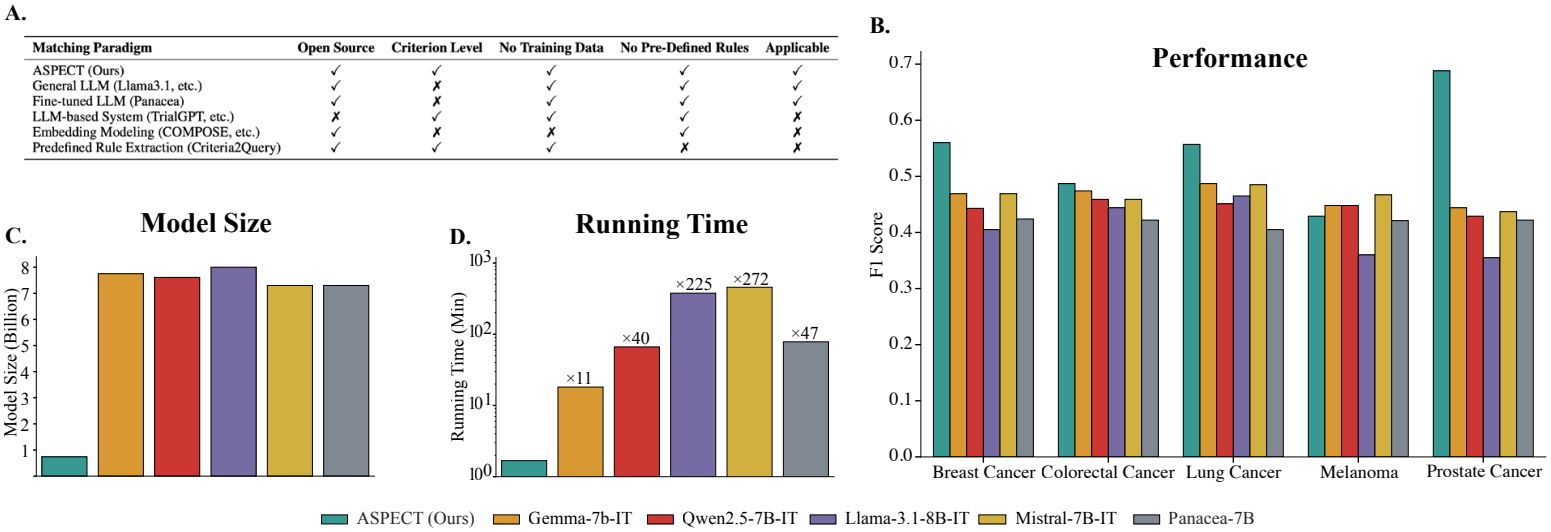
Benchmark comparison of patient–trial matching paradigms. **(A)** Qualitative comparison of matching paradigms across five characteristics: open-source availability, criterion-level reasoning, independence from proprietary training data, independence from predefined rule ontologies, and applicability within the *All of Us* Research Workbench. Paradigms compared include ASPECT, general-purpose instruction-tuned LLMs (e.g., Llama-3.1), fine-tuned domain-specific LLMs (Panacea), LLM-based trial-matching systems (e.g., TrialGPT), embedding-based methods (e.g., COMPOSE), and predefined-rule extraction pipelines (e.g., Criteria2Query). **(B)** F1 scores on 249 clinician-annotated patient–trial pairs across five cancer types for ASPECT and five open-source baseline LLMs: Gemma-7B-IT, Qwen2.5-7B-IT, Llama-3.1-8B-IT, Mistral-7B-IT, and Panacea-7B. **(C)** Model size in billions of parameters. ASPECT uses fewer than 1 billion parameters, compared with 7–8 billion for the baseline LLMs. **(D)** Per-pair inference time in minutes (log scale). Numbers above each baseline bar indicate the speedup factor of ASPECT relative to that model, ranging from 11*×* (Gemma-7B-IT) to 272*×* (Mistral-7B-IT).

The quantitative benchmark did not include a standalone deterministic rule-based pipeline. Existing rule-based systems generally require predefined ontologies, manually authored query mappings, or structured inputs that do not match the open-ended free-text criterion and patient-feature inputs evaluated here. ASPECT applies deterministic comparisons to structured numerical and categorical criteria, but we did not evaluate that component as an independent ablation. The absence of a quantitative rule-only baseline is a limitation, and our results support comparison only with the five implemented open-source LLM baselines.

A key requirement of ASPECT is scalability to population-level simulation. Our approach uses fewer than 1 billion parameters, compared with 7–8 billion for competing models (Fig. 6C), and achieves inference speeds 11–272*×* faster than these baseline LLMs (Fig. 6D). This efficiency arises from decomposing patient–trial matching into independent criterion-level decisions. Rather than processing full patient records (approximately 300 features) and entire trial protocols (approximately 42 eligibility criteria on average) within a single long-context LLM inference—where model performance degrades with input length—our approach evaluates each criterion independently and aggregates the results. Each patient–trial pair therefore requires approximately 5 seconds to evaluate, compared with nearly 2 minutes for full-context LLM approaches. Applied to 1,109,177 patient–trial pairs, ASPECT completed evaluation within one week on four GPUs, whereas equivalent evaluation with baseline LLMs would require extensive runtimes on comparable hardware.

Together, these results demonstrate that ASPECT combines predictive accuracy, interpretability, and computational efficiency, enabling large-scale, real-world evaluation of clinical trial eligibility criteria that is infeasible with existing approaches.

## 3 Discussion

We present an ambispective analysis of eligibility criteria in Phase 3 oncology trials that integrates large-scale retrospective mining with prospective simulation in real-world patient cohorts. Across 249 trials and 20,126 cancer patients spanning five cancer types, we find that contemporary eligibility criteria exclude on average 86% of real-world patients at the trial level in simulations using the All of Us patient database, with exclusion concentrated in a small subset of highly restrictive rules, which also disproportionately affect older adults. Retrospective analysis further shows that the most frequently adopted criteria are not associated with improved recruitment efficiency and have persisted with limited change over two decades, indicating that contemporary design reflects inherited convention rather than empirical evidence. Clinically constrained multi-objective optimization extended this analysis from description to structured exploration of alternative rule configurations. In trial ATLANTIS, simulated enrollment increased from 69 to 243 (252.2%), while the model-predicted trial-level serious-adverse-event occurrence probability (SAE) remained essentially unchanged (0.989 to 0.986). Across 10 additional Phase 3 trials that did not meet their primary efficacy endpoints, the mean trial-specific increase in simulated enrollment was 654.3%, and SAE decreased in nine trials and increased slightly in one. Together, these analyses show how historical evidence, real-world simulation, and clinically governed optimization can be combined to identify eligibility configurations for expert review.

These findings offer a new perspective on oncology trial eligibility. Rather than being broadly conservative across all rules, modern protocols are shaped by a limited set of high-impact constraints. This pattern is directionally consistent with long-standing recommendations from ASCO and Friends of Cancer Research to broaden eligibility, particularly around prior-malignancy exclusions, performance-status thresholds, and organ-function cutoffs [7–10]. Importantly, ASPECT separates descriptive assessment from clinical modifiability. All criteria in the original protocol contribute to estimates of exclusion burden, but high exclusion is a signal for review rather than evidence that a criterion should be removed. Our results suggest that meaningful gains in simulated eligibility and potential representativeness may be achievable through targeted modification of a small number of clinically reviewed, unlocked candidate criteria rather than wholesale protocol redesign—an incremental, evidence-based path that is more likely to be adopted in practice.

ASPECT offers several practical implications for clinical trial design. Its principal contribution is an integrated evidence layer that links historical precedent, cohort-specific exclusion, demographic effects, laboratory-threshold sensitivity, and constrained combinatorial search within a single workflow. The rule-level statistics and interactive web interface provide trialists with descriptive evidence about which criteria are most exclusionary, most frequently used, and how they differentially affect demographic subgroups. The threshold sensitivity analyses show how candidate laboratory cutoffs translate into cohort-specific exclusion, providing quantitative context for clinical review rather than prescribing particular thresholds. This analysis is distinct from MOGA, which selects binary rule subsets and does not dynamically adjust numerical values. The multi-objective optimization module enables systematic exploration of simulated-enrollment and trial-level serious-adverse-event-score trade-offs, producing candidate configurations for subsequent clinical review rather than prescribing protocol changes. Because the approach is modular and reproducible, it can be applied to new disease areas, trial protocols, or patient populations by re-running the same workflow, and improvements in patient–trial matching models, including more capable clinical reasoning and multimodal models, could be incorporated to further enhance the fidelity of prospective simulation.

ASPECT is currently intended to support trial-design teams rather than patient self-screening. A patient-facing implementation would require substantially higher matching accuracy, prospective validation, transparent handling of missing information, privacy safeguards, clinician oversight, and evaluation under applicable regulatory requirements. The current website therefore presents only aggregate, cohort-level evidence and should not be used to determine an individual patient’s eligibility.

Several considerations should be weighed when interpreting these findings. Prospective simulation relies on the completeness and representativeness of the underlying real-world patient data. The volunteer-based All of Us cohort is self-selected and skews predominantly White (79–98% across cancer types) and older (mean age 70.0–76.4 years), which limits the statistical power of race-stratified findings and reflects the age distribution of the cancer population rather than a balanced age sampling. Self-selection toward more health-engaged participants could increase the availability of screening information and apparent eligibility, whereas denser documentation of comorbidities and prior diagnoses could increase estimated exclusion. The direction of bias in absolute exclusion estimates is therefore uncertain, and the estimates may differ in other databases. We mitigated the age skew by reporting exclusion rates normalized within each age subgroup (18–50, 50–65, and *>*65 years), which enables fair comparison across strata despite the underlying imbalance in subgroup sizes. The accuracy of simulated eligibility further depends on the performance of the patient–trial matching module, which, with F1 scores of 0.43–0.69, limits the precision of exact rule-level and trial-level exclusion estimates. Condition-domain features establish that a diagnosis was documented in the longitudinal record but do not reliably establish whether it was current, resolved, or clinically active at hypothetical screening. Semantic matching may fail to preserve exception logic, such as distinguishing the index cancer from “another malignancy.” Accordingly, history-dependent, temporally qualified, and exception-based rule estimates may be inflated and should be interpreted as approximate, cohort-specific operational signals. The predictive models used for trial outcomes capture correlations in historical data rather than causal relationships, and therefore the projected effects of modifying eligibility criteria should be interpreted as directional rather than definitive.

Future work could address these considerations by integrating richer clinical data sources with broader demographic coverage, improving matching accuracy through more advanced reasoning models, and incorporating causal-inference techniques to better disentangle the effects of individual criteria. Taken together, our findings indicate that widespread patient exclusion in oncology trials is neither incidental nor uniformly distributed: it is driven by a limited set of historically inherited, highly restrictive criteria that can be identified, quantified, and prioritized for clinical review after trial-defining and mandatory constraints are locked. ASPECT is not intended to automate judgments about which patients or criteria are acceptable. Rather, it makes the historical and cohort-level consequences of eligibility choices visible and supports clinically governed redesign. Moving eligibility design from convention to evidence, and from rule-by-rule adjustment to clinically constrained joint optimization, offers a concrete pathway toward more inclusive, representative, and efficient cancer clinical research.

## 4 Methods

### Study design

We conducted an ambispective study to evaluate both the historical structure and real-world impact of eligibility criteria (EC) used in Phase 3 oncology trials. The study comprised three components: (1) a retrospective analysis of historical trial protocols to characterize patterns of eligibility rule usage and their associations with safety and enrollment outcomes (2) a prospective simulation applying these criteria to real-world cancer patient cohorts to estimate exclusion rates and demographic disparities and (3) a clinically constrained multi-objective optimization analysis using a genetic algorithm to identify eligibility configurations that jointly consider simulated enrollment and a model-predicted trial-level serious-adverse-event occurrence probability.

### Clinical trial data

To construct the primary study cohort, we identified 285 completed Phase 3 oncology trials from ClinicalTrials.gov [40] in a query executed in January 2026 that met the following criteria: (1) investigated breast, colorectal, lung, melanoma, or prostate cancer; (2) had completed status; and (3) provided publicly available study documents containing comprehensive eligibility criteria. No lower bound on trial start date was imposed, and the January 2026 query date was the administrative cutoff. We further performed a manual check and excluded 36 trials without published peer-reviewed articles, resulting in 249 trials. The cohort included 77 breast cancer, 20 colorectal cancer, 96 lung cancer, 16 melanoma, and 40 prostate cancer trials, with a mean of 42.5 eligibility criteria per protocol. Enrollment ranged from 477 (colorectal) to 808 (breast) participants, with a mean recruitment duration of 46.1 months (Supplementary Table S1). Trials were further categorized by intervention type, including chemotherapy, immunotherapy, targeted therapy, hormonal therapy, supportive care, and placebo-controlled designs.

For each trial, we extracted trial-level metadata from the ClinicalTrials.gov API v2, including study start date, primary completion date, enrollment count, and number of study sites. Recruitment duration was computed as the interval between study start date and primary completion date. Then, EPSM (enrollment per site per month) was computed as enrollment divided by the product of site count and recruitment duration. Because primary completion date includes post-enrollment follow-up to the primary-endpoint analysis lock, this interval may exceed the actual enrollment window reported in subsequent publications. It is also a sponsor– or investigator-entered registry field whose accuracy depends on timely updating. Accordingly, EPSM is treated as an approximate registry-derived descriptor rather than an audited accrual rate.

For retrospective analysis, we constructed a broader reference database by querying the ClinicalTrials.gov API for all completed Phase 3 oncology trials across the same five cancer types, regardless of document availability. This query used the same January 2026 administrative cutoff and no lower start-date bound. This expanded cohort comprised 1,937 trials (Supplementary Table S2) and was used to compute rule frequency, temporal adoption trends, and associations between eligibility criteria and trial outcomes.

### Real-world patient data

Real-world patient cohorts were derived from the *All of Us* Research Program [32], which provides de-identified data through a secure research workbench. All analyses of patient-level data were performed within the *All of Us* Researcher Workbench in accordance with the Program’s Data Use and Registration Agreement; no patient-level data were exported. Patients with incident diagnoses of the five target malignancies were identified using International Classification of Diseases (ICD-9 and ICD-10) codes. For each patient, we extracted demographic characteristics, clinical conditions, laboratory measurements, procedures, medication use, and survey responses to construct structured feature representations.

The final cohort included 20,126 patients: 7,689 with breast cancer, 2,435 with colorectal cancer, 2,336 with lung cancer, 2,603 with melanoma, and 5,063 with prostate cancer (Supplementary Table S3). The population was predominantly older adults (mean age 70.0–76.4 years) and consisted primarily of White participants (79–98%), with smaller proportions of Black or African American (1.7–18%) and Asian (0.3–3%) individuals. Combined with the trial cohort, this yielded 1,109,177 patient–trial pairs for prospective simulation.

### Retrospective trial mining

From the historical reference database, we extracted structured trial features including enrollment size, recruitment duration, number of study sites, intervention type, and eligibility criteria text. Individual eligibility rules were parsed from trial protocols, embedded using a sentence-transformer model (SBERT, multi-qa-mpnet-base-cos-v1), and semantically matched across trials based on cosine similarity; candidate matches were then verified using a domain-specific natural language inference (NLI) model (SciFive) to confirm semantic equivalence.

Matched rules were linked to corresponding trials in the reference database to compute frequency of use, historical outcome statistics, and temporal trends. To model associations between eligibility criteria and trial outcomes, we fine-tuned BioBERT-based transformer models. Classification models for mortality and reported serious-adverse-event occurrence were trained using the TrialBench dataset [34], and regression models for enrollment count, site count, recruitment duration, and EPSM were trained using the historical trial database. Regression models were trained with Huber loss to reduce sensitivity to outliers. These models take the concatenated complete inclusion and exclusion criteria for each trial as input and predict a trial-level serious-adverse-event occurrence probability, mortality probability, enrollment count, site count, recruitment duration, and EPSM. Individual criterion–trial combinations were not treated as independent training examples: each trial supplied one complete eligibility-set input and one trial-level outcome label. Rule-level historical summaries remain unadjusted associations, and leave-one-out effects were obtained by removing one criterion from the complete configuration and rescoring the trial. These perturbations may reflect correlated criteria and other trial characteristics rather than causal effects. The serious-adverse-event target was a binary trial-level indicator of whether at least one serious adverse event was reported in the ClinicalTrials.gov results, following the TrialBench definition [34]. Trials without available adverse-event results were excluded from model training. The model output was the softmax probability assigned to the positive serious-adverse-event-occurrence class and was not interpreted as an individual patient’s toxicity probability or an expected adverse-event rate.

### Prospective real-world simulation

To estimate the real-world impact of eligibility criteria, we performed criterion-level patient–trial matching. Each trial’s free-text eligibility criteria were decomposed into atomic features through a two-step process using GPT-4.1, which identified individual clinical features and their corresponding constraints (e.g., “hemoglobin *≥* 9.0 g/dL”). For each patient–trial pair, patient features (laboratory values, comorbidities, prior treatments, demographics) were aligned with the corresponding atomic trial criteria using SBERT-based semantic matching. Each aligned criterion was then evaluated with the SciFive NLI model to determine whether the patient satisfied the criterion (*eligible*, *ineligible*, or *indeterminate*).

Trial-level eligibility was determined using a non-excluding analytic decision rule: a patient was classified as eligible only if (1) at least one inclusion criterion was satisfied, (2) no inclusion criterion was explicitly unmet, and (3) no exclusion criterion was met. When patient data were missing for a given criterion, the patient was assumed not to be excluded by that rule, yielding a lower estimate of exclusion supported by available data. In actual screening, unresolved safety information would require additional testing or clinician adjudication and could prevent enrollment until resolved. Using these determinations, we computed exclusion rates at two levels: (1) *trial-level exclusion*, defined as the proportion of patients excluded from a given trial; and (2) *rule-level exclusion*, defined as the proportion of patients excluded by each individual criterion. Exclusion rates were further stratified by demographic subgroups (age, sex, and race) to identify criteria with disproportionate impact, with rates reported as subgroup-normalized proportions within each stratum. All criteria in each original protocol were retained in these descriptive analyses, including trial-defining and mandatory requirements.

### Multi-objective genetic algorithm

To optimize eligibility configurations, we implemented a multi-objective genetic algorithm (MOGA) based on NSGA-III that explores the combinatorial space of possible rule subsets, comprising 2*^n^* configurations for *n* candidate criteria. Unlike single-objective approaches that require predefined weighting of competing priorities, MOGA jointly optimizes multiple objectives and produces a Pareto frontier of non-dominated solutions, each representing a distinct trade-off between simulated enrollment and the model-predicted trial-level serious-adverse-event occurrence probability.

In this study, the algorithm maximized (1) the number of simulated eligible patients from the *All of Us* cohort and (2) minimized the model-predicted trial-level serious-adverse-event occurrence probability. For a binary rule-retention vector *z ∈ {*0, 1*}^n^*, the enrollment objective was *f*_enroll_(*z*) = Σ_p_ **1***{p* was eligible under *z}*, and the serious-adverse-event objective was *f*_SAE_(*z*) = *P_θ_*(*Y*_SAE_ = 1 *| C*(*z*)), where *C*(*z*) denotes the retained eligibility-criteria text. NSGA-III maximized *f*_enroll_ and minimized *f*_SAE_, where one configuration dominated another when it was no worse on both objectives and strictly better on at least one.

Before each run, we manually designated rules as locked when removal would change the disease population, treatment setting, core scientific comparison, ethical or regulatory requirements, or non-negotiable treatment-specific safety protections. Locked rules were forced active in every binary configuration, and the number of locked rules varied by protocol. All remaining rules were unlocked candidates, and no common minimum number of active rules was imposed. MOGA is a population-based evolutionary metaheuristic that explores the large combinatorial space of rule subsets without exhaustively evaluating all 2*^n^* possible configurations. Starting from a population of binary rule-retention vectors, single-point crossover recombined portions of parent configurations and bit-flip mutation changed the retention status of individual unlocked criteria. Locked criteria were reset to active after each genetic operation. Each resulting configuration was evaluated for simulated enrollment and model-predicted trial-level serious-adverse-event (SAE) occurrence probability. After every generation, NSGA-III selected 100 configurations from the combined parent and offspring population based on Pareto dominance and reference-point association, retaining favorable enrollment–SAE trade-offs while preserving diversity across the search space. This process was repeated for 100 generations. MOGA selected retained versus removed rules and did not modify continuous laboratory thresholds. The algorithm returned a Pareto set of binary rule-retention configurations with an associated continuous trial-level serious-adverse-event occurrence probability for each configuration. The final reported solution was the knee point of the non-dominated frontier after min–max normalization of enrollment and negative serious-adverse-event probability, defined as the point with maximum perpendicular distance from the line connecting the two objective extremes. We applied this procedure to ATLANTIS and 10 additional trials spanning five cancers. Full objective definitions, constraints, trial-specific locked-rule counts, criterion-level dispositions, hyperparameters, and results are provided in Supplementary Section B and Tables S6–S8.

### Clinician annotation

To validate the prospective simulation pipeline, we randomly sampled patient–trial pairs for oncologist review. The 249 patient–trial pairs were partitioned between two board-certified oncologists; each pair was labeled once at the criterion level as *eligible*, *ineligible*, or *indeterminate*. These annotations were aggregated using the same rule-based decision logic as the automated pipeline to derive trial-level eligibility labels, which served as ground truth for benchmark evaluation (Results, Fig. 6). Because annotations did not overlap, there were no pair-level disagreements to adjudicate and inter-annotator agreement could not be estimated; the absence of duplicate annotation is a benchmark limitation.

### Benchmark comparison

We compared ASPECT quantitatively with five locally deployable open-source language models—Gemma-7B-IT, Qwen2.5-7B-IT, Llama-3.1-8B-IT, Mistral-7B-IT, and Panacea-7B—using the same clinician-annotated patient–trial pairs and reported F1 score, model size, and per-pair inference time. Proprietary API-based systems were not evaluated because patient-level All of Us data could not be transmitted outside the secure Researcher Workbench. We did not implement a standalone deterministic rule-based baseline because direct application to the same open-ended free-text criteria and patient-feature inputs would require predefined ontologies or manually authored query mappings. Rule-based approaches were therefore included only in the qualitative comparison, and the absence of a quantitative rule-only baseline limits the scope of the benchmark.

### Technical implementation

Full implementation details—including model hyperparameters, training procedures, prompt designs, GPT-4.1 decomposition templates, NSGA-III configuration (population size, crossover/mutation operators, termination criteria)—are provided in Supplementary Information, Section B (Technical Implementation). Source code, processed datasets, and analysis scripts are available at https://github.com/SheltonZhaoK/ASPECT.

## 5 Declarations

## Data Availability

All data produced in the present work are contained in the manuscript

## Acknowledgements

The authors thank the *All of Us* Research Program and its participants for making the Registered Tier Dataset (v7) available through the Researcher Workbench.

## Ethics and consent to participate

This study used de-identified data from the *All of Us* Research Program. All analyses of patient-level data were conducted within the secure *All of Us* Researcher Workbench in accordance with the Program’s Data Use and Registration Agreement. The *All of Us* Research Program has obtained informed consent from all participants, and all data used in this study were de-identified. As this work involves only secondary analysis of de-identified data and publicly available trial registry information, separate institutional review board (IRB) approval was not required.

## Data and code availability

All clinical trial data used in this study were retrieved from ClinicalTrials.gov, which is publicly accessible at https://clinicaltrials.gov/. Real-world patient data were obtained from the *All of Us* Research Program Registered Tier Dataset (v7); these data cannot be redistributed by the authors, but qualified researchers may request access directly through the *All of Us* Researcher Workbench (https://www.researchallofus.org/). The structured eligibility criteria, rule-level statistics, and historical trial outcomes generated by ASPECT for the 249 Phase 3 oncology trials in the primary study cohort are available through our interactive web interface at https://aspect-trial.com/. The complete source code, processed datasets, and analysis scripts supporting the findings of this study are available at https://github.com/SheltonZhaoK/ASPECT.

## Author contributions

K.Z. and R.L. designed the study. K.Z., Z.Y., Y.L. and Y.G. carried out the analysis and wrote the code. C.Y.L. and S.A. performed clinical annotation. J.N. provided clinical interpretation. Y.C. provided methodological guidance. K.Z. drafted the manuscript. R.L. supervised the study. All authors contributed to the discussion, reviewed the manuscript, and approved the final version.

