## Supplementary Information for "AI-driven ambispective analysis and constrained optimization of phase 3 oncology trial eligibility using historical protocols and real-world patient data"

#### A Dataset

**Table S1** Trial (study cohort) statistics and intervention drug category distributions for retrieved Phase 3 completed trials that have study documents across five cancer types.

| | **Breast Cancer** (N=77) | **Colorectal Cancer** (N=20) | **Lung Cancer** (N=96) | **Melanoma** (N=16) | **Prostate Cancer** (N=40) |
|---|---|---|---|---|---|
| Number of Eligibility Criteria | 41.9±22.3 | 47.9±22.1 | 45.5±20.2 | 41.7±24.6 | 34.1±21.5 |
| Enrollment Count | 808.4±1010.3 | 476.9±338.8 | 518.3±409.1 | 571.3±430.9 | 568.8±413.7 |
| Site Count | 154.8±174.6 | 93.9±104.8 | 103.4±92.1 | 100.9±73.2 | 122.7±163.0 |
| Recruitment Length (months) | 54.22±43.08 | 43.72±31.66 | 42.19±22.39 | 38.03±25.90 | 52.46±46.45 |
| Enrollment per Site per Month | 1.34±4.27 | 1.10±2.00 | 1.31±3.94 | 0.64±1.39 | 2.34±6.10 |
| **Intervention Drug Categories** | | | | | |
| Chemotherapy | 32 (41.6%) | 14 (70.0%) | 61 (63.5%) | 0 | 9 (22.5%) |
| Immunotherapy / Biological Therapy | 12 (15.6%) | 4 (20.0%) | 57 (59.4%) | 10 (62.5%) | 8 (20.0%) |
| Targeted Therapy | 35 (45.5%) | 15 (75.0%) | 32 (33.3%) | 7 (43.8%) | 11 (27.5%) |
| Supportive Care | 23 (29.9%) | 12 (60.0%) | 15 (15.6%) | 3 (18.8%) | 17 (42.5%) |
| Hormonal Therapy | 22 (28.6%) | 0 | 0 | 0 | 15 (37.5%) |
| Placebo | 26 (33.8%) | 2 (10.0%) | 23 (24.0%) | 8 (50.0%) | 13 (32.5%) |
| Others | 0 | 0 | 1 (1.0%) | 0 | 0 |

**Table S2** Trial (historical reference database) statistics and intervention drug category distributions for retrieved Phase 3 completed trials across five cancer types.

| | **Breast Cancer** (N=694) | **Colorectal Cancer** (N=330) | **Lung Cancer** (N=501) | **Melanoma** (N=92) | **Prostate Cancer** (N=320) |
|---|---|---|---|---|---|
| Number of Eligibility Criteria | 24.7 ± 19.0 | 22.9 ± 16.5 | 22.6 ± 16.3 | 21.1 ± 17.0 | 21.8 ± 15.7 |
| Enrollment Count | 849.5 ± 1571.3 | 980.8 ± 3739.2 | 627.8 ± 2631.0 | 529.0 ± 575.9 | 652.4 ± 2241.3 |
| Site Count | 79.4 ± 147.7 | 49.8 ± 102.2 | 76.3 ± 128.5 | 79.0 ± 89.1 | 64.1 ± 113.9 |
| Recruitment Length (months) | 58.81 ± 42.27 | 53.48 ± 34.28 | 46.98 ± 27.27 | 54.26 ± 36.21 | 56.74 ± 44.24 |
| Enrollment per Site per Month | 3.85 ± 10.20 | 12.52 ± 90.60 | 2.95 ± 11.78 | 1.54 ± 4.92 | 2.41 ± 5.51 |
| **Intervention Drug Categories** | | | | | |
| Chemotherapy | 281 (40.5%) | 173 (52.4%) | 276 (55.1%) | 30 (32.6%) | 42 (13.1%) |
| Immunotherapy | 56 (8.1%) | 41 (12.4%) | 126 (25.1%) | 52 (56.5%) | 23 (7.2%) |
| Targeted Therapy | 144 (20.7%) | 89 (27.0%) | 177 (35.3%) | 25 (27.2%) | 42 (13.1%) |
| Supportive Care | 190 (27.4%) | 150 (45.5%) | 87 (17.4%) | 12 (13.0%) | 111 (34.7%) |
| Hormonal Therapy | 161 (23.2%) | 4 (1.2%) | 1 (0.2%) | 0 | 145 (45.3%) |
| Placebo | 125 (18.0%) | 57 (17.3%) | 120 (24.0%) | 25 (27.2%) | 73 (22.8%) |
| Others | 0 | 1 (0.3%) | 1 (0.2%) | 1 (1.1%) | 2 (0.6%) |

**Table S3** Disease, demographic, socioeconomic, insurance, and family history characteristics of real-world patient cohorts from the *All of Us* Research Program.

| | **Breast Cancer**<br>(N=7689) | **Colorectal Cancer**<br>(N=2435) | **Lung Cancer**<br>(N=2336) | **Melanoma**<br>(N=2603) | **Prostate Cancer**<br>(N=5063) |
|---|---|---|---|---|---|
| **Cohort Disease** | Malignant tumor of breast | Malignant neoplasm of colon and/or rectum | Malignant tumor of lung | Malignant melanoma | Malignant tumor of prostate |
| **Age (average ± std)** | 70.0±11.5 | 71.3±11.5 | 71.8±11.1 | 72.2±12.2 | 76.4±7.8 |
| **Sex** | | | | | |
| Female | 7573 (98.5%) | 1317 (54.1%) | 1333 (57.1%) | 1283 (49.3%) | 40 (0.8%) |
| Male | 116 (1.5%) | 1118 (45.9%) | 1003 (42.9%) | 1320 (50.7%) | 5023 (99.2%) |
| **Ethnicity** | | | | | |
| White | 6286 (81.8%) | 1947 (80.0%) | 1853 (79.3%) | 2551 (98.0%) | 4133 (81.6%) |
| Black or African American | 1179 (15.3%) | 427 (17.5%) | 411 (17.6%) | 43 (1.7%) | 873 (17.2%) |
| Asian | 224 (2.9%) | 61 (2.5%) | 72 (3.1%) | 9 (0.3%) | 57 (1.1%) |
| **Annual Income** | | | | | |
| <50k | 2206 (28.7%) | 804 (33.0%) | 863 (36.9%) | 530 (20.4%) | 1287 (25.4%) |
| 50k–100k | 1827 (23.8%) | 509 (20.9%) | 471 (20.1%) | 692 (26.6%) | 1258 (24.8%) |
| 100k–150k | 1039 (13.5%) | 290 (11.9%) | 268 (11.5%) | 438 (16.8%) | 748 (14.8%) |
| 150k–200k | 518 (6.7%) | 124 (5.1%) | 93 (4.0%) | 221 (8.5%) | 379 (7.5%) |
| >200k | 773 (10.1%) | 212 (8.7%) | 159 (6.8%) | 369 (14.2%) | 624 (12.3%) |
| Unknown | 1326 (17.2%) | 496 (20.4%) | 482 (20.6%) | 353 (13.6%) | 767 (15.1%) |
| **Insurance Type** | | | | | |
| Medicare | 3357 (38.9%) | 1137 (40.1%) | 1178 (42.5%) | 1331 (41.3%) | 3067 (46.2%) |
| Employer / Union | 3059 (35.4%) | 799 (28.2%) | 667 (24.1%) | 1001 (31.0%) | 1455 (21.9%) |
| Medicaid | 781 (9.0%) | 363 (12.8%) | 389 (14.0%) | 154 (4.8%) | 418 (6.3%) |
| Purchased | 1029 (11.9%) | 304 (10.7%) | 283 (10.2%) | 377 (11.7%) | 755 (11.4%) |
| Veterans Affairs | 86 (1.0%) | 118 (4.2%) | 137 (4.9%) | 219 (6.8%) | 671 (10.1%) |
| Military | 148 (1.7%) | 52 (1.8%) | 65 (2.3%) | 85 (2.6%) | 194 (2.9%) |
| Other Health Plan or Unknown | 174 (2%) | 59 (2%) | 53 (1.9%) | 57 (1.7%) | 75 (1.1%) |
| **Family Member Having the Specific Cancer** | | | | | |
| Father | 34 (0.4%) | 92 (3.3%) | 77 (2.8%) | 231 (7.9%) | 453 (8.2%) |
| Grandparent | 586 (7.2%) | 108 (3.9%) | 63 (2.3%) | 99 (3.4%) | 126 (2.3%) |
| Mother | 785 (9.6%) | 70 (2.5%) | 60 (2.2%) | 178 (6.1%) | – |
| Sibling | 546 (6.7%) | 58 (2.1%) | 53 (2.0%) | 243 (8.3%) | 302 (5.5%) |
| Daughter | 62 (0.8%) | 3 (0.1%) | 2 (0.1%) | 30 (1.0%) | – |
| Son | 2 (0.0%) | – | 2 (0.1%) | 22 (0.8%) | 11 (0.2%) |
| Unknown | 6175 (75.4%) | 2474 (88.2%) | 2452 (90.6%) | 2126 (72.6%) | 4646 (83.9%) |

### B Technical Implementation

#### B.1 Retrospective Trial Mining

##### *Trial Data Retrieval from ClinicalTrials.gov API.*

We queried the ClinicalTrials.gov API v2 endpoint (https://clinicaltrials.gov/api/v2/studies) to retrieve Phase 3 oncology trials. Separate queries were executed for five cancer types using condition-specific search terms: “breast cancer,” “colorectal cancer,” “lung cancer,” “melanoma,” and “prostate cancer.” Trials were included if: (1) `overallStatus` was “COMPLETED” and (2) `phases` contained “PHASE3.” Results were paginated using the `nextPageToken` parameter with a maximum page size of 1,000 studies per request. The queries were executed in January 2026, which served as the administrative cutoff, and no lower limit on study start date was imposed.

For each trial, we extracted structured fields from the `protocolSection` modules including: NCT ID, organization name, titles, start date, primary completion date, enrollment count, eligibility criteria text, age and sex restrictions, facility locations, intervention details, and outcome measures. Site count was computed by parsing the semicolon-delimited locations string. Recruitment duration was calculated as the difference between primary completion date and start date. Enrollment per site-month (EPSM) was computed as:

$$\text{EPSM} = \frac{\text{Enrollment Count}}{\text{Site Count} \times (\text{Recruitment Duration (days)}/30.44)} \tag{S1}$$

Records with missing enrollment, dates, or zero site count were excluded from EPSM calculations. Primary completion date is a sponsor- or investigator-entered registry field, can include follow-up after enrollment closes, and may not be updated contemporaneously. Consequently, recruitment duration and EPSM are approximate registry-derived descriptors rather than audited measures of the active accrual interval.

##### *Eligibility Criteria Extraction and Parsing.*

Raw eligibility criteria text was split into inclusion and exclusion sections using regular expression pattern matching that handles common formatting variants including “Key inclusion criteria,” variable delimiters, and line breaks. When no exclusion section was detected, all text was assigned to inclusion criteria. Individual eligibility rules were identified by splitting on newlines within each section.

##### *Semantic Similarity Matching Across Trials.*

To identify semantically equivalent eligibility rules across trials, we developed a two-stage retrieval pipeline combining dense embedding similarity with natural language inference (NLI) verification.

We used the Sentence-BERT model `multi-qa-mpnet-base-cos-v1` to encode eligibility criteria into 768-dimensional dense vectors. Embeddings were computed in batches of 64 using GPU acceleration and cached to disk (keyed by SHA-1 hash of rule texts) to avoid redundant computation. For each query criterion, we computed cosine similarity against all rules in the historical database:

$$\text{sim}(q, r) = \frac{\mathbf{e}_q \cdot \mathbf{e}_r}{\|\mathbf{e}_q\|\|\mathbf{e}_r\|} \tag{S2}$$

where $\mathbf{e}_q$ and $\mathbf{e}_r$ denote the embedding vectors for the query and reference rules, respectively. Rules exceeding a similarity threshold of 0.60 were retained as candidates. To avoid redundant matches from the same trial, we retained only the highest-scoring rule per NCT ID.

Candidate matches were verified using SciFive-large (`razent/SciFive-large-Pubmed_PMC-MedNLI`), a T5-based model fine-tuned on PubMed, PubMed Central, and the MedNLI corpus. For each candidate pair, we performed bidirectional inference with the input format `mednli: sentence1: {rule} sentence2: {query}`. Candidate pairs were retained only if neither inference direction returned “neutral,” ensuring functional equivalence rather than superficial lexical similarity.

##### *Historical Statistics Computation.*

For each eligibility criterion matched to historical trials, we computed aggregate statistics including: overall frequency (proportion of trials containing a matched rule), enrollment count (mean ± SD), site count (mean ± SD), recruitment duration in months (mean ± SD), and EPSM (mean ± SD). Mean trial start date was computed by converting dates to Unix timestamps, averaging, and converting back to calendar date, with standard deviation reported in years.

##### *Predictive Modeling for Trial Outcomes.*

We trained transformer-based models to predict associations between eligibility criteria configurations and trial outcomes. For all models, eligibility criteria text was formatted as a sentence pair (inclusion criteria as Sentence A, exclusion criteria as Sentence B) and tokenized using the BioBERT tokenizer (`dmis-lab/biobert-v1.1`) with maximum sequence length of 512 tokens. Each trial constituted one training instance with one trial-level outcome label, and individual criterion–trial combinations were not treated as independent observations. Rule-level historical statistics linked each criterion to outcomes of trials containing that rule and are therefore unadjusted associations. Leave-one-out analyses removed one criterion from the complete eligibility set and rescored the trial, but these perturbations remain associational because criteria and trial characteristics are correlated.

For classification tasks (mortality and reported serious-adverse-event occurrence (SAE)), training data were obtained from the TrialBench dataset, filtered to include only Phase 3 oncology trials across the five cancer types. Following the TrialBench definition, the SAE target was a binary trial-level indicator of whether an SAE was reported in the ClinicalTrials.gov results, and trials without the required result label were not used for model training. We used BioBERT-base with a two-class sequence classification head. Models were trained for 10 epochs with batch size 32, AdamW optimizer, weight decay 0.01, and 500 warmup steps. Early stopping with patience of 10 epochs was applied based on validation loss using an 80/20 train/validation split. The reported continuous output is the softmax probability assigned to the positive trial-level SAE-occurrence class. It is not an individual patient's adverse-event probability, an expected adverse-event rate, or a causal estimate of how changing eligibility criteria would alter toxicity.

For regression tasks (enrollment count, site count, recruitment duration, EPSM), training data consisted of all Phase 3 oncology trials retrieved from the ClinicalTrials.gov API (the historical reference database described above) with complete enrollment, site, and date information. We used BioBERT-base configured for single-value regression. Target variables were z-score normalized prior to training, with normalization statistics saved for inference-time denormalization. We employed Huber loss with $\delta = 1.0$ to reduce sensitivity to outliers:

$$L_{\delta}(y, \hat{y}) = \begin{cases} \frac{1}{2}(y - \hat{y})^2 & \text{if } |y - \hat{y}| \leq \delta \\ \delta \cdot (|y - \hat{y}| - \frac{1}{2}\delta) & \text{otherwise} \end{cases} \tag{S3}$$

Regression models were trained for 10 epochs with batch size 128 and otherwise identical optimization settings.

#### B.2 Prospective Real-World Simulation

##### *Patient Cohort Construction from All of Us.*

We constructed cancer-specific patient cohorts from the National Institutes of Health *All of Us* Research Program (Registered Tier Dataset v7) using the Researcher Workbench.

*Cohort Selection.* Patients were selected using the *All of Us* cohort builder GUI by specifying disease-specific concept sets. We identified patients with incident diagnoses of five cancer types using SNOMED-CT concept IDs mapped from ICD-10-CM codes: breast cancer (concept ID 4112853, corresponding to malignant neoplasm of breast), colorectal cancer (concept ID 4180790, malignant neoplasm of colon/rectum), lung cancer (concept ID 443388, malignant neoplasm of bronchus and lung), melanoma (concept ID 4095312, malignant melanoma of skin), and prostate cancer (concept ID 4163261, malignant neoplasm of prostate).

*Data Extraction.* For each cohort, we exported patient-level data across six OMOP-CDM domains using auto-generated BigQuery SQL scripts:

- *Person*: Demographics including gender, race, ethnicity, sex at birth, and date of birth (converted to age in years)
- *Survey*: Patient-reported outcomes, lifestyle factors, and family history (question-answer pairs)
- *Drug*: Medication history via standard concept names (RxNorm)
- *Procedure*: Surgical and diagnostic procedures via standard concept names (CPT/HCPCS)
- *Condition*: Medical diagnoses via standard concept names (SNOMED-CT), labeled as “present”
- *Measurement*: Laboratory values with numerical results and units (LOINC), or categorical results where applicable

*Data Processing.* Exported CSV files were processed in chunks (10,000 rows) to manage memory. Demographic records were filtered to exclude responses of “Not male, not female, prefer not to answer, or skipped,” “No matching concept,” “PMI: Skip,” “None Indicated,” or “I prefer not to answer.” Age was computed from date of birth as years elapsed to the current date. Measurement values were extracted as numerical when available; categorical measurement results (e.g., “Positive”/“Negative”) were retained as descriptive features. Laboratory concept names were cleaned by removing bracketed annotations (e.g., “[Mass/volume]”).

*Feature Structuring.* All patient features were structured into a unified dictionary per patient with standardized keys:

- `demographic: gender`, `demographic: ethnicity`, `numerical: age (years)`
- `numerical: {measurement} ({unit})` for laboratory values
- `condition: {concept_name}` with value “present” for diagnoses
- Descriptive keys for surveys, drugs, procedures, and categorical measurements

Patient dictionaries were converted to a pandas DataFrame and exported as `structured_patient_data.csv` for downstream matching. The final cohorts comprised 7,689 breast cancer, 2,435 colorectal cancer, 2,336 lung cancer, 2,603 melanoma, and 5,063 prostate cancer patients.

##### *Structured Data Extraction from Unstructured Text.*

To enable automated matching, we parsed unstructured eligibility criteria and patient descriptions into structured representations using a two-step LLM-based pipeline with GPT-4.1 (`gpt-4.1-2025-04-14`).

*Step 1: Atomic Feature Decomposition.* Raw text was decomposed into atomic feature descriptions. Each criterion was extracted as a standalone sentence beginning with “the patient.” The prompt for trial criteria extraction was:

```
You are given a paragraph containing a clinical trial eligibility
description. Your task is to extract and organize the criteria into
a dictionary format. Each dictionary should have a single key called
’description’ with its value containing a complete and meaningful
description of a patient feature. You need to extract each feature as a
descriptive sentence. For numerical features, include their units. Ensure
all descriptions are semantically meaningful and contextually accurate and
state the sentence with ’the patient’.
  Example Input: ‘‘Criterion: older than 18, younger than 60, pregnancy,
insulin-dependent diabetes with dysautonomia, agitation, central or
peripheral neurological disease’’
  Example Output: [{‘‘description’’: ‘‘the patient is aged between 18
and 60 years old’’}, {‘‘description’’: ‘‘the patient is pregnant’’},
{‘‘description’’: ‘‘the patient has insulin-dependent diabetes with
dysautonomia’’}, ...]
```

*Step 2: Variable Type Classification.* Each feature description was classified into one of four variable types and structured into dictionaries containing `type`, `name`, and `value` fields. The prompt was:

```
Analyze the provided trial description, identify their variable type,
and structure them into a list of dictionaries with three keys: ’type’
the variable type, ’name’ a concise description that includes units if
applicable, and ’value’ the corresponding value.
  First, analyze the structure of the given trial description, identify
whether it has complex structure or modifiers. If the description has
complex structure or modifiers which means it cannot be decomposed into
simple feature without losing information, for example it may contain
severity levels, lab test, durations, pain levels, or detailed descriptions
of symptoms or diseases, convert the description to a descriptive variable.
Use ‘‘descriptive’’ as the value of ’type’, ‘‘n/a’’ as the value of ’value’,
and retain the original feature description as the value of ’name’.
  Second, if the description could be decomposed, classify it as either
numerical, demographic, disease, or symptom variable. Check whether it is
numerical variable first, if it is, include the unit in parentheses in the
’name’. If this numerical feature specifies a minimum threshold, set it as
’min feature name (unit)’ and vice versa. If it specifies a range, break it
into a min and a max feature. Also, split blood pressure into systolic and
diastolic blood pressure, and convert all age to years and body temperature
to celsius. Then, refer to the demographic reference: {cat_reference}, where
the ’name’ and ’value’ of demographic variables are predefined. If a trial’s
feature and value could be reduced or found in the reference, it is a
demographic variable and extract accordingly. If the feature does not appear
in the demographic reference, it is a condition variable which represents
either disease or symptom. Use ‘‘present’’ or ‘‘not present’’ as the value
for condition variable. For any other cases not covered, make it descriptive
variable.
```

The demographic reference ontology included standardized categories for gender (male, female, both), ethnicity (White, Black or African American, Asian, Hispanic or Latino), smoking status, pregnancy status, and functional status. Variable types were assigned as follows:

- *Numerical*: Laboratory values, vital signs, and age with standardized units. Threshold criteria were annotated with “min” or “max” prefixes (e.g., “min age (years)”). Blood pressure was split into systolic and diastolic components.
- *Demographic*: Categorical variables matched to the predefined reference ontology.
- *Condition*: Disease or symptom variables with binary values (“present” or “not present”).
- *Descriptive*: Complex criteria with modifiers, severity levels, or temporal qualifiers retained verbatim with value “n/a”.

##### *Patient-Criterion Feature Alignment.*

For each trial criterion, we identified the most relevant patient features using semantic similarity search. Patient and trial feature names were encoded using Sentence-BERT (`multi-qa-mpnet-base-cos-v1`) into dense vector representations. For each trial criterion embedding, we computed cosine similarity against all patient feature embeddings and selected the top-$k$ matches (default $k = 1$):

$$\text{sim}(t, p) = \frac{\mathbf{e}_t \cdot \mathbf{e}_p}{\|\mathbf{e}_t\| \|\mathbf{e}_p\|} \tag{S4}$$

where $\mathbf{e}_t$ and $\mathbf{e}_p$ denote embeddings for trial criterion and patient feature names, respectively. Similarity scores were retained for downstream filtering, with matches below a threshold (default 0.0) marked as “irrelevant.”

##### *Natural Language Inference Evaluation.*

Eligibility decisions were determined using a hierarchical evaluation strategy combining rule-based logic with natural language inference (NLI).

For structured variables with exact type matches, deterministic rules were applied:

- *Numerical thresholds*: Direct comparison after unit normalization. For “min” criteria, patient value $\geq$ threshold yields “yes”; for “max” criteria, patient value $\leq$ threshold yields “yes”.
- *Categorical matches*: Exact match or subset membership (e.g., gender “both” accepts any value).
- *Condition variables*: Binary comparison of “present”/“not present” values.

For complex or descriptive criteria where rule-based matching was insufficient, we employed SciFive-large (`razent/SciFive-large-Pubmed_PMC-MedNLI`) for NLI-based evaluation. The patient feature–value pair was formulated as the premise and the trial criterion as the hypothesis:

```
mednli: sentence1: {patient_feature}**{patient_value}
        sentence2: {trial_criterion}**{trial_value}
```

The model output was mapped to eligibility decisions: *entailment* $\rightarrow$ “yes” (criterion satisfied), *contradiction* $\rightarrow$ “no” (criterion not satisfied), *neutral* $\rightarrow$ “not enough info” (indeterminate).

##### *Rule-Based Eligibility Decision.*

Criterion-level decisions were aggregated to trial-level eligibility using a non-excluding analytic decision rule:

$$\text{Eligibility} = \begin{cases} 1 & \text{if all conditions below are satisfied} \\ 0 & \text{otherwise} \end{cases} \tag{S5}$$

Specifically, a patient was classified as *eligible* only if: (1) at least one inclusion criterion was satisfied (“yes”), (2) no inclusion criterion was explicitly unmet (“no”), and (3) no exclusion criterion was met (“yes”). Criteria marked “irrelevant,” “not enough info,” or with missing patient data were handled using a non-excluding analytic rule: assumed satisfied for inclusion criteria and assumed not met for exclusion criteria.

###### ***Exclusion Rate Computation.***

Exclusion rates were computed at both criterion and trial levels. For each criterion $c$ in trial $t$:

$$\text{Exclusion Rate}_{c,t} = \frac{|\{p : p \text{ excluded by } c\}|}{|P|} \tag{S6}$$

where $P$ denotes the patient cohort. Trial-level exclusion rate was computed as the proportion of patients ineligible for the trial. Rates were stratified by demographic subgroups: age (18–50, 50–65, >65 years), sex (male, female), and race (White, Black or African American, Asian).

All criteria in each original protocol were included when characterizing descriptive exclusion burden, including disease-stage and prior-treatment requirements. Inclusion in this descriptive analysis did not imply that a criterion was clinically modifiable. Only criteria designated as unlocked candidates entered the subsequent optimization search; trial-defining, ethical, regulatory, and non-negotiable treatment-specific safety requirements remained locked.

#### B.3 Structured-Data Audit of the All of Us Lung-Cancer Cohort

###### ***All of Us structured-condition audit.***

We performed a deterministic audit of the 2,336-patient All of Us lung-cancer feature matrix independently of the semantic matching and NLI models. Regular expressions first identified 1,136 malignancy-related condition columns. We then excluded terms representing the index lung malignancy or bronchial/respiratory cancer, SCLC or NSCLC, secondary or metastatic disease, benign neoplasms, carcinoma in situ, neoplasms of uncertain behavior, carcinomatosis, effusions, ascites, fatigue, and other ambiguous cancer-related complications. This yielded 689 retained non-lung malignancy-related condition columns. A feature was considered present only when its structured value, after whitespace trimming and conversion to lowercase, equaled present. Patients were counted once using a row-wise any indicator, irrespective of the number of overlapping ontology features.

The audit identified 1,640/2,336 patients (70.2%) with at least one documented non-lung malignancy-related condition. Frequently documented site-specific features included primary breast, colorectal, prostate, kidney, thyroid, bladder, pancreatic, and ovarian malignancies, melanoma, and lymphoma (Supplementary Table S5). This operational definition identifies documented non-lung malignancy-related condition features but does not establish that every feature represents a clinically adjudicated separate invasive primary malignancy, that it was treated with chemotherapy or radiotherapy, or that it occurred within the protocol-specific temporal window.

#### B.4 Multi-Objective Genetic Algorithm for Eligibility Optimization

###### ***Problem Formulation.***

We formulated eligibility criteria optimization as a multi-objective combinatorial optimization problem. Let $\mathbf{x} = (x_1, x_2, \ldots, x_n) \in \{0, 1\}^n$ represent a binary vector where

$x_i = 1$ indicates that eligibility criterion $i$ is retained and $x_i = 0$ indicates removal. The total number of decision variables $n$ equals the sum of inclusion and exclusion criteria in the trial protocol. For a protocol-specific locked set $L$, all candidate vectors were constrained by $x_i = 1$ for every $i \in L$. We designated a criterion as locked when its removal would alter the disease population, treatment setting, core scientific comparison, ethical or regulatory requirements, or a non-negotiable treatment-specific safety protection. All other criteria were labeled unlocked candidates.

We simultaneously optimized two competing objectives:

1. *Maximize enrollment*: The number of patients eligible under the modified criteria configuration.
2. *Minimize model-predicted trial-level serious-adverse-event (SAE) occurrence probability*: The softmax probability of the positive TrialBench SAE-occurrence class given the active eligibility criteria.

Formally, for patient set $P$, matching-derived trial-level eligibility indicator $I_p(\mathbf{x})$, active criterion text $C(\mathbf{x})$, and fitted classifier $P_\theta$, the objectives were

$$f_1(\mathbf{x}) = \sum_{p \in P} I_p(\mathbf{x}) \quad \text{(maximize)}, \qquad f_2(\mathbf{x}) = P_\theta(Y_{\text{SAE}} = 1 \mid C(\mathbf{x})) \quad \text{(minimize)}, \tag{S7}$$

subject to $x_i = 1$ for all $i \in L$. No scalar weighting combined the objectives. NSGA-III retained non-dominated configurations in the two-dimensional objective space.

No generic minimum-active-rule constraint was used in the revised analysis. The only force-active constraint was the protocol-specific locked set. Numerical thresholds remained part of their original rule text and were not dynamically tuned.

##### *Algorithm Implementation.*

We implemented the Non-dominated Sorting Genetic Algorithm III (NSGA-III) using the DEAP library. NSGA-III is a population-based evolutionary metaheuristic that approximates the Pareto frontier through iterative variation, fitness evaluation, and selection rather than exhaustive enumeration of all $2^n$ possible rule-retention vectors. The algorithm was configured with fitness weights $(+1.0, -1.0)$ corresponding to maximizing enrollment and minimizing the trial-level SAE-occurrence probability. A vector $\mathbf{x}^{(a)}$ dominated $\mathbf{x}^{(b)}$ when it produced at least as many simulated eligible patients and no higher SAE probability, with strict improvement in at least one objective. The non-dominated set therefore contained configurations for which neither objective could be improved without worsening the other.

*Population Initialization.* The initial population of $N = 100$ individuals was generated as random binary vectors with every locked bit forced to 1. The original eligibility configuration, with all bits set to 1, was inserted into the first generation to ensure that the complete protocol was represented as the baseline.

*Fitness Evaluation.* For each candidate configuration $\mathbf{x}$:

1. *Enrollment count*: For each patient in the cohort, criterion-level eligibility decisions were masked according to $\mathbf{x}$. A patient was counted as eligible if: (a) at least one active inclusion criterion was satisfied, (b) no active inclusion criterion was explicitly unmet, and (c) no active exclusion criterion was met.

2. *Trial-level SAE-occurrence probability*: Active inclusion and exclusion criteria were concatenated and passed through the fine-tuned BioBERT classification model. We extracted the softmax probability of the positive reported-SAE-occurrence class. This trial-level associative score was not interpreted as patient-level toxicity or a causal safety outcome.

*Genetic Operators and Iterative Selection.*

- *Crossover*: With probability $p_c = 0.8$, single-point crossover selected a position in two parent vectors and exchanged the segments following that position, producing new combinations of retained and removed rules.
- *Mutation*: Each offspring vector underwent bit-flip mutation with overall probability 1.0; each gene was independently flipped with probability $p_m = 0.07$, thereby changing whether an unlocked criterion was retained.
- *Lock enforcement*: Because crossover or mutation could deactivate a locked bit, every locked index was reset to 1 before fitness evaluation.
- *Environmental selection*: After offspring fitness was evaluated, the parent and offspring populations were combined. NSGA-III reduced this pool to $N = 100$ configurations using non-dominated sorting and association with uniform reference points. This favored configurations on better Pareto fronts while maintaining diversity across different enrollment–SAE trade-offs.

The complete constrained evolutionary search is summarized in Algorithm 1. The algorithm shows how candidate rule-retention vectors are initialized, modified through crossover and mutation, evaluated on both objectives, filtered through NSGA-III environmental selection, and reduced to a single reported configuration using the prespecified knee-point rule.

##### *Hyperparameters and Convergence.*

The evolutionary process was repeated for $G = 100$ generations with population size $N = 100$, crossover probability $p_c = 0.8$, overall mutation probability 1.0, and per-gene mutation probability $p_m = 0.07$. The algorithm was seeded with seed 1 for reproducibility. At each generation, crossover and mutation generated new candidate rule subsets, locked constraints were reimposed, both objective values were calculated, and NSGA-III selected the next population. Generation-level fitness distributions, active-rule counts, and eligible-patient counts were recorded to characterize the search trajectory.

##### *Pareto Frontier Extraction.*

Upon termination, the final non-dominated set was extracted as the Pareto frontier, with each point representing a distinct trade-off between enrollment potential and the trial-level SAE score. For reproducible selection of one reported configuration, enrollment was oriented so larger values were better and SAE probability was negated so larger values were better. Both were min–max normalized to $[0, 1]$. We selected the frontier point with the maximum perpendicular distance from the line joining the best-enrollment and best-SAE extreme points. When the two extremes coincided, the point with the largest summed normalized utility was selected.

**Algorithm 1** Constrained NSGA-III optimization of eligibility criteria

**Require:** Number of criteria $n$; locked set $L$; objectives $f_1$ and $f_2$ defined above; population size $N = 100$; generations $G = 100$; crossover probability $p_c = 0.8$; per-gene mutation probability $p_m = 0.07$; seed $s = 1$

**Ensure:** Selected rule-retention vector $\mathbf{x}^*$

Set random seed to $s$ and generate two-objective reference points $R$
Initialize $\mathcal{P}^{(0)}$ with $N - 1$ random vectors in $\{0, 1\}^n$
Add the complete-protocol vector $\mathbf{1}_n$ to $\mathcal{P}^{(0)}$
**for all** $\mathbf{x} \in \mathcal{P}^{(0)}$ **do**
  Set $x_i \leftarrow 1$ for every $i \in L$; evaluate $\big(f_1(\mathbf{x}), f_2(\mathbf{x})\big)$
**end for**
**for** $g = 1, \ldots, G$ **do**
  $\mathcal{O}^{(g)} \leftarrow \textsc{Copy}(\mathcal{P}^{(g-1)})$
  Randomly pair the vectors in $\mathcal{O}^{(g)}$
  **for all** paired vectors $(\mathbf{x}^{(a)}, \mathbf{x}^{(b)})$ **do**
    **if** $\textsc{Uniform}(0, 1) < p_c$ **then**
      Apply single-point crossover to $(\mathbf{x}^{(a)}, \mathbf{x}^{(b)})$
    **end if**
  **end for**
  **for all** $\mathbf{x} \in \mathcal{O}^{(g)}$ **do**
    Independently flip each unlocked bit with probability $p_m$
    Set $x_i \leftarrow 1$ for every $i \in L$
    Evaluate $\big(f_1(\mathbf{x}), f_2(\mathbf{x})\big)$
  **end for**
  $\mathcal{P}^{(g)} \leftarrow \textsc{NSGAIII}(\mathcal{P}^{(g-1)} \cup \mathcal{O}^{(g)}, N, R)$
**end for**
$\mathcal{F} \leftarrow \textsc{NonDominatedFront}(\mathcal{P}^{(G)})$
Min–max normalize $f_1$ and $-f_2$ on $\mathcal{F}$ to obtain $\mathbf{z}(\mathbf{x}) = (\widetilde{f}_1(\mathbf{x}), \widetilde{-f_2}(\mathbf{x}))$
$\mathbf{x}_E \leftarrow \arg\max_{\mathbf{x} \in \mathcal{F}} \widetilde{f}_1(\mathbf{x})$; $\mathbf{x}_S \leftarrow \arg\max_{\mathbf{x} \in \mathcal{F}} \widetilde{-f_2}(\mathbf{x})$
**if** $\mathbf{z}(\mathbf{x}_E) = \mathbf{z}(\mathbf{x}_S)$ **then**
  $\mathbf{x}^* \leftarrow \arg\max_{\mathbf{x} \in \mathcal{F}} \left[\widetilde{f}_1(\mathbf{x}) + \widetilde{-f_2}(\mathbf{x})\right]$
**else**
  $\mathbf{x}^* \leftarrow \arg\max_{\mathbf{x} \in \mathcal{F}} d_\perp\Big(\mathbf{z}(\mathbf{x}), \overline{\mathbf{z}(\mathbf{x}_E)\mathbf{z}(\mathbf{x}_S)}\Big)$
**end if**
**return** $\mathbf{x}^*$

##### *Exclusion Rate Computation by Demographic Group.*

To quantify demographic disparities, we computed rule-level exclusion rates stratified by patient subgroups. For each rule $r$ in trial $t$:

$$\text{Exclusion Rate}_{r,g} = \frac{|\{p \in g : p \text{ excluded by } r\}|}{|g|} \tag{S8}$$

where $g$ denotes a demographic subgroup. Subgroups were defined as:

- *Race*: White, Asian, Black or African American (matched via lowercase string comparison)
- *Sex*: Female, Male
- *Age*: 18–50, 50–65, >65 years

Results were aggregated across all trials per cancer type and exported for visualization.

#### B.5 Clinician Annotation and Benchmark Evaluation

For benchmark construction, 249 patient–trial pairs were sampled for criterion-level review and partitioned between two board-certified oncologists. Each pair was labeled once as *eligible*, *ineligible*, or *indeterminate* at the criterion level. Criterion-level annotations were aggregated using the same decision logic as the automated pipeline to obtain a binary trial-level eligibility label. Because the pairs were partitioned rather than independently duplicated, there were no overlapping pair-level annotations or disagreements to adjudicate, and inter-annotator agreement could not be calculated. The absence of duplicate annotation is a limitation of the benchmark.

ASPECT produces three-class criterion-level matching decisions and a binary aggregated trial-level eligibility decision. The SAE model separately produces a continuous trial-level softmax probability. We compared ASPECT with five locally deployable open-source language models—Gemma-7B-IT, Qwen2.5-7B-IT, Llama-3.1-8B-IT, Mistral-7B-IT, and Panacea-7B—on the same clinician-annotated pairs using F1 score. Proprietary API-based systems were not evaluated because patient-level All of Us data could not be transmitted outside the secure Researcher Workbench. A standalone deterministic rule-based system was not included in the quantitative benchmark because applying such a system to the same open-ended free-text criteria and patient-feature inputs would require predefined ontologies or manually authored query mappings.

### C Figures and Tables

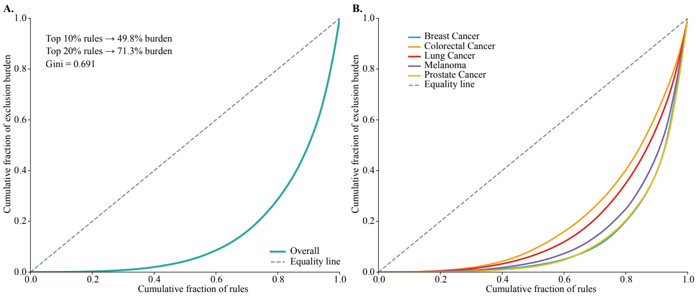


**Fig. S1 Concentration of rule-level exclusion burden in prospective simulation. (A)** Overall Lorenz curve showing the cumulative fraction of exclusion burden as a function of the cumulative fraction of eligibility rules, with rules ordered from least to most exclusionary. Exclusion burden was highly concentrated: the top 10% of rules accounted for 49.8% of total exclusion burden and the top 20% accounted for 71.3% (Gini = 0.691). **(B)** Cancer-specific Lorenz curves showing that this concentration pattern held consistently across breast, colorectal, lung, melanoma, and prostate cancer trials. The dashed diagonal denotes perfect equality, in which all rules would contribute equally to exclusion burden.

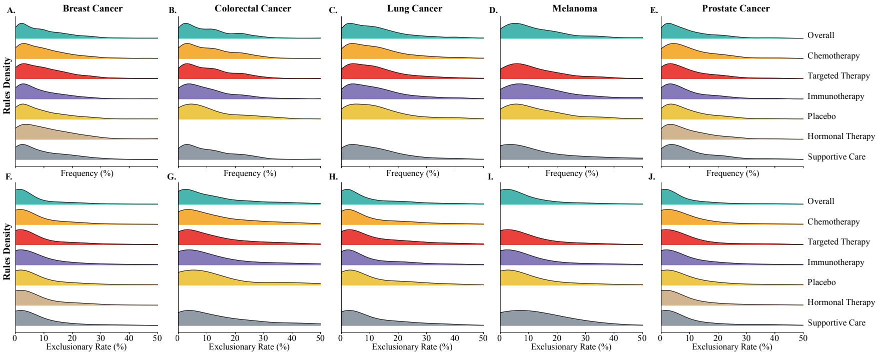


**Fig. S2 Distributions of eligibility rule frequency and exclusionary impact across therapeutic categories and cancer types. (A)**–**(E)** Kernel density estimates showing the distribution of rule frequency (%) across seven therapeutic categories for breast, colorectal, lung, melanoma, and prostate cancer trials. **(F)**–**(J)** Corresponding density plots of rule-level exclusion rates (%), illustrating how often rules within each therapeutic category excluded real-world patients in prospective simulation.

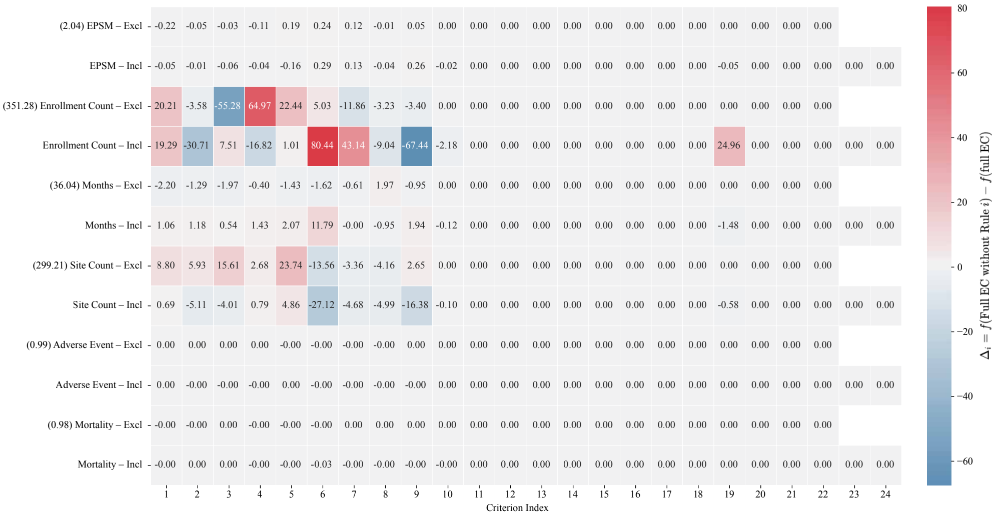


**Fig. S3 Leave-one-out analysis of eligibility criteria impact on predicted trial outcomes for NCT02566993 (ATLANTIS).** Heatmap shows the marginal change in predicted outcomes, $\Delta_i = f(\text{full EC without rule } i) - f(\text{full EC})$, when each eligibility criterion is individually removed from the complete eligibility set. Rows correspond to six predicted outcomes—EPSM, enrollment count, recruitment duration (months), site count, trial-level serious-adverse-event occurrence, and mortality occurrence—each stratified by exclusion (Excl) and inclusion (Incl) criteria. Columns correspond to individual eligibility criteria indexed 1–24. Values in parentheses on the y-axis indicate baseline predictions obtained using the full eligibility set. Red shading indicates that removal of the rule increases the predicted value, whereas blue shading indicates that removal decreases the predicted value.

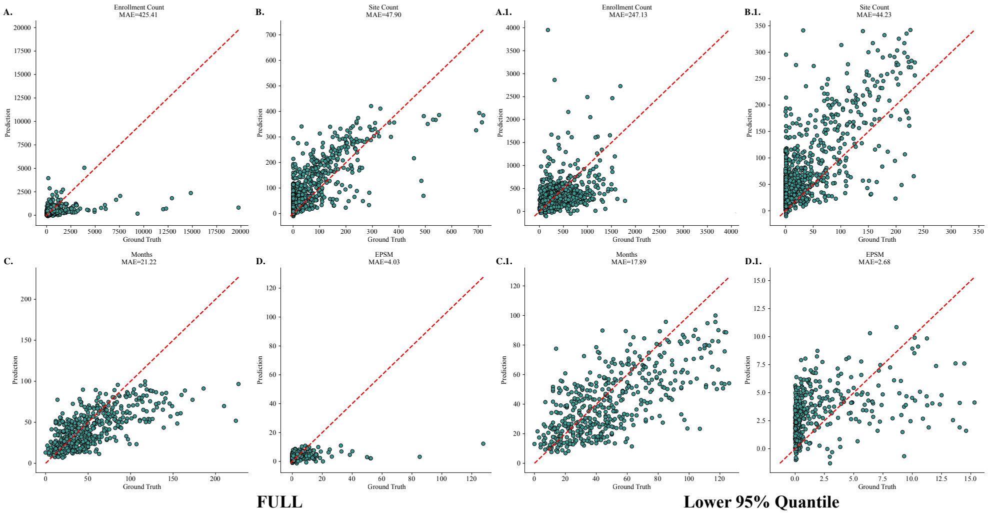


**Fig. S4 Predictive accuracy of trial-level outcome models for enrollment count, site count, recruitment duration, and enrollment per site per month (EPSM).** Panels **(A)**–**(D)** show predicted versus observed values for all Phase 3 oncology trials in the retrospective cohort (full dataset), with separate scatterplots for **(A)** enrollment count, **(B)** site count, **(C)** recruitment duration in months, and **(D)** EPSM. Panels **(A.1)**–**(D.1)** show corresponding performance restricted to the lower 95th percentile to mitigate the influence of extreme outliers. Red dashed lines denote perfect agreement between predicted and observed values, and mean absolute error (MAE) is reported for each outcome.

**Table S4** Historical frequency of laboratory eligibility thresholds across five cancer types.

| | | **Breast Cancer** | | | **Colorectal Cancer** | | | **Lung Cancer** | | | **Melanoma** | | | **Prostate Cancer** | | |
|---|---|---|---|---|---|---|---|---|---|---|---|---|---|---|---|---|
| **Laboratory Test** | **Threshold** | #Trials | Freq | ER | #Trials | Freq | ER | #Trials | Freq | ER | #Trials | Freq | ER | #Trials | Freq | ER |
| Absolute Neutrophil Count ($\times 10^9$/L) | 1.0 | 18 | 0.03 | 2.91 | – | – | – | 6 | 0.01 | 3.29 | – | – | – | – | – | – |
| | 1.2 | 3 | 0.00 | 3.55 | – | – | – | – | – | – | – | – | – | – | – | – |
| | 1.5 | 45 | 0.06 | 4.93 | 24 | 0.07 | 5.33 | 30 | 0.06 | 5.71 | 5 | 0.06 | 3.05 | 15 | 0.05 | 4.12 |
| | 2.0 | 32 | 0.05 | 10.04 | 6 | 0.02 | 9.81 | 18 | 0.04 | 9.89 | – | – | – | – | – | – |
| Platelets ($\times 10^9$/L) | 75 | 20 | 0.03 | 0.69 | – | – | – | 29 | 0.06 | 1.91 | – | – | – | 4 | 0.01 | 0.74 |
| | 100 | 88 | 0.13 | 1.56 | 49 | 0.15 | 2.21 | 52 | 0.11 | 3.66 | 11 | 0.12 | 1.96 | 29 | 0.09 | 1.73 |
| | 150 | 37 | 0.05 | 6.56 | – | – | – | – | – | – | – | – | – | – | – | – |
| Hemoglobin (g/dL) | 8.0 | 2 | 0.00 | 3.03 | 6 | 0.02 | 3.68 | 12 | 0.02 | 4.17 | – | – | – | – | – | – |
| | 9.0 | 28 | 0.04 | 5.28 | 18 | 0.05 | 8.15 | 55 | 0.11 | 10.40 | 4 | 0.04 | 3.25 | 5 | 0.02 | 5.08 |
| | 9.5 | 1 | 0.00 | 7.40 | – | – | – | – | – | – | – | – | – | – | – | – |
| | 10.0 | 19 | 0.03 | 10.29 | 10 | 0.03 | 15.09 | 4 | 0.01 | 19.84 | – | – | – | 13 | 0.04 | 8.69 |
| | 11.0 | 57 | 0.08 | 18.63 | – | – | – | – | – | – | – | – | – | – | – | – |
| Creatinine Clearance (mL/min) | 30 | 8 | 0.01 | 5.54 | 5 | 0.02 | 6.02 | 14 | 0.03 | 2.27 | – | – | – | 3 | 0.01 | 3.05 |
| | 40 | 4 | 0.01 | 8.26 | – | – | – | 18 | 0.04 | 7.58 | – | – | – | – | – | – |
| | 50 | 11 | 0.02 | 19.91 | 8 | 0.02 | 14.54 | 17 | 0.03 | 15.36 | 2 | 0.02 | 12.82 | 2 | 0.01 | 14.10 |
| | 60 | 15 | 0.02 | 30.70 | 2 | 0.01 | 23.31 | 7 | 0.01 | 22.73 | – | – | – | – | – | – |
| White Blood Cells ($\times 10^9$/L) | 2.0 | 1 | 0.00 | 2.08 | 6 | 0.02 | – | – | – | – | 5 | 0.06 | 1.14 | – | – | – |
| | 2.5 | 1 | 0.00 | 2.60 | – | – | – | 4 | 0.01 | 2.07 | 14 | 0.16 | 1.86 | – | – | – |
| | 3.0 | 5 | 0.01 | 3.89 | 14 | 0.04 | 2.78 | 48 | 0.10 | 4.04 | – | – | – | – | – | – |
| | 4.0 | 4 | 0.01 | 11.61 | – | – | – | – | – | – | – | – | – | 1 | 0.00 | 6.64 |
| Serum Creatinine (mg/dL) | 1.5 | 16 | 0.02 | 2.20 | 74 | 0.22 | 7.05 | 33 | 0.07 | 7.34 | 5 | 0.06 | 4.80 | 8 | 0.03 | 8.69 |
| | 2.0 | 30 | 0.04 | 0.94 | 67 | 0.20 | 3.23 | 9 | 0.02 | 3.24 | 1 | 0.01 | 1.80 | 5 | 0.02 | 3.02 |
| | 2.5 | 1 | 0.00 | 0.69 | – | – | – | – | – | – | – | – | – | – | – | – |
| Total Bilirubin (mg/dL) | 1.5 | 25 | 0.04 | 1.55 | – | – | – | – | – | – | 5 | 0.06 | 1.40 | 14 | 0.04 | – |
| | 2.0 | 32 | 0.05 | 0.69 | 7 | 0.02 | 1.87 | 16 | 0.03 | 1.40 | – | – | – | – | – | 1.48 |
| Albumin (g/dL) | 2.5 | 1 | 0.00 | 1.25 | 4 | 0.01 | 3.04 | 4 | 0.01 | 4.16 | 3 | 0.03 | 1.04 | – | – | – |
| | 3.0 | – | – | – | – | – | – | 33 | 0.07 | 11.69 | – | – | – | 3 | 0.01 | 4.54 |
| | 3.5 | – | – | – | – | – | – | – | – | – | – | – | – | 3 | 0.01 | 10.90 |

**Table S5** Structured-data audit of non-lung malignancy-related condition features in the All of Us lung-cancer cohort. The 10 most frequently documented retained condition features are shown.

| **Audit quantity** | **Count** | **Frequent retained condition feature** | **Patients** |
|---|---:|---|---:|
| Lung-cancer cohort patients | 2,336 | Primary malignant neoplasm of female breast | 314 |
| Patients with any retained non-lung malignancy | 1,640 (70.2%) | Primary malignant neoplasm of colon | 179 |
| | | Primary malignant neoplasm of prostate | 168 |
| | | Primary malignant neoplasm of kidney | 168 |
| | | Malignant melanoma of skin | 145 |
| | | Primary malignant neoplasm of thyroid gland | 106 |
| | | Primary malignant neoplasm of bladder | 84 |
| | | Primary malignant neoplasm of pancreas | 73 |
| | | Primary malignant neoplasm of ovary | 60 |
| | | Non-Hodgkin lymphoma | 55 |

**Table S6**: Eligibility criteria locked, additionally retained, or computationally relaxed for NCT02566993 (ATLANTIS) under constrained multi-objective optimization.

| **Category** | **Eligibility criterion** |
|---|---|
| **Locked (20): prespecified trial-defining, ethical, regulatory, or non-negotiable safety constraints** | |
| Demographics | Minimum age $\geq 18$ years. |
| Regulatory | Voluntary written informed consent before any study-specific procedure. |
| Disease definition | Histologically or cytologically confirmed limited- or extensive-stage SCLC that has failed one prior platinum-containing regimen, with a chemotherapy-free interval $\geq 30$ days. |
| Disease definition | Small-cell carcinoma of unknown primary, with or without neuroendocrine features confirmed in metastatic tissue and Ki-67/MIB-1 expression $> 50\%$. |
| Cardiac safety | Left ventricular ejection fraction within the institutional normal range by echocardiography or MUGA. |
| Reproductive safety | Women of childbearing potential must have non-childbearing status or use highly effective contraception through 6 weeks after treatment discontinuation. |

*Continued on next page*

*Table S6 continued from previous page*

| Category | Eligibility criterion |
| --- | --- |
| Reproductive safety | Fertile males with partners of childbearing potential must use condoms during treatment and for 4 months after the last dose. |
| Reproductive safety | Not breast-feeding. |
| Reproductive safety | Not pregnant. |
| Prior therapy | No more than one prior chemotherapy-containing regimen, including re-challenge with the same initial regimen. |
| Prior therapy | Prior receipt of a platinum-containing regimen for SCLC. |
| Prior therapy | No prior treatment with lurbinectedin (PM01183), topotecan, or anthracyclines. |
| Standard of care | Limited-stage patients eligible for local or regional therapy, including PCI or thoracic radiotherapy, must have completed or refused that treatment before randomization. |
| Urgent clinical care | No impending need for palliative radiotherapy or surgery for pathological fracture or medullary compression within 4 weeks before randomization. |
| CNS disease | No symptomatic, steroid-requiring, or progressing CNS involvement during the 4 weeks before randomization. |
| Cardiac safety | No unstable angina, myocardial infarction, congestive heart failure, or clinically significant valvular disease within 1 year before randomization. |
| Cardiac safety | No symptomatic or uncontrolled arrhythmia despite ongoing treatment. |
| Infection | No active infection or increased infection risk associated with external drainage. |
| Pulmonary safety | No confirmed or suspected diffuse interstitial lung disease or pulmonary fibrosis. |
| Infection | No documented or suspected invasive fungal infection requiring systemic treatment within 12 weeks before randomization. |
| **Additionally retained (7): unlocked candidate criteria retained by the optimizer** | |
| Hematologic safety | Hemoglobin $\geq 9.0$ g/dL. |
| Organ function | Adequate hematologic, renal, metabolic, and hepatic function assessed within 7 days, with a 3-day window, before randomization. |
| Hepatic function | Alanine aminotransferase (ALT) $\leq 3\times$ ULN. |
| Hepatic function | Aspartate aminotransferase (AST) $\leq 3\times$ ULN. |
| Renal function | Calculated creatinine clearance $\geq 30$ mL/min. |
| Treatment recovery | At least 3 weeks since prior anticancer treatment, with recovery to Grade $\leq 1$, except for specified toxicities permitted at Grade $\leq 2$. |
| CNS disease | No asymptomatic, non-progressing CNS disease requiring steroid tapering within 2 weeks before randomization. |
| **Computationally relaxed (19): unlocked candidate criteria removed by the optimizer** | |
| Hematologic safety | Absolute neutrophil count $\geq 2.0 \times 10^9$/L. |
| Hematologic safety | Platelet count $\geq 100 \times 10^9$/L. |
| Performance status | ECOG performance status $\leq 2$. |
| Hepatic function | Total bilirubin $\leq 1.5\times$ ULN. |
| Hepatic function | Direct bilirubin $\leq 1.0\times$ ULN. |
| Hepatic function | Albumin $\geq 3.0$ g/dL. |
| Muscle enzymes | Creatine phosphokinase (CPK) $\leq 2.5\times$ ULN. |
| Muscle enzymes | CPK $\leq 5\times$ ULN when the elevation is disease-related. |
| Radiotherapy washout | At least 4 weeks since whole-brain radiotherapy. |
| Radiotherapy washout | At least 2 weeks since prophylactic cranial irradiation. |
| Radiotherapy washout | At least 2 weeks since radiotherapy to any other site. |
| Immune status | No immunodeficiency, including known current or previous HIV infection. |
| Hepatic comorbidity | No ongoing, treatment-requiring, non-neoplastic chronic liver disease. |
| Hepatic comorbidity | Not simultaneously positive for hepatitis B surface antigen and quantitative hepatitis B PCR. |
| Hepatic comorbidity | Not simultaneously positive for hepatitis C antibody and quantitative hepatitis C PCR. |
| Pulmonary status | No intermittent or continuous oxygen requirement within 2 weeks before randomization. |
| Prior malignancy | No second invasive malignancy treated with chemotherapy and/or radiotherapy. |

*Continued on next page*

*Table S6 continued from previous page*

| **Category** | **Eligibility criterion** |
| --- | --- |
| Prior malignancy | No previous malignancy resected with curative intent at least 3 years before randomization and remaining in continuous remission. |
| Protocol compliance | No condition limiting the ability to comply with treatment or protocol requirements. |

**Table S7. Constrained multi-objective optimization results for ATLANTIS and 10 additional Phase 3 trials.** SAE probability is the model-predicted trial-level probability of reported serious-adverse-event occurrence and is not a patient-level toxicity rate.

| Trial | NCT ID | Cancer | Rules# | Locked Rules# | Selected Rules# | Initial Enroll. | Optimized Enroll. | Enroll. Increase (%) | Initial SAE | Optimized SAE |
|---|---|---|---:|---:|---:|---:|---:|---:|---:|---:|
| ATLANTIS | NCT02566993 | Lung | 46 | 20 | 27 | 69 | 243 | 252.2 | 0.989 | 0.986 |
| JAVELIN Lung 200 | NCT02395172 | Lung | 53 | 34 | 39 | 19 | 33 | 73.7 | 0.989 | 0.988 |
| KEYNOTE-598 | NCT03302234 | Lung | 45 | 27 | 33 | 31 | 340 | 996.8 | 0.989 | 0.988 |
| CheckMate 451 | NCT02538666 | Lung | 36 | 29 | 29 | 27 | 60 | 122.2 | 0.989 | 0.988 |
| MA.32 | NCT01101438 | Breast | 54 | 31 | 41 | 206 | 1,466 | 611.7 | 0.987 | 0.986 |
| REACT | NCT02429427 | Breast | 43 | 34 | 38 | 67 | 132 | 97.0 | 0.985 | 0.960 |
| LEAP-017 | NCT04776148 | Colorectal | 77 | 51 | 60 | 47 | 670 | 1,325.5 | 0.988 | 0.987 |
| IMblaze370 | NCT02788279 | Colorectal | 86 | 50 | 60 | 42 | 262 | 523.8 | 0.989 | 0.967 |
| ECHO-301/KEYNOTE-252 | NCT02752074 | Melanoma | 60 | 42 | 50 | 35 | 833 | 2,280.0 | 0.989 | 0.988 |
| CheckMate 915 | NCT03068455 | Melanoma | 38 | 31 | 35 | 126 | 236 | 87.3 | 0.986 | 0.987 |
| VIABLE | NCT02111577 | Prostate | 52 | 34 | 41 | 348 | 1,827 | 425.0 | 0.987 | 0.986 |

**Table S8. Criterion-level dispositions in the selected constrained-MOGA configurations for 10 additional evaluable Phase 3 trials.** Status codes are **L**, prespecified locked criterion retained by construction; **I**, unlocked candidate criterion included by MOGA; and **X**, unlocked candidate criterion excluded by MOGA. Inc and Exc identify original inclusion and exclusion criteria, respectively.

**JAVELIN Lung 200 (NCT02395172)**
*53 rules: 34 locked, 5 included, 14 excluded*

**L** Inc0: min age (years): 18.0.

**X** Inc1: min absolute neutrophil count (10^9/l): 1.5.

**I** Inc2: min platelet count (10^9/l): 100.0.

**X** Inc3: gender: both.

**X** Inc4: min hemoglobin (g/dl): 9.0.

**L** Inc5: the patient has signed written informed consent before any trial related procedure that is not part of standard patient management.

**L** Inc6: the patient has availability of a formalin fixed, paraffin embedded block containing tumor tissue or 7 unstained tumor slides suitable for pd l1 expression assessment.

**L** Inc7: the patient's tumor is determined to be evaluable for pd l1 expression by a central laboratory.

**L** Inc8: the patient has histologically confirmed stage iiib/iv or recurrent non small cell lung cancer (nsclc) and has experienced disease progression.

**L** Inc9: progression during or after a minimum of 2 cycles of 1 course of a platinum based combination therapy for metastatic disease, with continuation or switch maintenance therapy permitted if there was no progression after the initial combination, or progression within 6 months of completion of a platinum based adjuvant, neoadjuvant, or definitive chemotherapy, or concomitant chemoradiation regimen for locally advanced disease.

**L** Inc10: the patient with non squamous cell nsclc of unknown epidermal growth factor receptor (egfr) mutation status will require egfr mutation testing.

**L** Inc11: the patient with a tumor that harbors an activating egfr mutation will not be eligible.

**X** Inc12: min eastern cooperative oncology group performance status (ecog ps): 0.0.

**X** Inc13: max eastern cooperative oncology group performance status (ecog ps): 1.0.

**X** Inc14: min estimated life expectancy (weeks): 12.0.

**X** Inc15: min white blood cell count (10^9/l): 2.5.

**I** Inc16: min lymphocyte count (10^9/l): 0.5.

**I** Inc17: max total bilirubin (times upper limit of normal): 1.5.

**X** Inc18: max aspartate aminotransferase (ast) (times upper limit of normal): 2.5.

**X** Inc19: max alanine aminotransferase (alt) (times upper limit of normal): 2.5.

**X** Inc20: min estimated creatinine clearance (ml/min): 30.0.

**L** Inc21: the patient, if at risk of conception, agrees to use highly effective contraception (methods with a failure rate of less than 1% per year) for at least 28 days prior to first study treatment administration, during study treatment, and for at least 60 days after stopping study treatment.

**L** Inc22: the patient, if randomized to the docetaxel arm and is a woman of childbearing potential, is required to use effective contraception for up to 3 months after docetaxel treatment.

**L** Inc23: the patient, if male, will be advised not to father a child during the 3 months after treatment with docetaxel and will be requested to seek advice on conservation of sperm prior to treatment.

**L** Exc0: the patient is pregnant or lactating.

**I** Exc1: the patient is located in the united states and has a squamous cell histology.

**L** Exc2: the patient has received systemic anticancer therapy after disease progression during or following a platinum based combination.

**L** Exc3: the patient has non squamous cell non small cell lung cancer (nsclc) with egfr mutation(s) and/or anaplastic lymphoma kinase (alk) rearrangement.

**L** Exc4: the patient has unknown alk and/or egfr mutation status and has not undergone testing at screening.

**L** Exc5: the patient has received prior therapy with any antibody or drug targeting t cell coregulatory proteins (immune checkpoints) such as pd 1, pd l1, or cytotoxic t lymphocyte antigen 4 (ctla 4).

**L** Exc6: the patient is receiving concurrent anticancer treatment, such as cytoreductive therapy, radiotherapy (except palliative bone directed radiotherapy), immune therapy, or cytokine therapy (except for erythropoietin).

**X** Exc7: the patient has undergone major surgery for any reason, except diagnostic biopsy, within 4 weeks of randomization.

**L** Exc8: the patient has not fully recovered from major surgery within 4 weeks of randomization.

**L** Exc9: the patient is receiving immunosuppressive agents (such as steroids) for any reason and has not been tapered off these drugs before initiation of the trial treatment, except for patients with adrenal insufficiency who may continue corticosteroids at a physiologic replacement dose equivalent to at least 10 mg prednisone daily.

**L** Exc10: the patient has untreated brain metastases or ongoing neurological symptoms related to brain metastases (sequelae from treatment are acceptable).

**X** Exc11: the patient has had a previous malignant disease (other than nsclc) within the last 5 years, except for basal or squamous cell carcinoma of the skin or carcinoma in situ (bladder, cervical, colorectal, breast).

**L** Exc12: the patient has a history of prior organ transplantation, including allogeneic stem cell transplantation.

**L** Exc13: the patient has significant acute or chronic infections, including a known history of testing positive for human immunodeficiency virus (hiv) or known acquired immunodeficiency syndrome.

**X** Exc14: the patient has hepatitis b virus (hbv) or hepatitis c virus (hcv) infection at screening (positive hbv surface antigen or hcv rna if anti hcv antibody screening test positive).

**L** Exc15: the patient has an active autoimmune disease that might deteriorate when receiving an immunostimulatory agent (except for diabetes type i, vitiligo, psoriasis, hypo or hyperthyroid disease not requiring immunosuppressive treatment).

**L** Exc16: the patient requires hormone replacement with corticosteroids for purposes other than hormonal replacement at doses equivalent to at least 10 mg prednisone per day.

**L** Exc17: the patient is receiving systemic steroids for management of an acute allergic phenomenon and it is not anticipated that the administration will be completed in 14 days, or that the daily dose after 14 days will be at least 10 mg per day of equivalent prednisone.

**L** Exc18: the patient has a known severe hypersensitivity reaction to monoclonal antibodies (grade 3 or higher nci ctcae v4.03), any history of anaphylaxis, or uncontrolled asthma (defined as 3 or more features of partially controlled asthma).

**L** Exc19: the patient has a history of hypersensitivity reaction to taxanes.

**L** Exc20: the patient has a history of hypersensitivity to polysorbate 80 that led to unacceptable toxicity requiring treatment cessation.

**I** Exc21: the patient has persisting toxicity related to prior therapy of grade greater than 1 nci ctcae v4.03 (except neuropathy).

**L** Exc22: the patient has neuropathy of grade 3 or higher.

**X** Exc23: the patient has known alcohol or drug abuse.

**L** Exc24: the patient has clinically significant (active) cardiovascular disease, including cerebral vascular accident or stroke within 6 months prior to enrollment, myocardial infarction within 6 months prior to enrollment, unstable angina, congestive heart failure (new york heart association classification class 2 or higher), or serious uncontrolled cardiac arrhythmia requiring medication.

**L** Exc25: the patient has any other significant disease (for example, inflammatory bowel disease) which, in the opinion of the investigator, might impair the subject's tolerance of trial treatment.

**L** Exc26: the patient has any psychiatric condition that would prohibit the understanding or rendering of informed consent.

**L** Exc27: the patient has received vaccination within 4 weeks of the first dose of avelumab or while on trial, except for administration of inactivated vaccines (for example, inactivated influenza vaccines).

**L** Exc28: the patient has legal incapacity or limited legal capacity.

---

**KEYNOTE-598 (NCT03302234)**
*45 rules: 27 locked, 6 included, 12 excluded*

**L** Inc0: min age (years): 18.0.

**I** Inc1: the patient has a life expectancy of at least 3 months.

**X** Inc2: the patient has an ecog performance status of 0 or 1.

**L** Inc3: the patient has measurable disease per recist 1.1 as assessed by the local site investigator or radiology.

**X** Inc4: min absolute neutrophil count (/microliter): 1500.0.

**I** Inc5: min platelet count (/microliter): 100000.0.

**L** `Inc6`: the patient has provided archival tumor tissue sample or a newly obtained core or excisional biopsy of a tumor lesion not previously irradiated.

**L** `Inc7`: the patient is willing and able to provide written informed consent for the trial.

**L** `Inc8`: the patient has a histologically or cytologically confirmed diagnosis of stage iv metastatic non small cell lung cancer (nsclc) according to ajcc version 8.

**X** `Inc9`: the patient has adequate organ function as indicated by laboratory values collected within 10 days prior to the start of trial treatment.

**X** `Inc10`: the patient has a hemoglobin level of at least 9 grams per deciliter (g/dl) or at least 5.6 millimoles per liter (mmol/l).

**X** `Inc11`: the patient has a serum creatinine level less than or equal to 1.5 times the upper limit of normal (uln) or a calculated creatinine clearance (crcl) of at least 30 milliliters per minute (ml/min) for subjects with creatinine levels greater than 1.5 times the institutional uln.

**X** `Inc12`: the patient has a total bilirubin level less than or equal to 1.5 times the upper limit of normal (uln) or a direct bilirubin level less than or equal to uln for subjects with total bilirubin levels greater than 1.5 times uln.

**I** `Inc13`: the patient has ast (sgot) and alt (sgpt) levels less than or equal to 2.5 times the upper limit of normal (uln).

**I** `Inc14`: the patient has inr or pt or aptt or ptt less than or equal to 1.5 times the upper limit of normal (uln) unless receiving anticoagulant therapy, in which case pt/inr or aptt/ptt must be within the therapeutic range for intended use of anticoagulants.

**L** `Inc15`: the patient's tumor demonstrates pd l1 expression in at least 50% of tumor cells (tps $\geq$50%) as assessed by ihc using an fda approved test (22c3 pharmdx [dako] assay) at a central laboratory.

**L** `Inc16`: the patient is female of childbearing potential and has a negative serum pregnancy test within 72 hours prior to receiving the first dose of study medication.

**L** `Inc17`: the patient is female and is not pregnant, not breastfeeding, and either not considered to be a woman of childbearing potential or, if of childbearing potential, agrees to follow contraceptive guidance during the treatment period and for at least 120 days after the last dose of study treatment.

**I** `Inc18`: the patient is male and, as of amendment 06, is not required to use contraception or refrain from sperm donation during the treatment period and for at least 120 days after the last dose of study treatment.

**L** `Exc0`: active tuberculosis: present.

**L** `Exc1`: the patient has had an allogeneic tissue or solid organ transplant.

**L** `Exc2`: the patient has a history or current evidence of any condition, therapy, or laboratory abnormality that might confound the results of the trial, interfere with participation for the full duration of the trial, or is not in the best interest of the patient to participate, in the opinion of the treating investigator.

**L** `Exc3`: the patient has an active infection requiring systemic therapy.

**L** `Exc4`: the patient has an active autoimmune disease that has required systemic treatment in the past 2 years.

**X** `Exc5`: hiv infection: present.

**L** `Exc6`: the patient has received lung radiation therapy of more than 30 gy within 6 months of the first dose of trial treatment.

**L** `Exc7`: the patient has received prior systemic chemotherapy or other targeted or biological antineoplastic therapy for stage iv metastatic nsclc.

**L** `Exc8`: the patient has a tumor that harbors an egfr sensitizing (activating) mutation or an alk translocation.

**X** `Exc9`: the patient is currently participating in or has participated in a trial of an investigational agent or has used an investigational device within 4 weeks prior to the first dose of trial treatment.

**L** `Exc10`: the patient has received prior therapy with an anti pd 1, anti pd l1, or anti pd l2 agent or with an agent directed to another stimulatory or coinhibitory t cell receptor (such as ctla 4, ox40, or cd137).

**X** `Exc11`: the patient has received prior radiotherapy within 2 weeks of the start of trial treatment.

**L** `Exc12`: the patient's nsclc can be treated with curative intent with surgical resection, localized radiotherapy, or chemoradiation.

**L** `Exc13`: the patient has a tumor specimen that is not evaluable for pd l1 expression.

**L** `Exc14`: the patient is receiving systemic steroid therapy within 7 days prior to the first dose of trial treatment or is receiving any other form of immunosuppressive medication.

**X** `Exc15`: the patient has a known additional malignancy that is progressing or has required active treatment within the past 3 years.

**L** `Exc16`: the patient has known untreated cns metastases and/or carcinomatous meningitis.

**L** `Exc17`: the patient has a diagnosis of immunodeficiency or is receiving chronic systemic steroid therapy at doses exceeding 10 mg daily of prednisone equivalent or any other form of immunosuppressive therapy within 7 days prior to the first dose of trial drug.

**L** `Exc18`: the patient has a history of (noninfectious) pneumonitis that required systemic steroids or current pneumonitis or interstitial lung disease.

**L** `Exc19`: the patient has received a live vaccine within 30 days prior to the first dose of trial treatment.

**X** `Exc20`: the patient has a known history of hepatitis b (defined as hepatitis b surface antigen [hbsag] reactive) or known active hepatitis c virus infection (defined as hepatitis c virus rna [qualitative] is detected).

**X** `Exc21`: the patient has known psychiatric or substance abuse disorders that would interfere with cooperating with the requirements of the trial.

**I** `Exc22`: the patient is, at the time of signing informed consent, a regular user (including recreational use) of any illicit drugs or has had a recent history (within the last year) of substance abuse (including alcohol).

**L** `Exc23`: the patient is pregnant or breastfeeding, or expecting to conceive or father children within the projected duration of the trial, starting with the screening visit through 120 days after the last dose of pembrolizumab or 90 days after the last dose of ipilimumab.

**L** `Exc24`: the patient has severe hypersensitivity (grade 3 or higher) to pembrolizumab and/or any of its excipients and/or to ipilimumab and/or any of its excipients.

**L** `Exc25`: the patient has a known ros1 mutation if treatment and testing for ros1 is approved and accessible.

##### CheckMate 451 (NCT02538666)

*36 rules: 29 locked, 0 included, 7 excluded*

**X** `Inc0`: the patient has an ecog performance status of 0 or 1.

**L** `Inc1`: the patient has histologically or cytologically confirmed small cell lung cancer (sclc) from brushing, washing, or needle aspiration, but not from sputum cytology alone.

**L** `Inc2`: t any, n any, m1a/b) according to nccn and ajcc 7th edition.

**L** `Inc3`: the patient has received 4 cycles of platinum-based first-line chemotherapy with an ongoing response of complete response (cr), partial response (pr), or stable disease (sd).

**L** `Inc4`: the patient has received an acceptable chemotherapy regimen, which includes cisplatin or carboplatin combined with etoposide or irinotecan.

**L** `Inc5`: the patient may have received only 3 cycles of platinum-based chemotherapy if there is an ongoing partial response (pr) or complete response (cr) after the third cycle.

**L** `Inc6`: the patient is not eligible if more than 4 cycles of platinum-based chemotherapy have been received.

**L** `Inc7`: the patient is randomized within 9 weeks (63 days) from the last dose of platinum-based chemotherapy.

**L** `Inc8`: the patient, if having received prophylactic cranial irradiation (pci) or brain radiotherapy (rt), is randomized within 11 weeks (77 days) from the last dose of chemotherapy.

**L** `Inc9`: the patient will not start study therapy less than 3 weeks (21 days) after the last dose of chemotherapy.

**L** `Inc10`: the patient will not start blinded therapy less than 2 weeks (14 days) after radiotherapy.

**L** `Inc11`: the patient must submit a formalin-fixed, paraffin-embedded (ffpe) tumor tissue block or 10 unstained slides (archival or recent) for biomarker evaluation.

**L** `Inc12`: the patient may submit fewer than 10 unstained slides for biomarker evaluation upon review.

**L** `Inc13`: the patient may have ebus-guided biopsies submitted, although these are less preferred.

**L** `Exc0`: carcinomatous meningitis: present.

**X** `Exc1`: max hemoglobin level (g/dl): 8.0.

**L** `Exc2`: the patient is a prisoner or is involuntarily incarcerated.

**L** `Exc3`: the patient has symptomatic central nervous system metastases, unless the prior brain metastases are asymptomatic, not on steroids, radiation therapy, or anticonvulsants, and are stable.

**L** `Exc4`: the patient is receiving consolidative chest radiation.

**L** `Exc5`: uncontrolled pleural effusion: present.

**L** `Exc6`: the patient is pregnant or breastfeeding.

**L** `Exc7`: the patient has an active or suspected autoimmune disease requiring immunosuppressive therapy, except for type 1 diabetes mellitus, vitiligo, psoriasis, or alopecia not requiring systemic treatment.

**L** `Exc8`: the patient is receiving systemic corticosteroids at a dose greater than 10 mg prednisone daily within 14 days before randomization.

**L** `Exc9`: the patient has received prior treatment with anti pd 1, pd l1, pd l2, ctla 4, or cd137 antibodies, such as ipilimumab.

**L** `Exc10`: the patient has symptomatic interstitial lung disease.

**X** `Exc11`: the patient has had a previous malignancy within 2 years, unless it was an in situ cancer or the patient is in complete remission without ongoing therapy.

**L** `Exc12`: the patient has any condition that increases the risk of study drug administration or interferes with safety interpretation.

**L** `Exc13`: the patient has not recovered from major surgery or trauma at least 14 days before dosing.

**L** `Exc14`: the patient is positive for hepatitis b, hepatitis c, or hiv, including hbv surface antigen positive, hcv rna positive, or has a history of aids.

**X** `Exc15`: max absolute neutrophil count ($/mm^3$): 1000.0.

**X** `Exc16`: max platelet count ($/mm^3$): 100000.0.

**X** `Exc17`: the patient has hepatic dysfunction, defined as bilirubin greater than or equal to 1.5 times the upper limit of normal (or greater than or equal to 3 times the upper limit of normal unless due to gilbert's syndrome), or ast or alt greater than or equal to 2.5 times the upper limit of normal (or 5 times the upper limit of normal with liver metastases).

**L** `Exc18`: the patient has elevated pancreatic enzymes, defined as lipase or amylase greater than 1.5 times the upper limit of normal with clinical signs of pancreatitis.

**L** `Exc19`: the patient has a history of hypersensitivity to the study drug or its components.

**L** `Exc20`: the patient is under compulsory detention for psychiatric or infectious disease.

**X** `Exc21`: the patient has used botanical or traditional supplements intended for disease treatment within 2 weeks prior to enrollment.

---

##### MA.32 (NCT01101438)

*54 rules: 31 locked, 10 included, 13 excluded*

**L** `Inc0`: min age (years): 18.0.

**X** `Inc1`: max age (years): 75.0.

**L** `Inc2`: the patient has histologically confirmed invasive breast cancer.

**L** `Inc3`: the patient is enrolled in the trial within 12 months after the first histologic diagnosis of invasive breast cancer.

**L** `Inc4`: the patient may have a core biopsy interpreted as invasive cancer, which meets the diagnostic criterion.

**L** `Inc5`: the patient has a tnm stage (ajcc version 7) that matches one of the eligible combinations specified in the protocol.

**L** `Inc6`: the patient, if receiving neoadjuvant therapy, has no evidence of clinical t4 disease prior to chemotherapy and surgery.

**X** `Inc7`: the patient may have bilateral breast carcinoma if the diagnoses are synchronous (within 3 months of one another), at least one carcinoma meets eligibility, and neither violates eligibility criteria.

**L** `Inc8`: the patient has had sentinel lymph node biopsy and/or axillary lymph node dissection.

**L** `Inc9`: the patient may have sentinel lymph node biopsy alone if the biopsy is negative (pn0), or positive for isolated tumour cells only (pn0 (i+)), or if clinically node negative with t1-2 tumours and sentinel lymph node biopsy positive in fewer than 2 lymph nodes without extra-capsular extension or matted nodes, and is undergoing breast conserving surgery and tangential whole breast irradiation (excluding those treated with neoadjuvant systemic therapy).

**L** `Inc10`: the patient has completed definitive surgery and/or chemotherapy at least 4 weeks prior to randomization.

**L** `Inc11`: the patient has surgical margins clear of invasive carcinoma.

**X** `Inc12`: the patient may have microscopic residual ductal in situ disease at lumpectomy or mastectomy margins if further excision is not undertaken, provided that breast or chest wall irradiation and a boost to the tumour bed is delivered.

**I** `Inc13`: the patient may have in situ lobular disease at the margin.

**L** `Inc14`: pt1c, pn0 and negative estrogen and progesterone receptors and her2 negative; or pt2n0 and at least one of the following: histologic grade 3, lymphovascular invasion, negative estrogen and progesterone receptors, her2 positive, oncotype dx recurrence score greater than 25, or if oncotype dx recurrence score is not available, ki67 greater than 14%; or pt3, pn0; or pt1-3, pn1-3.

**L** `Inc15`: the patient, if neoadjuvant, is eligible based on ctnm with the same eligible tnm combinations as adjuvant patients.

**L** `Inc16`: the patient has known estrogen and progesterone receptor status.

**L** `Inc17`: the patient is considered receptor positive by immunohistochemistry if at least 1% of tumour nuclei are positive in the presence of expected reactivity of internal and external controls.

**L** `Inc18`: the patient has known her2 status, defined as positive if there is 3+ over-expression by ihc in more than 30% of invasive tumour cells, or her2 gene amplification by fish/cish with more than 6 her2 gene copies per nucleus, or a fish/cish ratio of her2 gene copies to chromosome 17 signals greater than 2.2; all other results are considered negative.

**I** `Inc19`: the patient has had a bilateral mammogram within 12 months prior to randomization, unless the initial surgery was a total mastectomy, in which case only a mammogram of the remaining breast is required.

**X** `Inc20`: the patient, if has had bilateral total mastectomies and no mammogram within 12 months prior to randomization, has had a physical examination of the chest wall to ensure no residual or recurrent disease at the time of randomization.

**L** `Inc21`: the patient has had investigations including chest x-ray or ct chest, bone scan (with radiographs of suspicious areas), and abdominal ultrasound or liver scan or ct abdomen performed between the first histologic diagnosis and the time of randomization.

**L** `Inc22`: the patient has had a mandatory chest x-ray (2 view) or chest ct.

**X** `Inc23`: the patient has had bone scans (with x-rays of abnormal areas) only if there are signs or symptoms of metastatic disease.

**X** `Inc24`: the patient has had abdominal imaging only if there are signs or symptoms of metastatic disease.

**X** `Inc25`: the patient has had hematology investigations (wbc, granulocytes, platelets, hemoglobin) completed within 28 days prior to randomization and results are available.

**X** `Inc26`: the patient has had biochemistry investigations completed within 28 days prior to randomization and values are within protocol parameters.

**X** `Inc27`: the patient has ast less than 1.8 times the upper limit of normal (uln).

**I** `Inc28`: the patient has alt less than 1.8 times the upper limit of normal (uln).

**I** `Inc29`: the patient has alkaline phosphatase less than 2 times the upper limit of normal (uln).

**X** `Inc30`: max serum creatinine ($\mu$mol/l): 115.0.

**X** `Inc31`: the patient has serum bilirubin less than the institution's upper limit of normal, except for subjects with gilbert's disease who are eligible despite elevated serum bilirubin.

**X** `Inc32`: the patient has an ecog performance status of 0, 1, or 2 at baseline evaluation within 28 days prior to randomization.

**I** `Inc33`: min life expectancy (years): 5.0.

**I** `Inc34`: the patient is accessible for treatment and follow-up, and will be available for complete documentation of treatment, adverse events, and follow-up.

**I** `Inc35`: the patient will begin protocol treatment within 10 working days of randomization.

**L** `Inc36`: the patient has provided informed consent according to local institutional and/or university human experimentation committee requirements, and has signed the consent form prior to randomization or registration.

**L** `Inc37`: the patient has given permission for the cctg and monitoring agencies to review patient records.

**I** `Inc38`: the patient is able (sufficiently fluent) and willing to complete the quality of life (eortc qlq c-30 and trial specific checklist) in english or french, and the baseline assessment has been completed at the time of enrolment.

**I** `Inc39`: the patient, if english-speaking and has completed the quality of life questionnaire, is able (sufficiently fluent) and willing to complete the nurses health study ii physical activity questionnaire and block alive screener in english, and the baseline assessment has been completed at the time of enrolment.

**I** `Exc0`: the patient has a history of other malignancies, except for adequately treated non melanoma skin cancer, curatively treated in situ cancer of the cervix, or other solid tumours curatively treated with no evidence of disease for more than 5 years.

**L** `Exc1`: locally recurrent or metastatic breast carcinoma: present.

**L** `Exc2`: the patient has a history of prior invasive breast cancer at any time.

**X** `Exc3`: the patient has a history of prior ductal carcinoma in situ (dcis) only in either breast, provided the dcis has been curatively treated including surgery, radiotherapy, and/or tamoxifen.

**L** `Exc4`: the patient has unknown axillary node status.

**L** `Exc5`: diabetes: present.

**L** `Exc6`: min baseline fasting glucose (mmol/l): 7.0.

**L** `Exc7`: hypersensitivity or intolerance to metformin: present.

**L** `Exc8`: the patient has any condition associated with increased risk of metformin associated lactic acidosis, such as congestive heart failure defined as new york heart association (nyha) class iii or iv functional status, history of acidosis of any type, or habitual intake of 3 or more alcoholic beverages per day.

**L** `Exc9`: the patient is currently taking metformin, sulfonylureas, thiazolidinediones, or insulin for any reason.

**L** `Exc10`: the patient is currently pregnant, planning pregnancy, or lactating if the patient is a woman of child bearing potential.

**L** `Exc11`: the patient is a man who plans to father a child.

**L** `Exc12`: the patient is not using an effective method of birth control while on study treatment.

**L** `Exc13`: the patient is concurrently participating in or planning to participate in randomized trials of weight loss or exercise interventions, or trials targeting insulin, igf 1 or their receptors, or involving pi3k inhibitors at the time of randomization.

---

##### REACT (NCT02429427)

*43 rules: 34 locked, 4 included, 5 excluded*

**I** `Inc0`: gender: female.

**L** `Inc1`: min age (years): 18.0.

**L** `Inc2`: the patient has completely resected (with a margin of at least 1 mm), histologically or cytologically proven unilateral breast cancer.

**L** `Inc3`: the patient has received at least 4 cycles of (neo)adjuvant chemotherapy if such chemotherapy has been administered.

**L** `Inc4`: the patient has completed chemotherapy prior to study entry.

**L** `Inc5`: the patient is hormone receptor negative and has received prior chemotherapy.

**L** `Inc6`: within 3 months of the end of definitive breast surgery, between 3 weeks and 4 months after day 1 of the last cycle of adjuvant chemotherapy, or within 6 weeks of the end of radiotherapy.

**I** `Inc7`: the patient has a world health organisation (who) performance status of 0 or 1.

**X** `Inc8`: the patient has pre-treatment haematology and biochemistry values within acceptable local limits, including haemoglobin as per local ranges, white blood cell count of at least 3.0 × 10^9 /l or absolute neutrophil count of at least 1.5 × 10^9 /l, platelets of at least 100 × 10^9 /l, serum bilirubin less than 1.5 times the upper normal limit, alkaline phosphatase less than or equal to 1.5 times the upper normal limit, and serum creatinine less than 1.5 times the upper normal limit.

**L** `Inc9`: the patient has a negative pregnancy test if of child-bearing potential.

**L** `Inc10`: the patient has a normal baseline ecg and normal clinical cardiovascular assessment after completion of all (neo)adjuvant chemotherapy.

**L** `Inc11`: the patient has no previous or current evidence of metastatic disease.

**I** `Inc12`: the patient is accessible for and consents to long-term follow-up.

**L** `Inc13`: the patient has provided written informed consent prior to commencement of specific protocol procedures, as documented according to local regulatory requirements.

**L** `Exc0`: pregnancy status: yes.

**L** `Exc1`: the patient is lactating.

**L** `Exc2`: the patient has node negative, t1, grade 1 breast cancer.

**L** `Exc3`: the patient has unresectable, metastatic or bilateral breast cancer.

**L** `Exc4`: the patient has active or previous peptic ulceration or gastrointestinal bleeding in the last year.

**L** `Exc5`: the patient has active or previous history of inflammatory bowel disease.

**L** `Exc6`: the patient has a past history of adverse reaction or hypersensitivity to nsaids, including celecoxib and salicylates, or sulphonamides.

**L** `Exc7`: the patient is on current or planned chronic nsaids therapy, except low dose aspirin $\leq$ 100 mg once daily or 325 mg every other day.

**L** `Exc8`: the patient is on chronic use of nsaids defined as a frequency of 1 or more a day, for more than a total of 6 weeks per year.

**L** `Exc9`: the patient is on current or long-term use of oral corticosteroids.

**L** `Exc10`: the patient has known or suspected congestive heart failure greater than nyha class i.

**L** `Exc11`: coronary heart disease: present.

**L** `Exc12`: the patient has a previous history of myocardial infarction.

**L** `Exc13`: the patient has uncontrolled arterial hypertension, defined as blood pressure greater than 160/90 mmhg under treatment with two anti-hypertensive drugs.

**L** `Exc14`: the patient has rhythm abnormalities requiring permanent treatment.

**I** `Exc15`: the patient has diabetes controlled by diet and oral medication.

**X** `Exc16`: insulin dependent diabetes: present.

**L** `Exc17`: the patient has a past history of stroke or transient ischemic attack.

**L** `Exc18`: the patient has symptomatic peripheral vascular disease.

**L** `Exc19`: carotid disease: present.

**L** `Exc20`: the patient was previously entered into an adjuvant chemotherapy trial for which approval for entry into react has not been granted by the steering committee or management group of the other trial.

**L** `Exc21`: the patient has unknown estrogen receptor (er) status.

**L** `Exc22`: the patient is her2+++ or fish positive, or has unknown her2 status.

**L** `Exc23`: the patient is hormone receptor (hr) negative and has not received (neo)adjuvant chemotherapy.

**X** `Exc24`: the patient has used hormone replacement therapy within the last 6 weeks.

**L** `Exc25`: the patient is a woman of childbearing potential unwilling or unable to use adequate non-hormonal contraception.

**X** `Exc26`: the patient has previous or concomitant malignancies except adequately treated squamous cell or basal cell carcinoma of the skin, in situ carcinoma of the cervix, or dcis/lcis of the breast, unless there has been a disease-free interval of 10 years or more.

**L** `Exc27`: the patient has psychiatric or addictive disorders which could preclude obtaining informed consent.

**X** `Exc28`: the patient has clinical evidence of severe osteoporosis and/or history of osteoporotic fracture.

---

##### LEAP-017 (NCT04776148)

*77 rules: 51 locked, 9 included, 17 excluded*

**I** `Inc0`: gender: both.

**L** `Inc1`: min age (years): 18.0.

**I** `Inc2`: min absolute neutrophil count (/$\mu$l): 1500.0.

**X** `Inc3`: min platelet count (/$\mu$l): 100000.0.

**X** `Inc4`: min hemoglobin (g/dl): 9.0.

**X** `Inc5`: min hemoglobin (mmol/l): 5.6.

**X** `Inc6`: min albumin (g/dl): 3.0.

**L** `Inc7`: the patient has a histologically or cytologically confirmed diagnosis of unresectable and metastatic colorectal adenocarcinoma (stage iv a, b, or c as defined by ajcc 8th edition).

**L** `Inc8`: the patient's tumor is determined to be not msi-h/dmmr by local testing.

**L** `Inc9`: the patient has been previously treated for their disease and has shown disease progression as defined by recist 1.1 on or after, or could not tolerate standard treatment.

**L** `Inc10`: fluoropyrimidine, irinotecan, and oxaliplatin.

**L** `Inc11`: the patient may have received capecitabine as equivalent to fluoropyrimidine in prior therapy.

**L** `Inc12`: the patient may have received fluoropyrimidine, oxaliplatin, and irinotecan as part of the same and only chemotherapy regimen (e.g., folfoxiri or folfirinox).

**L** `Inc13`: the patient may have received prior therapy with or without an anti-vegf monoclonal antibody (bevacizumab).

**L** `Inc14`: the patient may have received anti-egfr monoclonal antibodies (cetuximab or panitumumab) if ras (kras/nras) wild-type.

**L** `Inc15`: the patient with ras (kras/nras) wild-type colorectal cancer lesions who may not have been treated with anti-egfr monoclonal antibodies based on local guidelines are eligible.

**L** `Inc16`: the patient with circulating tumor dna ras mutation but ras mutation negative in tissue may enroll before anti-egfr monoclonal antibody administration.

**L** `Inc17`: the patient with braf v600e mutated metastatic colorectal cancer may have received a braf inhibitor in combination with cetuximab with or without binimetinib.

**L** `Inc18`: the patient has measurable disease per recist 1.1 assessed by the investigator.

**X** `Inc19`: brain metastases: not present.

**X** `Inc20`: the patient has provided to a designated central laboratory an archival tumor tissue sample or a newly obtained core, incisional, or excisional biopsy of a tumor lesion which has not been previously irradiated.

**X** `Inc21`: the patient has an ecog performance status of 0 to 1 within 3 days prior to randomization.

**X** `Inc22`: the patient has a life expectancy of at least 3 months based on investigator assessment.

**L** `Inc23`: the patient has the ability to swallow capsules or ingest a suspension orally or by a feeding tube.

**X** `Inc24`: max systolic blood pressure (mm hg): 150.0.

**X** `Inc25`: max diastolic blood pressure (mm hg): 90.0.

**X** `Inc26`: the patient has adequately controlled blood pressure with or without antihypertensive medications, defined as blood pressure $\leq$150/90 mm hg with no change in antihypertensive medications within 1 week prior to randomization.

**X** `Inc27`: the patient has adequate organ function as defined by the following laboratory values collected within 3 days prior to the start of study intervention.

**X** `Inc28`: the patient has creatinine $\leq$1.5 × upper limit of normal (uln) or measured or calculated creatinine clearance $\geq$30 ml/min for creatinine levels $>$1.5 × institutional uln.

**X** `Inc29`: the patient has total bilirubin $\leq$1.5 × uln or direct bilirubin $\leq$uln for participants with total bilirubin levels $>$1.5 × uln.

**I** `Inc30`: the patient has ast (sgot) and alt (sgpt) $\leq$2.5 × uln ($\leq$5 × uln for participants with liver metastases).

**X** `Inc31`: the patient has inr or pt and aptt $\leq$1.5 × uln unless receiving anticoagulant therapy, as long as pt or aptt is within the therapeutic range of intended use of anticoagulants.

**L** `Inc32`: the male patient agrees to refrain from donating sperm during the intervention period and for at least 90 days after the last dose of regorafenib or tas-102 and at least 7 days after the last dose of lenvatinib.

**L** `Inc33`: the male patient agrees to be abstinent from heterosexual intercourse as their preferred and usual lifestyle or to use contraception unless confirmed to be azoospermic.

**L** `Inc34`: the male patient agrees to use a male condom plus partner use of an additional contraceptive method when having penile vaginal intercourse with a woman of childbearing potential who is not currently pregnant.

**L** `Inc35`: the male patient with a pregnant or breastfeeding partner agrees to remain abstinent from penile vaginal intercourse or use a male condom during each episode of penile vaginal penetration.

**L** `Inc36`: the male patient's contraceptive use is consistent with local regulations regarding methods of contraception for those participating in clinical studies.

**L** `Inc37`: the male patient's contraception period continues for at least 7 days after discontinuation of lenvatinib.

**L** `Inc38`: the female patient is not pregnant or breastfeeding.

**L** `Inc39`: the female patient is not a woman of childbearing potential or is a woman of childbearing potential and using a highly effective contraceptive method (failure rate $<1\%$ per year) with low user dependency or is abstinent from heterosexual intercourse as their preferred and usual lifestyle during the intervention period and for at least 30 days after the last dose of lenvatinib, 120 days after the last dose of pembrolizumab (whichever is last), and 180 days after the last dose of regorafenib or tas-102.

**L** `Inc40`: the female patient agrees not to donate eggs (ova, oocytes) to others or freeze/store for her own use for the purpose of reproduction during the contraception period.

**L** `Inc41`: the woman of childbearing potential must have a negative highly sensitive pregnancy test (urine or serum as required by local regulations) within 24 hours before the first dose of study intervention.

**L** `Inc42`: the woman of childbearing potential must abstain from breastfeeding during the study intervention period and for at least 120 days after study intervention.

**L** `Inc43`: the investigator is responsible for review of the female patient's medical history, menstrual history, and recent sexual activity to decrease the risk for inclusion of a woman with an early undetected pregnancy.

**L** `Inc44`: the female patient's contraceptive use is consistent with local regulations regarding methods of contraception for those participating in clinical studies.

**L** `Exc0`: the patient has a history or current evidence of any condition, therapy, or laboratory abnormality that might confound the results of the study, interfere with participation for the full duration of the study, or is not in the best interest of the patient to participate, in the opinion of the treating investigator.

**L** `Exc1`: the patient has an active infection requiring systemic therapy.

**L** `Exc2`: the patient has a tumor that is msi-h/dmmr as determined by local testing.

**L** `Exc3`: the patient has a gastrointestinal condition, such as malabsorption, that might affect the absorption of the study drug.

**L** `Exc4`: the patient has present or progressive accumulation of pleural, ascitic, or pericardial fluid requiring drainage or diuretic drugs within 2 weeks prior to enrollment.

**L** `Exc5`: the patient has radiographic evidence of encasement or invasion of a major blood vessel or intratumoral cavitation.

**L** `Exc6`: the patient has clinically significant hemoptysis or tumor bleeding within 2 weeks prior to the first dose of study drug.

**L** `Exc7`: the patient has clinically significant cardiovascular disease within 12 months from first dose of study intervention, including new york heart association class iii or iv congestive heart failure, unstable angina, myocardial infarction, cerebral vascular accident, or cardiac arrhythmia associated with hemodynamic instability.

**L** `Exc8`: the patient has a history of arterial thromboembolism within 12 months of start of study drug.

**X** `Exc9`: min urine protein (gram/24 hours): 1.0.

**L** `Exc10`: max qtc interval (milliseconds): 480.0.

**L** `Exc11`: the patient has left ventricular ejection fraction (lvef) below the institutional or local laboratory normal range as determined by muga or echo.

**X** `Exc12`: the patient has a known additional malignancy that is progressing or has required active treatment within the past 3 years, except for early stage cancers treated with curative intent, basal cell carcinoma of the skin, squamous cell carcinoma of the skin, in situ cervical cancer, or in situ breast cancer that has undergone potentially curative therapy.

**L** `Exc13`: the patient has a serious non-healing wound, ulcer, or bone fracture.

**L** `Exc14`: the patient has had major surgery within 3 weeks prior to first dose of study interventions and has not recovered adequately from the procedure and/or any complications.

**I** `Exc15`: the patient has received biologic response modifiers, such as granulocyte colony stimulating factor, within 4 weeks before study entry, except for chronic erythropoietin therapy with no dose adjustments within 2 months before first dose of study treatment.

**L** `Exc16`: the patient has preexisting grade 3 or higher gastrointestinal or nongastrointestinal fistula.

**L** `Exc17`: the patient has received prior treatment with a combination of an anti pd 1, anti pd l1, or anti pd l2 agent with anti vegf monoclonal antibodies or vegfr inhibitors, except when combined with anti ctla 4 agent as a prior line of treatment.

**L** `Exc18`: the patient has previously received regorafenib or tas 102.

**I** `Exc19`: the patient has received prior systemic anti cancer therapy, including investigational agents, within 28 days prior to randomization and has not recovered from all adverse events due to previous therapies to grade 1 or baseline, except for grade 2 neuropathy or endocrine related adverse events grade 2 or lower requiring treatment or hormone replacement.

**L** `Exc20`: the patient has received prior radiotherapy within 2 weeks of start of study intervention and has not recovered from all radiation related toxicities, requires corticosteroids, or has had radiation pneumonitis.

**L** `Exc21`: the patient has received a live or live attenuated vaccine within 30 days prior to the first dose of study intervention.

**L** `Exc22`: the patient has known intolerance to lenvatinib, regorafenib, or tas 102 and/or any of their excipients.

**I** `Exc23`: the patient is currently participating in or has participated in a study of an investigational agent or has used an investigational device within 28 days prior to the first dose of study intervention, unless in the follow up phase and 28 days have passed since the last dose.

**L** `Exc24`: the patient has known central nervous system metastases and/or carcinomatous meningitis.

**L** `Exc25`: the patient has severe hypersensitivity (grade 3 or higher) to pembrolizumab and/or any of its excipients.

**L** `Exc26`: the patient has an active autoimmune disease that has required systemic treatment in the past 2 years, except for replacement therapy such as thyroxine, insulin, or physiologic corticosteroid replacement therapy for adrenal or pituitary insufficiency.

**L** `Exc27`: the patient has a diagnosis of immunodeficiency or is receiving chronic systemic steroid therapy exceeding 10 mg daily of prednisone equivalent or any other form of immunosuppressive therapy within 7 days prior to the first dose of study medication.

**L** `Exc28`: the patient has a history of non infectious pneumonitis that required steroids or has current pneumonitis.

**I** `Exc29`: the patient has a known history of hiv infection.

**I** `Exc30`: the patient has a known history of hepatitis b (defined as hbsag reactive) or known active hepatitis c virus infection (defined as hcv rna [qualitative] is detected).

**I** `Exc31`: the patient has a known psychiatric or substance abuse disorder that would interfere with the ability to cooperate with the requirements of the study.

---

##### IMblaze370 (NCT02788279)

*86 rules: 50 locked, 10 included, 26 excluded*

**L** `Inc0`: min age (years): 18.0.

**X** `Inc1`: min hemoglobin (g/dl): 9.0.

**X** `Inc2`: min life expectancy (months): 3.0.

**X** `Inc3`: min creatinine clearance (ml/min): 30.0.

**X** `Inc4`: min platelet count (/mm3): 100000.0.

**L** `Inc5`: the patient has histologically confirmed adenocarcinoma originating from the colon or rectum at stage iv according to the american joint committee on cancer 7th edition.

**L** `Inc6`: the patient has experienced disease progression on at least two prior systemic chemotherapy regimens for metastatic colorectal cancer.

**L** `Inc7`: the patient has previously received systemic cytotoxic chemotherapy including fluoropyrimidines, irinotecan, and oxaliplatin.

**L** `Inc8`: the patient may have received prior anti angiogenic therapy such as bevacizumab and/or anti epidermal growth factor receptor therapy such as cetuximab.

**L** `Inc9`: the patient has documented disease progression within 3 months of the last systemic therapy administration.

**L** `Inc10`: the patient who was intolerant to prior systemic chemotherapy regimens is eligible if there is documented evidence of clinically significant intolerance despite adequate supportive measures.

**L** `Inc11`: the patient who had disease recurrence within 6 months of completing adjuvant chemotherapy may have the adjuvant regimen considered as one chemotherapy regimen for metastatic disease.

**L** `Inc12`: the patient has signed the informed consent form.

**I** `Inc13`: the patient is, in the investigator's judgment, able to comply with the requirements and assessments of the study protocol.

**X** `Inc14`: the patient has an eastern cooperative oncology group performance status of 0 or 1.

**I** `Inc15`: the patient has adequate hematologic and end organ function as defined by laboratory results obtained within 14 days prior to first dose of study drug treatment.

**X** `Inc16`: min absolute neutrophil count (/mm3): 1500.0.

**X** `Inc17`: the patient has amylase and lipase levels less than or equal to 1.5 times the upper limit of normal.

**X** `Inc18`: the patient has serum bilirubin less than or equal to 1.5 times the upper limit of normal, or if the patient has known gilbert's disease, bilirubin less than or equal to 3.0 times the upper limit of normal.

**X** `Inc19`: the patient has ast, alt, and alkaline phosphatase (alp) less than or equal to 2.5 times the upper limit of normal, except for patients with documented liver metastases who may have ast and/or alt less than or equal to 5 times the upper limit of normal, and patients with documented liver or bone metastases who may have alp less than or equal to 5 times the upper limit of normal.

**I** `Inc20`: the patient has inr and ptt less than or equal to 1.5 times the upper limit of normal, or if on therapeutic doses of anti coagulants, has been on a stable dose for 28 days with stable inr and ptt values.

**L** `Inc21`: the patient is a woman of childbearing potential who agrees to use an effective form of contraception with a failure rate of less than 1% per year during the treatment period, within 5 months after the last dose of atezolizumab, and within 3 months after the last dose of cobimetinib and regorafenib.

**L** `Inc22`: the patient is a woman of childbearing potential defined as a sexually mature woman without prior oophorectomy or hysterectomy who has had menses within the last 12 months.

**L** `Inc23`: the patient is a woman not considered to be of childbearing potential if she has been amenorrheic for more than 12 months and has a follicle stimulating hormone level of at least 40 iu/l.

**L** `Inc24`: the patient is a man who agrees not to donate sperm or have intercourse with a female partner without using appropriate barrier contraception during the treatment period and for 3 months after the last dose of either cobimetinib or regorafenib.

**L** `Inc25`: the patient has available and adequate baseline tumor tissue sample, either archival or newly obtained biopsy.

**X** `Exc0`: hiv infection: not present.

**X** `Exc1`: the patient must be msi-stable if the approximate 5% cap for msi-high patients has been reached.

**X** `Exc2`: the patient must be extended ras-mutant if the 50% cap for wild-type ras has been reached.

**L** `Exc3`: the patient has not had major surgery or radiotherapy within 21 days prior to cycle 1 day 1 and does not anticipate needing such procedures while receiving study treatment.

**I** `Exc4`: the patient has not received any anti-cancer agent within 14 days prior to cycle 1 day 1.

**X** `Exc5`: tumor related pain: not present.

**X** `Exc6`: the patient requiring narcotic pain medication must be on a stable regimen at study entry.

**L** `Exc7`: the patient with symptomatic lesions amenable to palliative radiotherapy should have these treated prior to start of study treatment.

**L** `Exc8`: the patient with asymptomatic metastatic lesions whose further growth would likely cause functional deficits or intractable pain should be considered for loco-regional therapy prior to the start of study treatment.

**L** `Exc9`: the patient does not have uncontrolled pleural effusion, pericardial effusion, or ascites requiring repeated drainage more than once every 28 days.

**I** `Exc10`: the patient may have indwelling drainage catheters such as pleurx.

**L** `Exc11`: active cns metastases: not present.

**L** `Exc12`: the patient with treated and asymptomatic cns metastases is eligible if they have evaluable or measurable disease outside the cns.

**L** `Exc13`: the patient with treated and asymptomatic cns metastases is eligible if they have no metastases to midbrain, pons, medulla, or within 10 mm of the optic nerves and chiasm.

**L** `Exc14`: the patient with treated and asymptomatic cns metastases is eligible if they have no history or evidence of intracranial hemorrhage or spinal cord hemorrhage.

**L** `Exc15`: the patient with treated and asymptomatic cns metastases is eligible if they have no evidence of clinically significant vasogenic edema.

**L** `Exc16`: the patient with treated and asymptomatic cns metastases is eligible if they have not been on corticosteroids for at least 2 weeks; anti-convulsants at a stable dose are allowed.

**L** `Exc17`: the patient with treated and asymptomatic cns metastases is eligible if they have no evidence of clinical and radiographic disease progression in the cns for at least 3 weeks after radiotherapy or surgery.

**L** `Exc18`: the patient has not received any cancer immunotherapy including cd137 agonists, anti-programmed death-1, anti-pd-l1, or anti-ctla4.

**L** `Exc19`: the patient has not received any mek or erk inhibitor.

**L** `Exc20`: the patient has not received regorafenib.

**X** `Exc21`: the patient does not have an active malignancy other than colorectal cancer or a prior malignancy within the past 3 years.

**I** `Exc22`: the patient with completely resected cutaneous melanoma (early stage), basal cell carcinoma, cutaneous squamous cell carcinoma, cervical carcinoma in-situ, breast carcinoma in-situ, and localized prostate cancer is eligible.

**L** `Exc23`: the patient does not have unstable angina, new onset angina within the last 3 months, myocardial infarction within the last 6 months, or current congestive heart failure new york heart association class ii or higher.

**L** `Exc24`: the patient does not have a left ventricular ejection fraction below the institutional lower limit of normal or below 50%, whichever is lower.

**L** `Exc25`: the patient does not have poorly controlled hypertension, defined as a blood pressure consistently above 150/90 mmhg despite optimal medical management.

**L** `Exc26`: active tuberculosis infection: not present.

**L** `Exc27`: the patient has not had severe infections within 2 weeks prior to cycle 1 day 1.

**L** `Exc28`: the patient does not have signs or symptoms of significant infection within 2 weeks prior to cycle 1 day 1.

**I** `Exc29`: the patient has not received oral or iv antibiotics within 2 weeks prior to cycle 1 day 1, except for prophylactic antibiotics.

**I** `Exc30`: active viral hepatitis b infection: not present.

**X** `Exc31`: active viral hepatitis c infection: not present.

**X** `Exc32`: the patient with hepatitis b virus infection is eligible if tests for hepatitis b surface antigen and hbv dna are negative.

**I** `Exc33`: the patient with hepatitis c virus infection is eligible if polymerase chain reaction test for hcv rna is negative.

**L** `Exc34`: the patient does not have a history of or evidence of retinal pathology on ophthalmologic examination that is considered a risk factor for central serous retinopathy, retinal vein occlusion, or neovascular macular degeneration.

**L** `Exc35`: the patient does not have uncontrolled glaucoma with intraocular pressure greater than or equal to 21 mmhg.

**X** `Exc36`: the patient does not have uncontrolled hypercholesterolemia greater than 300 mg/dl or 7.75 mmol/l.

**X** `Exc37`: the patient does not have uncontrolled hypertriglyceridemia greater than 300 mg/dl or 3.42 mmol/l.

**X** `Exc38`: the patient does not have fasting hyperglycemia greater than 160 mg/dl or 8.9 mmol/l.

**L** `Exc39`: the patient does not have a history of autoimmune disease except for autoimmune hypothyroidism on a stable dose of thyroid replacement hormone or controlled type 1 diabetes mellitus on a stable dose of insulin regimen.

**X** `Exc40`: the patient with eczema, psoriasis, lichen simplex chronicus, or vitiligo with dermatologic manifestations only is permitted if psoriasis patients have a baseline ophthalmologic exam to rule out ocular manifestations.

**I** `Exc41`: the patient with eczema, psoriasis, lichen simplex chronicus, or vitiligo is permitted if rash covers less than 10% of body surface area.

**X** `Exc42`: the patient with eczema, psoriasis, lichen simplex chronicus, or vitiligo is permitted if disease is well controlled at baseline and only requiring low-potency topical steroids.

**X** `Exc43`: the patient with eczema, psoriasis, lichen simplex chronicus, or vitiligo is permitted if there have been no acute exacerbations of the underlying condition within the last 12 months.

**L** `Exc44`: the patient does not have a history of idiopathic pulmonary fibrosis, organizing pneumonia, bronchiolitis obliterans, drug-induced pneumonitis, or idiopathic pneumonitis.

**X** `Exc45`: the patient with radiation pneumonitis within the radiation field is eligible.

**L** `Exc46`: the patient does not have a history of organ transplantation including allogeneic bone marrow transplantation.

**L** `Exc47`: the patient has not had any hemorrhage or bleeding event ctcae grade 3 or higher within 28 days of cycle 1 day 1.

**L** `Exc48`: the patient does not have a history of stroke, reversible ischemic neurological defect, or transient ischemic attack within 6 months prior to day 1.

**L** `Exc49`: the patient does not have proteinuria greater than 3.5 g/24 hours.

**X** `Exc50`: the patient does not have serum albumin less than 2.5 g/dl.

**L** `Exc51`: the patient does not consume foods, supplements, or drugs that are potent cyp3a4 enzyme inducers or inhibitors at least 7 days prior to cycle 1 day 1 and during study treatment.

**L** `Exc52`: the patient does not have inability to swallow medications.

**L** `Exc53`: the patient does not have a malabsorption condition that would alter the absorption of orally administered medications.

**L** `Exc54`: the patient is not pregnant, lactating, breastfeeding, or intending to become pregnant during the study.

**L** `Exc55`: the patient does not have a history of severe hypersensitivity reactions to components of cobimetinib, regorafenib, or atezolizumab formulations.

**L** `Exc56`: the patient has not received a live, attenuated vaccine within 4 weeks before randomization and does not anticipate requiring a live attenuated vaccine during the study.

**X** `Exc57`: the patient has not received any anti-cancer therapy, including chemotherapy or hormonal therapy, within 2 weeks prior to initiation of study treatment.

**L** `Exc58`: the patient has not received treatment with systemic immunostimulatory agents, including but not limited to interferons and il-2, within 4 weeks or 5 half-lives of the drug, whichever is shorter, prior to cycle 1 day 1.

**L** `Exc59`: the patient has not received treatment with systemic immunosuppressive medications, including but not limited to prednisone, cyclophosphamide, azathioprine, methotrexate, thalidomide, and anti-tumor necrosis factor agents, within 2 weeks prior to cycle 1 day 1.

**ECHO-301/KEYNOTE-252 (NCT02752074)**
*60 rules: 42 locked, 8 included, 10 excluded*

**L** `Inc0`: min age (years): 18.0.

**X** `Inc1`: gender: both.

**I** `Inc2`: min absolute neutrophil count (10^9/l): 1.5.

**I** `Inc3`: min platelet count (10^9/l): 100.0.

**I** `Inc4`: min hemoglobin level (g/dl): 9.0.

**X** `Inc5`: the patient has an eastern cooperative oncology group (ecog) performance status of 0 to 1.

**L** `Inc6`: the patient has at least one measurable lesion by ct or mri per recist 1.1 criteria as determined by the local site investigator or radiology assessment.

**L** `Inc7`: the patient has histologically or cytologically confirmed melanoma.

**L** `Inc8`: the patient has unresectable stage iii or stage iv melanoma as per american joint committee on cancer (ajcc) staging system not amenable to local therapy.

**L** `Inc9`: the patient has not received prior treatment for advanced or metastatic disease, except that patients with braf v600 mutant melanoma may have received standard of care targeted therapy (e.g. braf/mek inhibitor, alone or in combination).

**L** `Inc10`: the patient may have received prior adjuvant or neoadjuvant melanoma therapy if it was completed at least 4 weeks before randomization and all related adverse events have either returned to baseline or stabilized (resolution of toxic effect(s) of the most recent prior therapy to grade 1 or less, except alopecia).

**L** `Inc11`: the patient may have received prior adjuvant therapy containing immunotherapy such as interferon or anti-ctla-4 therapy only if relapse did not occur during treatment or within 6 months of treatment discontinuation.

**L** `Inc12`: the patient has not received prior anti-pd-1, anti-pd-l1, or ido1 inhibitors.

**L** `Inc13`: the patient has documentation of v600-activating braf mutation status or consents to braf v600 mutation testing during the screening period.

**X** `Inc14`: the patient has laboratory parameters within protocol-defined range, with screening laboratory tests performed within 7 days before treatment initiation.

**X** `Inc15`: the patient has a serum creatinine less than or equal to 1.5 × institutional upper limit of normal (uln) or measured or calculated creatinine clearance (or glomerular filtration rate) greater than or equal to 50 ml/min for patients with creatinine levels greater than 1.5 × institutional uln.

**X** `Inc16`: the patient has aspartate aminotransferase (ast), alanine aminotransferase (alt), and bilirubin less than 2.5 × uln.

**X** `Inc17`: the patient has conjugated bilirubin less than 2.0 × uln (only if total bilirubin exceeds uln).

**X** `Inc18`: the patient has international normalized ratio (inr) or prothrombin time (pt) less than or equal to 1.5 × uln unless receiving anticoagulant therapy, as long as pt or inr is within therapeutic range of intended use of anticoagulants.

**I** `Inc19`: the patient has activated partial thromboplastin time (aptt) less than or equal to 1.5 × uln unless receiving anticoagulant therapy, as long as aptt is within therapeutic range of intended use of anticoagulants.

**L** `Inc20`: the patient does not have cutaneous lesions and other superficial lesions considered as measurable lesions for the purposes of this protocol, but these may be considered as non-target lesions.

**L** `Inc21`: if the patient has only one measurable lesion per recist 1.1, the biopsy specimen should be obtained from the non-target lesion or archival tissue.

**L** `Inc22`: if the patient has only one measurable lesion per recist 1.1, this lesion should not have been in the field of prior irradiation unless there is documented progression of the lesion(s).

**L** `Inc23`: the patient provides a baseline tumor biopsy during screening for pd-l1 expression testing at a central pathology laboratory.

**L** `Inc24`: the patient is eligible to participate regardless of the level of pd-l1 expression, but will be stratified by pd-l1 expression level.

**L** `Inc25`: the patient who does not submit a sample adequate for pd-l1 determination will not be randomized.

**L** `Inc26`: the biopsy may not be obtained from a lone target lesion.

**L** `Inc27`: newly-obtained tissue is preferred for biopsy, with no intervening treatment (local or systemic) involving the site of tissue biopsy once tissue biopsy is obtained at time of study enrollment.

**L** `Inc28`: the only exception to newly-obtained tissue is a sample collected prior to braf +/- mek targeted treatment, where the patient progressed on this targeted treatment, and fresh tissue or archival tissue with no intervening local or systemic therapy is not possible to provide.

**I** `Inc29`: the patient has resolution of toxic effect(s) of the most recent prior therapy to grade 1 or less (except alopecia).

**L** `Inc30`: if the patient received major surgery or radiation therapy of greater than 30 gy, they must have recovered from the toxicity and/or complications from the intervention.

**L** `Inc31`: if the patient is female of childbearing potential, she must have a negative urine or serum pregnancy test within 72 hours prior to receiving the first dose of study medication.

**L** `Inc32`: if the patient is female of childbearing potential, she must be willing to use an adequate method of contraception for the course of the study through 120 days after the last dose of study medication; abstinence is acceptable if this is the usual lifestyle and preferred contraception.

**L** `Inc33`: if the patient is male of childbearing potential, he must agree to use an adequate method of contraception and not to donate sperm starting with the first dose of study therapy through 120 days after the last dose of study therapy; abstinence is acceptable if this is the usual lifestyle and preferred contraception.

**L** `Exc0`: immunodeficiency: present.

**L** `Exc1`: ocular melanoma: present.

**L** `Exc2`: the patient has an active infection requiring systemic therapy.

**X** `Exc3`: human immunodeficiency virus: present.

**L** `Exc4`: the patient has a history or current evidence of any condition, therapy, or laboratory abnormality that might confound the results of the study, interfere with participation for the full duration of the study, or is not in the best interest of the patient to participate, in the opinion of the treating investigator.

**L** `Exc5`: the patient has received prior systemic treatment for unresectable or metastatic melanoma, except braf directed therapy as specified in the inclusion criteria.

**L** `Exc6`: the patient has received prior therapy with an anti-pd-1, anti-pd-l1, anti-pd-l2, anti-cd137, or ido1 inhibitor, or any other antibody or drug specifically targeting checkpoint pathways other than anti-ctla-4, which is permitted in the adjuvant setting.

**I** `Exc7`: the patient has received prior adjuvant therapy, monoclonal antibody, chemotherapy, or an investigational agent or device within 4 weeks or 5 half-lives (whichever is longer) before administration of study drug, or has not recovered (to grade 1 or at baseline) from adverse events due to previously administered agents, except for denosumab and subjects with grade 2 or less neuropathy.

**L** `Exc8`: the patient is receiving chronic systemic steroid therapy in dosing exceeding 10 mg daily of prednisone equivalent or any other form of immunosuppressive therapy within 7 days before the first dose of study treatment.

**X** `Exc9`: the patient has a known additional malignancy that is progressing or requires active treatment, except for early stage cancers (carcinoma in situ or stage 1) treated with curative intent, basal cell carcinoma of the skin, squamous cell carcinoma of the skin, in situ cervical cancer, or in situ breast cancer that has undergone potentially curative therapy.

**L** `Exc10`: the patient has known active central nervous system (cns) metastases and/or carcinomatous meningitis, unless previously treated brain metastases are stable for at least 4 weeks before the first dose of study treatment, with no evidence of new or enlarging brain metastases and no requirement for steroids for at least 14 days before study treatment.

**L** `Exc11`: the patient has a known hypersensitivity to active substances or any of their excipients, including previous clinically significant hypersensitivity reaction to treatment with another monoclonal antibody.

**L** `Exc12`: the patient has an active autoimmune disease that has required systemic treatment in the past 2 years, except for replacement therapy such as thyroxine, insulin, or physiologic corticosteroid replacement therapy for adrenal or pituitary insufficiency.

**X** `Exc13`: the patient has a known history of or is positive for hepatitis b (hbsag reactive) or hepatitis c (hcv rna detected).

**L** `Exc14`: the patient has a history of non-infectious pneumonitis that required steroids or current pneumonitis.

**L** `Exc15`: the patient has received prior radiotherapy within 2 weeks of therapy, unless a 1-week washout is permitted for palliative radiation (2 weeks or less of radiotherapy) to non-cns disease, and the patient has recovered from all radiation-related toxicities, does not require corticosteroids, and has not had radiation pneumonitis.

**L** `Exc16`: the patient is pregnant, breastfeeding, or expecting to conceive or father children within the projected duration of the study, starting with the screening visit through 120 days after the last dose of study treatment.

**L** `Exc17`: the patient has received a live vaccine within 30 days before the first dose of study treatment.

**L** `Exc18`: the patient has received monoamine oxidase inhibitors within 21 days prior to starting study treatment.

**L** `Exc19`: the patient has any history of serotonin syndrome after receiving serotonergic drugs.

**L** `Exc20`: the patient has a gastrointestinal condition that may affect drug absorption.

**L** `Exc21`: the patient has a history or presence of an abnormal electrocardiogram (ecg) that, in the investigator's opinion, is clinically meaningful.

**L** `Exc22`: max qtc interval (milliseconds): 480.0.

**L** `Exc23`: the patient has clinically significant cardiac disease, including unstable angina, acute myocardial infarction within 6 months from day 1 of study drug administration, new york heart association class iii or iv congestive heart failure, or arrhythmia requiring therapy, except for medically controlled arrhythmia.

**I** `Exc24`: the patient has known psychiatric or substance abuse disorders that would interfere with cooperation with the requirements of the study.

**I** `Exc25`: the patient is currently participating and receiving study therapy or has participated in a study of an investigational agent and received study therapy or used an investigational device within 4 weeks of the first dose of treatment.

##### CheckMate 915 (NCT03068455)

*38 rules: 31 locked, 4 included, 3 excluded*

**L** `Inc0`: the patient has stage iii melanoma (stage iiib, iiic, or iiid) with clinical or radiographic evidence of regional metastases, either in the regional lymph nodes or as locoregional metastases manifesting as satellite or in transit metastases, or microsatellites discovered at the time of microscopic evaluation of the primary tumor diagnostic biopsy.

**L** `Inc1`: the patient has pathological evidence of regional metastases, regional lymph node and/or microsatellite/satellite/in transit metastases, and no distant metastasis.

**L** `Inc2`: the patient with stage iiib, iiic, or iiid melanoma has a pathology report reviewed, signed, and dated by the investigator.

**L** `Inc3`: the patient with stage iv melanoma has a pathology report confirming negative margins that is reviewed, dated, and signed by the investigator prior to randomization.

**L** `Inc4`: the patient with cns lesion(s) has documentation indicating complete resection of cns lesion(s) as confirmation of negative margins.

**L** `Inc5`: the patient has had complete resection of stage iii disease documented on surgical and pathology reports or complete resection of stage iv disease with margins negative for disease documented on the pathology report.

**L** `Inc6`: the patient has had complete resection performed within 12 weeks prior to randomization.

**L** `Inc7`: the patient has disease free status documented by a complete physical examination and imaging studies within 4 weeks prior to randomization.

**L** `Inc8`: the patient has imaging studies including ct or mri scans of the chest, abdomen, pelvis, all known sites of resected disease, and brain mri or ct (if mri is contraindicated or there is no known history of resected brain lesions).

**L** `Inc9`: min lymph node short axis (mm): 15.0.

**L** `Inc10`: max lymph node short axis (mm): 15.0.

**L** `Inc11`: the patient with equivocal lymph nodes and for whom biopsy is too high risk or not feasible must have two sequential ct or mri scans showing no progressive and measurable disease or pet/ct demonstrating no fdg uptake, with the second scan at least 4 weeks after the initial scan.

**L** `Inc12`: the patient has a complete set of baseline images available before randomization.

**I** `Inc13`: min ecog performance status score: 0.0.

**I** `Inc14`: max ecog performance status score: 1.0.

**L** `Inc15`: the patient provides tumor tissue from the resected site of disease for biomarker analyses, preferably collected within 12 weeks of assessment time.

**L** `Inc16`: the patient has quantifiable pd l1 expression ($< 1\%$, $1\%$-$< 5\%$, or $\geq 5\%$ tumor cell membrane staining) or is classified as pd l1 indeterminate.

**L** `Inc17`: the patient must provide additional archived tumor tissue (block and/or slides) for biomarker analysis if insufficient tumor tissue content is provided.

**L** `Inc18`: the patient has not received anti cancer therapy for melanoma except for surgery for the melanoma lesion(s), adjuvant radiation therapy after neurosurgical resection for cns lesions, or prior adjuvant interferon if completed $\geq$ 6 months prior to randomization.

**L** `Inc19`: the patient with prior treated cns metastases must have no mri evidence of recurrence for at least 4 weeks after treatment.

**L** `Inc20`: min prednisone or equivalent dose (mg/day): 10.0.

**L** `Inc21`: min duration off immunosuppressive steroids (days): 14.0.

**L** `Inc22`: the patient must have returned to neurologic baseline postoperatively.

**L** `Inc23`: min period of stability after neurologic interventions (weeks): 4.0.

**L** `Inc24`: the patient may have received adjuvant radiation after resection of cns metastases in addition to neurosurgery.

**X** `Inc25`: min duration after prior surgery requiring anesthesia (weeks): 4.0.

**X** `Inc26`: min duration after surgery requiring local or epidural anesthesia (hours): 72.0.

**L** `Exc0`: the patient has an active, known, or suspected autoimmune disease, except for type i diabetes mellitus, hypothyroidism only requiring hormone replacement, skin disorders such as vitiligo, psoriasis, or alopecia not requiring systemic treatment, or conditions not expected to recur in the absence of an external trigger.

**L** `Exc1`: history of ocular melanoma: present.

**L** `Exc2`: history of uveal melanoma: present.

**I** `Exc3`: max weight (kg): 40.0.

**X** `Exc4`: the patient has a prior malignancy that has been active within the previous 3 years, except for locally curable cancers that have been apparently cured, such as basal or squamous cell skin cancer, superficial bladder cancer, or carcinoma in situ of the prostate, cervix, or breast.

**L** `Exc5`: the patient has a condition requiring systemic treatment with corticosteroids at a dose greater than 10 mg daily prednisone or equivalent, or other immunosuppressive medications within 14 days of study drug administration, except for inhaled or topical steroids and adrenal replacement steroid doses greater than 10 mg daily prednisone or equivalent in the absence of active autoimmune disease.

**L** `Exc6`: the patient is pregnant or nursing.

**L** `Exc7`: the patient has received prior therapy for melanoma except for surgery for the melanoma lesion(s), adjuvant radiation therapy after neurosurgical resection for central nervous system lesions, or prior adjuvant interferon completed at least 6 months prior to randomization.

**L** `Exc8`: the patient has received prior therapy with interferon, anti-pd-1, anti-pd-l1, anti-pdl2, anti-cd137, or anti-ctla-4 antibody (including ipilimumab or any other antibody or drug specifically targeting t cell co-stimulation or checkpoint pathways).

**L** `Exc9`: the patient has received treatment directed against the resected melanoma, such as chemotherapy, targeted agents, biotherapy, or limb perfusion, administered after the complete resection other than adjuvant radiation after neurosurgical resection.

**I** `Exc10`: the patient has received treatment with botanical preparations, such as herbal supplements or traditional chinese medicines, intended for general health support or to treat the disease under study within 2 weeks prior to randomization or treatment.

##### VIABLE (NCT02111577)

*52 rules: 34 locked, 7 included, 11 excluded*

**L** `Inc0`: gender: male.

**L** `Inc1`: min age (years): 18.0.

**X** `Inc2`: the patient has an eastern cooperative oncology group (ecog) performance status of 0 to 2.

**I** `Inc3`: min hemoglobin (g/dl): 10.0.

**L** `Inc4`: prostate adenocarcinoma: present.

**X** `Inc5`: min platelet count (/mm3): 100000.0.

**L** `Inc6`: confirmed pathological fracture related to the disease, confirmation of distant bone, soft tissue, or visceral metastases through imaging (ct, mri, or scintigraphy) with independent review facility confirmation, or a positive pathology report of a metastatic lesion.

**L** `Inc7`: psa increase of at least 25% and at least 2 ng/ml above the minimum psa during adt or above pre treatment level, confirmed by a second value at least 1 week later; progression of measurable lymph nodes (short axis at least 15 mm) or visceral lesion measurable per recist v1.1 criteria with independent review facility confirmation; or two or more new lesions appearing on bone scan or imaging compared with a previous scan, confirmed by independent review facility.

**L** `Inc8`: the patient maintains a castrate condition, with serum testosterone levels of 1.7 nmol/l (50 ng/dl) or less, achieved by ongoing hormone therapy (gnrh/lhrh agonists or antagonists) if surgical orchiectomy has not been performed, and the castration period has lasted at least 4 months before screening.

**I** `Inc9`: min white blood cell count (/mm3): 4000.0.

**X** `Inc10`: min neutrophil count (/mm3): 1500.0.

**X** `Inc11`: the patient has total bilirubin within normal limits, with benign hereditary hyperbilirubinaemias such as gilbert's syndrome permitted.

**X** `Inc12`: the patient has serum alanine aminotransferase, aspartate aminotransferase, and creatinine levels less than 1.5 times the upper limit of normal.

**I** `Inc13`: the patient has a life expectancy of at least 6 months based on the investigator's judgment.

**X** `Inc14`: the patient is at least 4 weeks post surgery or radiotherapy before randomization.

**I** `Inc15`: the patient is at least 28 days beyond initiation of bisphosphonate or denosumab therapy before randomization.

**L** `Inc16`: the patient has recovered from primary local surgical treatment, radiotherapy, or orchiectomy before randomization.

**L** `Inc17`: the patient has signed informed consent and is able to comprehend its contents.

**L** `Exc0`: max left ventricular ejection fraction (%): 40.0.

**L** `Exc1`: the patient has received prior chemotherapy for prostate cancer.

**L** `Exc2`: the patient has confirmed brain and/or leptomeningeal metastases.

**L** `Exc3`: the patient has other visceral metastases.

**L** `Exc4`: the patient has current symptomatic spinal cord compression requiring surgery or radiation therapy.

**L** `Exc5`: the patient is not indicated for chemotherapy treatment with first line standard of care chemotherapy (docetaxel and prednisone).

**X** `Exc6`: hiv: present.

**X** `Exc7`: htlv: present.

**X** `Exc8`: active hepatitis b: present.

**X** `Exc9`: active hepatitis c: present.

**I** `Exc10`: active syphilis: present.

**L** `Exc11`: the patient has evidence of active bacterial, viral, or fungal infection requiring systemic treatment.

**L** `Exc12`: the patient has clinically significant cardiovascular disease including symptomatic congestive heart failure.

**L** `Exc13`: unstable angina pectoris: present.

**L** `Exc14`: the patient has serious cardiac arrhythmia requiring medication.

**L** `Exc15`: uncontrolled hypertension: present.

**L** `Exc16`: the patient has had myocardial infarction, ventricular arrhythmia, or stroke within 6 months before screening.

**L** `Exc17`: the patient has serious cardiac conduction system disorders without a pacemaker.

**L** `Exc18`: the patient has pleural or pericardial effusion of any ctcae grade.

**L** `Exc19`: the patient has peripheral neuropathy of ctcae grade 2 or higher.

**X** `Exc20`: the patient has a history of active malignant disease (except non-melanoma skin tumors) in the preceding five years.

**L** `Exc21`: the patient has active autoimmune disease requiring treatment.

**L** `Exc22`: the patient has a history of severe forms of primary immune deficiencies.

**L** `Exc23`: the patient has a history of anaphylaxis or other serious reaction following vaccination.

**L** `Exc24`: the patient has known hypersensitivity to any constituent of the dcvac/pca or placebo product.

**L** `Exc25`: the patient has uncontrolled co-morbidities, including psychiatric or social conditions, which in the investigator's opinion would prevent participation in the trial.

**L** `Exc26`: the patient is receiving systemic corticosteroids at doses greater than 40 mg hydrocortisone daily or equivalent for any reason other than treatment of prostate cancer within 6 months before randomization.

**L** `Exc27`: the patient is receiving ongoing systemic immunosuppressive therapy for any reason.

**L** `Exc28`: the patient is receiving anti-androgens, inhibitors of adrenal-produced androgens, or other hormonal tumor-focused treatment on the day of randomization (except for gnrh/lhrh agonists or antagonists).

**L** `Exc29`: the patient has received immunotherapy against prostate cancer within 6 months before randomization.

**I** `Exc30`: the patient has received treatment with radiopharmaceutical within 8 weeks before randomization.

**I** `Exc31`: the patient has participated in a clinical trial using experimental therapy within 4 weeks before randomization.

**L** `Exc32`: the patient has participated in a clinical trial using immunological experimental therapy (such as monoclonal antibodies, cytokines, or active cellular immunotherapies) within 6 months before randomization.

**L** `Exc33`: the patient refuses to sign the informed consent.
